# Algorithms for Prospectively Identifying Pregnancies and Their Outcomes in a US Insurance Claims Database

**DOI:** 10.64898/2026.11.27.26369146

**Authors:** Baijun Zhou, Chase D. Latour, Elizabeth Simmons, Oluwasolape Olawore, Megan R. Delgado, Jacob C. Kahrs, Lauren M Kucirka, Elizabeth A. Suarez, Sharon Peacock Hinton, Ellen C. Caniglia, Mollie E. Wood

**Affiliations:** Department of Epidemiology, University of North Carolina at Chapel Hill, Chapel Hill, NC, USA; Department of Biostatistics, Epidemiology, and Informatics, University of Pennsylvania, Philadelphia, PA, USA; Cecil G. Sheps Center for Health Services Research, University of North Carolina at Chapel Hill, Chapel Hill, NC, USA; Department of Obstetrics & Gynecology, University of North Carolina School of Medicine, Chapel Hill, NC, USA; School of Data Science and Society, University of North Carolina at Chapel Hill, Chapel Hill, NC, USA; Department of Maternal and Child Health, University of North Carolina at Chapel Hill, Chapel Hill, NC, USA; Center for Pharmacoepidemiology and Treatment Science, Rutgers Institute for Health, Health Care Policy and Aging Research, New Brunswick, NJ, USA; Department of Biostatistics and Epidemiology, Rutgers School of Public Health, Piscataway, NJ, USA; Department of Obstetrics and Gynecology, University of Pennsylvania, Philadelphia, PA, USA

## Abstract

**Purpose:** To compare pregnancy cohorts identified by prospective versus retrospective claims-based algorithms, and characterize differences between pregnancies with observed outcomes versus those lost to follow-up (LTFU).

**Methods:** Using data from the Merative^TM^ Marketscan® Research Database between 2000-2024, pregnancies were identified (1) retrospectively, by first identifying a pregnancy outcome and then linking prenatal claims, thus excluding pregnancies without an observed outcome; and (2) prospectively, by linking pregnancy care claims to outcomes, with unlinked claims grouped and classified as pregnancies LTFU. Four prospective algorithms were developed (A1-A4), varying in how discordant information was handled (e.g., prioritizing of procedure versus diagnosis codes). A random sample of pregnancies LTFU was selected for manual claims review. We conducted descriptive analyses to characterize identified pregnancies.

**Results:** Pregnancies LTFU comprised approximately 25% of the pregnancy cohorts identified by A1-A4. Among those not LTFU, 77% were live births, 15% were spontaneous abortions, 4% were induced abortions, 1.5% were ectopic or molar pregnancies, 1.1-1.7% were unspecified abortions, and <1% were stillbirths. The retrospective algorithm showed similar distributions of pregnancy outcomes and had high agreement (89%) with A1-A4 in 1:1 matched pregnancies. Pregnancies LTFU had more comorbidities compared with pregnancies with observed outcomes (e.g., chronic hypertension: 4.2% vs 2.3%). Among pregnancies LTFU, those with ≥1 Z3A codes were younger with fewer comorbidities than those with 0 Z3A codes. LTFU before 20 weeks and disenrollment ≤30 days after LTFU were more common among pregnancies with 0 vs ≥1 Z3A codes (79% vs 36% and 60% vs 24%, respectively).

**Conclusions:** Prospective and retrospective algorithms demonstrated high agreement in identifying pregnancy in claims data. Pregnancies LTFU varied in amount of supporting data, suggesting a need for validation studies.

**Five Key Points:**

- Using novel algorithms that prospectively identify pregnancies in commercial insurance claims data, we found that approximately 25% of pregnancy episodes did not have observed outcomes.
- Pregnancy cohorts resulting from prospective algorithms that included pregnancies lost to follow-up had similar characteristics to established retrospective algorithms among pregnancies with observed outcomes.
- Pregnancies lost to follow-up had varying amounts of evidence supporting their classification as pregnancies. Those with stronger evidence tended to be in younger people and those who disenrolled soon after loss to follow-up, while those with weaker evidence had more comorbidities.
- Manual claim review found that pregnancies lost to follow-up with week-specific gestational age codes were more likely true pregnancies, compared to pregnancies with less supporting information.

**Plain Language Summary:** Most retrospective claims-based pregnancy identification algorithms exclude pregnancies without observed end-of-pregnancy outcomes (lost to follow-up [LTFU]), potentially introducing selection bias. However, it is unclear whether including pregnancies LTFU improves claims-based analyses of prenatal exposures because they may be at higher risk of measurement error, or may not be true pregnancies. In this study, we developed algorithms that prospectively identified pregnancies and included pregnancies LTFU, then characterized differences between pregnancies with observed outcomes versus LTFU as well as differences between LTFU pregnancies. Regarding observed pregnancy outcomes, our novel prospective algorithms had high agreement with a retrospective algorithm. A large portion of pregnancies LTFU (25%) were identified, which had higher prevalence of comorbidities than pregnancies with observed outcomes, suggesting potential systematic differences between these groups. Pregnancies LTFU with stronger evidence of being pregnancies (≥2 pregnancy claims or ≥1 week-specific gestational age code) tended to be younger and disenrolled quickly after LTFU, while pregnancies LTFU with weaker evidence were older with more comorbidities and less likely to disenroll after LTFU. The heterogeneity of the pregnancies LTFU suggested investigators should implement sensitivity analyses and balance the risk of selection bias and measurement error.

Ethics / IRB Statement: this study (26-0946) was reviewed by the University of North Carolina at Chapel Hill Institutional Review Board and was found to be exempt from further review.

## Introduction

Studies using administrative claims data for studying medication safety during pregnancy rely on algorithms to identify pregnancies via diagnosis and procedure codes.^1–13^ With few exceptions,^2,3,12^ algorithms ascertain pregnancies by first identifying an end-of-pregnancy outcome and then looking backwards to define the pregnancy episode,^4–13^ excluding pregnancies lost to follow-up (LTFU). Pregnancies may be LTFU for multiple reasons, including early spontaneous abortions not requiring clinical care, induced abortions not paid for by insurance,^14^ and disenrollment.^15–17^ LTFU may induce selection bias for some research questions.^18–20^

Prospectively identifying pregnancies using codes indicating ongoing pregnancy can capture pregnancies LTFU;^2,3^ however, these pregnancies may be identified with greater uncertainty: they are likely to have more measurement error in their gestational age estimates,^21–23^ some records may represent coding errors rather than true pregnancies, and including them may lead to measurement error in surrounding pregnancies with observed outcomes. These concerns have led to limited uptake of prospective pregnancy identification algorithms that include pregnancies LTFU.^24^

In this study, we compare four novel prospective algorithms that identify pregnancies LTFU to a retrospective approach to evaluate how including pregnancies LTFU impacts identification of pregnancies with observed outcomes. We then evaluate differences between pregnancies with observed outcomes versus LTFU and the validity of subgroups of pregnancies LTFU via manual claim review.

## Methods

### Data source

Data for this study came from the Merative™ MarketScan® Commercial Claims and Encounters Database (hereafter “MarketScan”), which contains adjudicated claims from enrollees in a convenience sample of employer-sponsored health plans in the United States. We included claims from inpatient admissions and services, outpatient services, and outpatient prescription fills among female enrollees aged 12-55 years between January 1, 2000 and December 31, 2024.

### Novel Prospective Algorithms

We developed four novel algorithms to prospectively identify pregnancies based on previous work (Table S1).^2,9,25–33^ Briefly, we selected International Classification of Disease, 9^th^ and 10^th^ edition, Clinical Modification (ICD-9-CM, ICD-10-CM) diagnosis and procedure codes, Current Procedure Terminology (CPT) codes, Healthcare Common Procedure Coding System (HCPCS) codes, and prescription fills indicating pregnancy based on published literature and manual code review and then classified codes as indicative of ongoing pregnancy, pregnancy outcomes, or gestational age based on reviewer agreement and discussion with clinical colleagues.

We grouped pregnancy outcome claims within 30 days of one another into a single outcome group. When discordant outcome codes were present (e.g., codes indicating both an induced and a spontaneous abortion), algorithms prioritized different sources of information to assign a final pregnancy outcome: A1 used a hierarchy of pregnancy outcome types; A2 prioritized procedure codes, followed by diagnosis codes then prescription fills; A3 and A4 prioritized delivery procedure codes, with A3 classifying unclear abortions as UAB and A4 classifying them as SAB (Table S1, Step 2; Figure 1).

**Figure 1.**
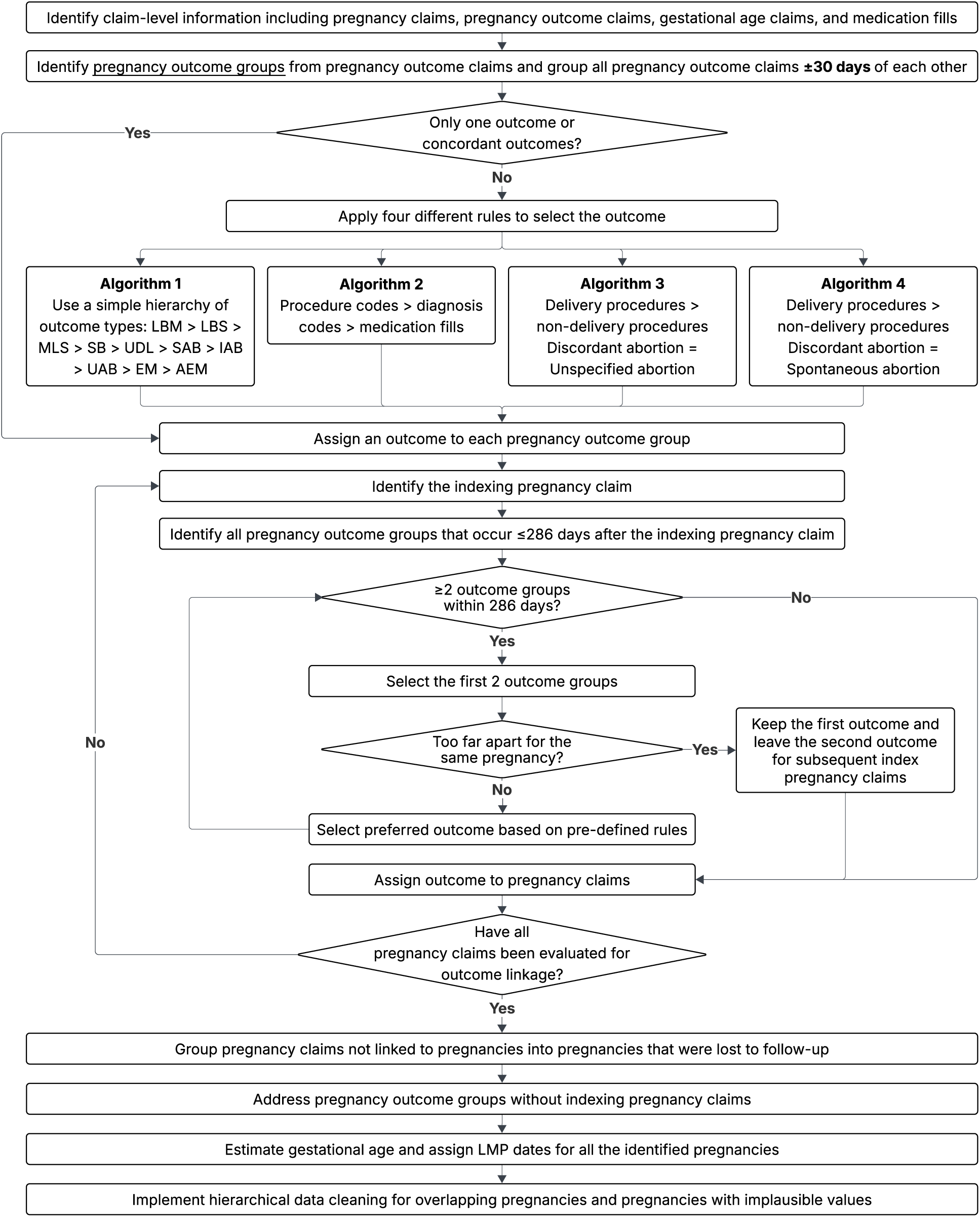
Flowchart of the algorithms for identifying pregnancy prospectively in Merative^TM^ Marketscan® Research Database between 2000-2024. LBM, live birth multiple; LBS, live birth singleton; MLS, mixed live and stillbirth; SB, stillbirth; UDL, uncategorized delivery; SAB, spontaneous abortion; IAB, induced abortion; UAB, uncategorized abortion; EM, ectopic or molar pregnancy; AEM, abortion, ectopic, or molar pregnancy. Discordant abortion refers to having both SAB and IAB in the same outcome group.

Claims indicating ongoing pregnancy were linked to outcomes within biologically plausible time periods, and pregnancy claims that could not be linked to outcomes were grouped together into pregnancies LTFU (Figure 1). For pregnancies with observed outcomes, end dates were assigned using a hierarchical approach that prioritized claims with procedure codes, separately for delivery outcomes and abortion outcomes (Table S1, Step 2g). For pregnancies LTFU, end dates were the last ongoing pregnancy claim. Gestational age at this date was estimated based on gestational age codes within 7 days. The date of last menstrual period (LMP) was assigned by subtracting the gestational age from a 7-day window around date of pregnancy outcome or LTFU. For pregnancies with observed outcomes and no gestational age codes, we assigned the LMP according to the outcome type. For pregnancies LTFU without gestational age codes in this window, we considered all codes between their first and last pregnancy claim and assigned an LMP based on a hierarchy (Table S1, Step 11). In the absence of any gestational age codes for pregnancies LTFU, we assumed that the pregnancy was 9 weeks’ gestation at their first pregnancy-related claim, the average age at prenatal care initiation in the United States.^34^ Pregnancies that overlapped or were too close for biologic plausibility were reconciled based on a hierarchy of evidence and outcome type (Table S1, Step 12). The final cohort comprised the following pregnancy types: live birth multiple (LBM), live birth singleton (LBS), stillbirth (SB), mixed live and stillbirth (MLS), uncategorized delivery (UDL), spontaneous abortion (SAB), induced abortion (IAB), uncategorized abortion (UAB), ectopic or molar pregnancy (EM), or LTFU. We grouped LBMs and LBSs as live births (LB) for this manuscript. All diagnosis and procedure codes and SAS code for implementing this algorithm are available on GitHub (https://anonymous.4open.science/r/Pregnancy-algorithm-prospective-D6FF).

### Retrospective Algorithm

We implemented a retrospective algorithm that closely mirrored MacDonald et al. 2019,^7^ with additional gestational age code supplementation based upon the FDA Sentinel pregnancy identification algorithm (Table S2).^35^ Key distinctions between this algorithm versus the prospective algorithms are: incorporation of infant records for outcome evaluation; estimation of gestational age based on codes from 7 days before through 30 days after the outcome date; and classification of UDLs as LBs (versus UDLs remaining separate in the prospective approach).

All diagnosis and procedure codes and SAS code to implement this algorithm are available on GitHub (https://anonymous.4open.science/r/pregnancy-algorithm-retrospective-0617).

### Final Pregnancy Cohorts

We included pregnancies with LMPs between July 1, 2000 and February 1, 2024 to ensure all pregnancies could receive ≥10 months of claims and 6 month of pre-LMP enrollment. We did not require continuous enrollment in primary analyses.

### Analyses

#### Comparing pregnancies across the 5 algorithms

To evaluate agreement between the prospective and retrospective algorithms, we temporarily grouped uncategorized deliveries with live births in the prospective algorithms to align with the retrospective algorithm, then described the pregnancy cohorts according to the distribution of outcomes, gestational age (weeks) at the outcome date, maternal age at the LMP or earliest month of enrollment during pregnancy, healthcare utilization and comorbidities (from LMP-180 days through LMP+63 days) (Table S3), overall and stratified by observed outcome versus LTFU. We then conducted pairwise comparisons of pregnancies identified in the prospective versus retrospective algorithm. First, we identified pregnancies from both algorithms that overlapped by at least one day. We calculated overall agreement as the proportion of one-to-one matched pairs with the same outcome and calculated the outcome-specific agreement using the retrospective algorithm as the reference. Pregnancies with an m-to-n match (e.g., 1 live birth in algorithm 1 overlapped with a live birth and spontaneous abortion in algorithm 2) were summarized by unique outcome combinations.

#### Evaluating pregnancies LTFU from prospective algorithms

To evaluate pregnancies LTFU from the four prospective algorithms, we considered two stratifications: (1) 1 versus ≥2 ongoing pregnancy claims and (2) 0 versus ≥1 week-specific gestational age code (e.g., Z3A.08-Z3A.42 for ICD-10-CM codes, 649.81-649.82 and 765.21-765.29 for ICD-9-CM codes) between 28 days after LMP and 7 days post LTFU. We first described the pregnancies within each stratum by distribution of gestational age and comorbidities, as in the overall cohorts, and additionally described the estimated gestational age at the first and last pregnancy claim, gaps in enrollment during pregnancy, number of distinct pregnancy claim dates, information used to estimate gestational age, and number of specific gestational age codes. Further, we estimated the cumulative incidence of disenrollment up to 286 days after LTFU using a Kaplan-Meier estimator, restricting to the first observed pregnancy.

We also conducted manual review of claims among subgroups of pregnancies LTFU. We obtained a stratified random sample of pregnancies LTFU from the following 3 strata: (1) only 1 ongoing pregnancy claim and no gestational age codes; (2) only 1 pregnancy claim and ≥1 gestational age code other than week-specific codes; and (3) only 1 pregnancy claim and ≥1 week-specific gestational age code; each stratum was further grouped by ICD era in the U.S. (ICD-9 era included pregnancies with LMPs before January 1, 2015; ICD-10 era included pregnancies with LMPs on or after January 1, 2016) for 6 total strata. We randomly selected 10 pregnancies from each stratum (60 total) and manually reviewed all inpatient and outpatient claims up to 6 months before the LMP and after LTFU. Each record was independently reviewed by two perinatal epidemiologists to determine if they likely represented true pregnancies; in the case of disagreement, a final determination was made by consensus or majority across reviewers (Methods S1).

#### Sensitivity analyses

To assess the impact of larger time windows on assigning pregnancy outcomes to groups of pregnancy outcome codes, we reconstructed the pregnancy cohorts using a 7-day (versus 30-day) window. To evaluate the impact of continuous enrollment on our findings, we repeated our descriptive analyses, restricted to pregnancies with continuous fee-for-service and prescription coverage for (1) ≥180 days pre-LMP through LMP and (2) ≥180 days pre-LMP through 307 days after LMP. We further stratified our primary analyses by ICD-9 and ICD-10 eras.

All analyses were performed using SAS 9.4 (Cary, NC).

## Results

### Prospectively identified pregnancy cohort

The number and characteristics of pregnancies identified by prospective algorithms A1-A4 were similar (Table 1). The number of pregnancies ranged from 12,063,400 (A1) to 12,067,326 (A3), with 18% occurring in people ≥36 years and 42% in people from the Southern US. 2.8% had chronic hypertension, 1.3% had pregestational diabetes, and 2.8% had depression (Table 1). Slightly over half of the cohort (52%) had continuous enrollment from 180 days before LMP through 30 days after end of pregnancy or LTFU (Table 1). Distributions of pregnancy outcomes and gestational ages were also similar, with 51-52% live births, 25% LTFU, 11-12% spontaneous abortions, and 3% induced abortions (Table 2). Most enrollees had only one or two pregnancies (Table S4).

**Table 1.**
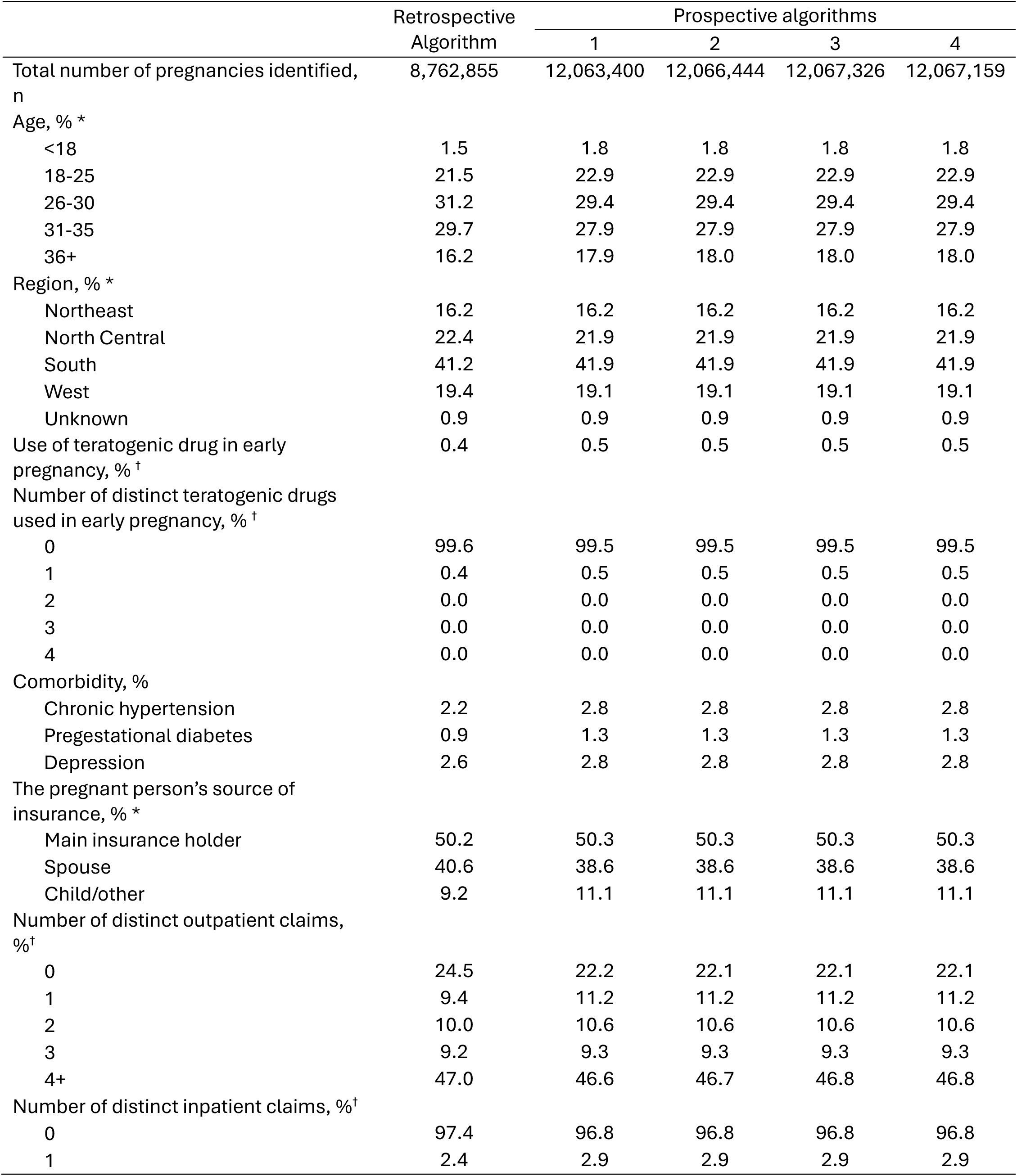
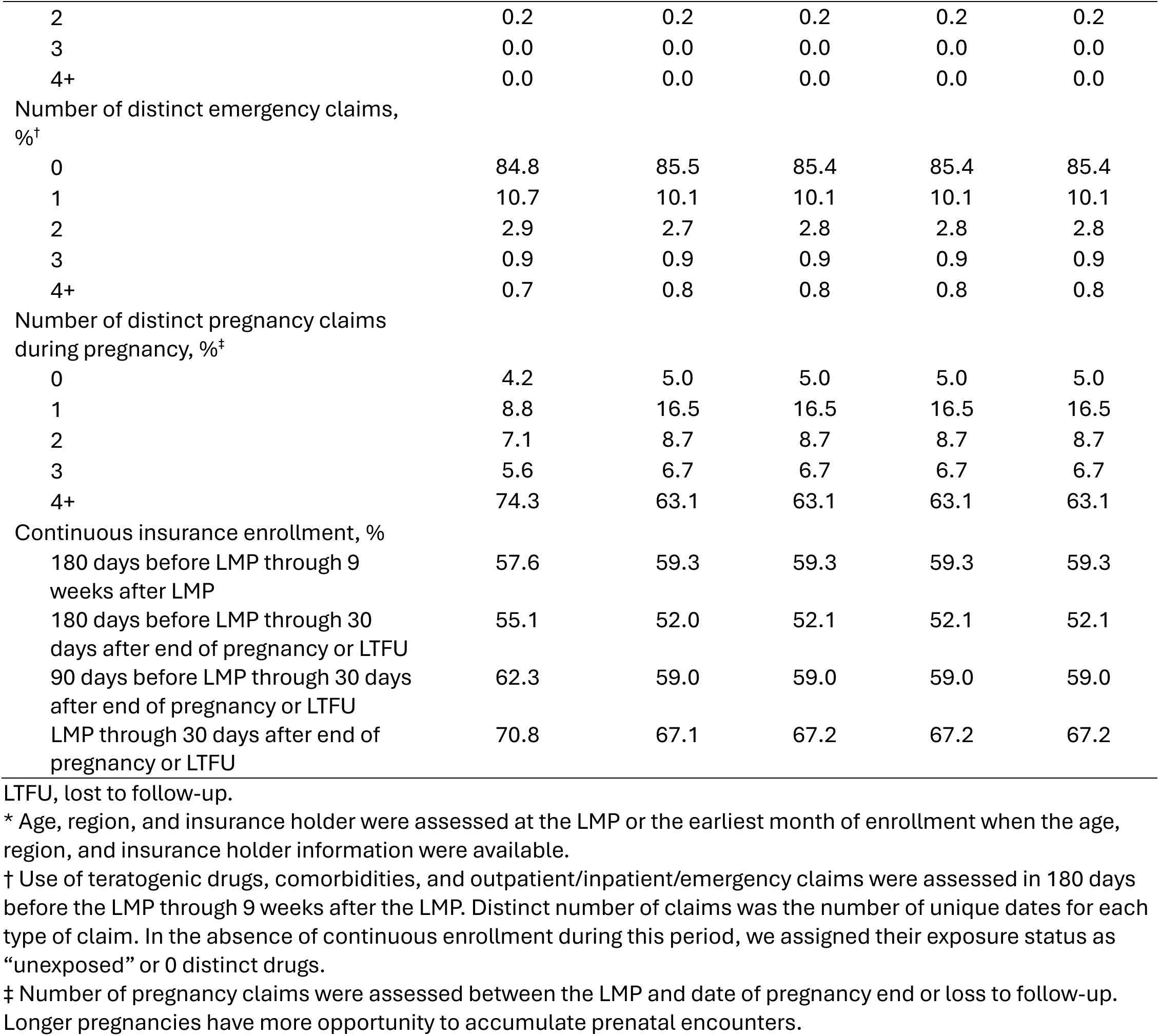
Characteristics of the pregnancy cohort identified by the retrospective and prospective pregnancy identification algorithms.

**Table 2.**
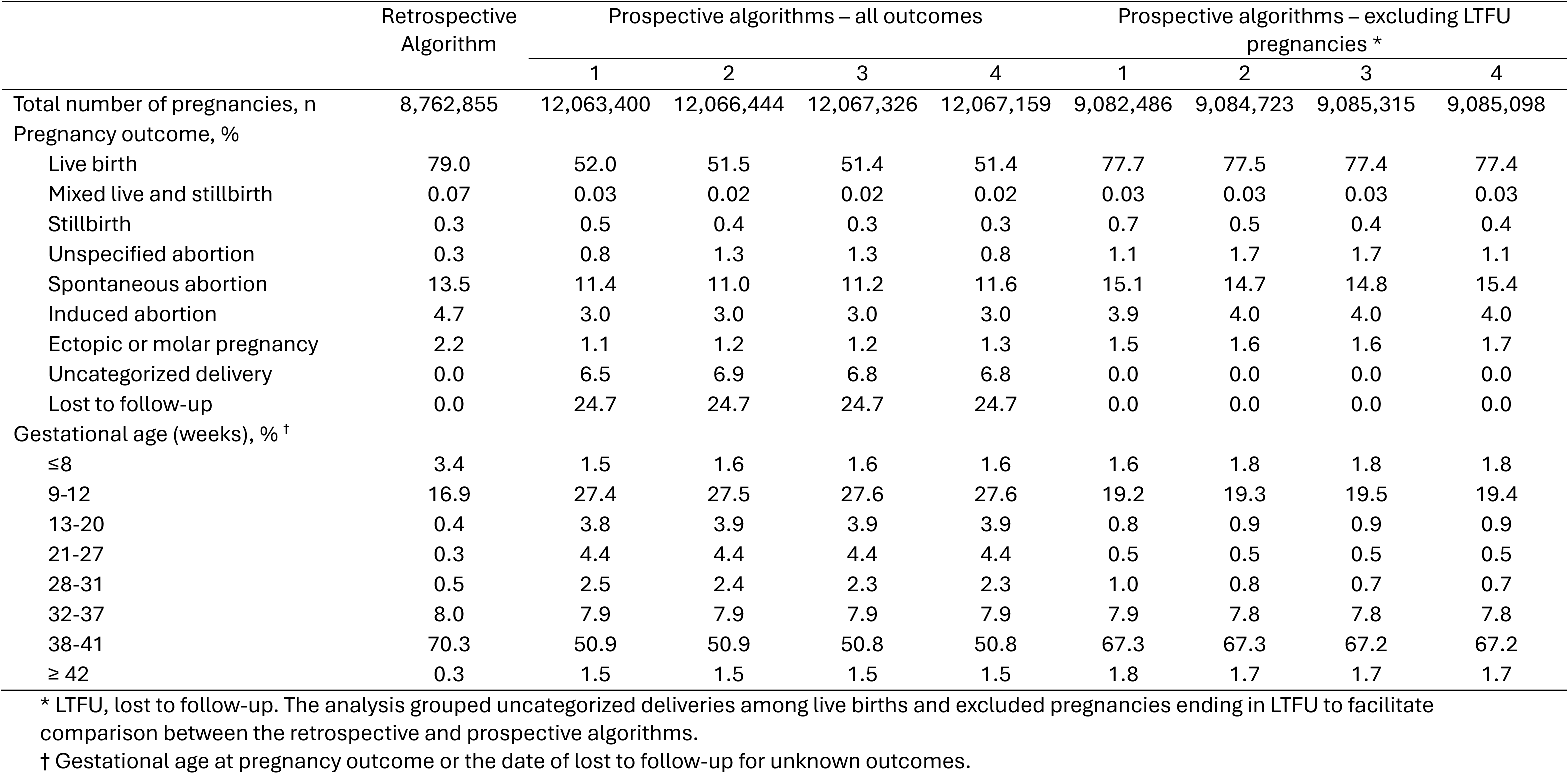
Distribution of pregnancy outcomes and gestational age at the pregnancy outcome or loss to follow-up across the retrospective and prospective pregnancy identification algorithms.

|  | Retrospective Algorithm | Prospective algorithms – all outcomes |  |  |  | Prospective algorithms – excluding LTFU pregnancies * |  |  |  |
|  |  | 1 | 2 | 3 | 4 | 1 | 2 | 3 | 4 |
|---|---|---|---|---|---|---|---|---|---|
| Total number of pregnancies, n | 8,762,855 | 12,063,400 | 12,066,444 | 12,067,326 | 12,067,159 | 9,082,486 | 9,084,723 | 9,085,315 | 9,085,098 |
| Pregnancy outcome, % |  |  |  |  |  |  |  |  |  |
| Live birth | 79.0 | 52.0 | 51.5 | 51.4 | 51.4 | 77.7 | 77.5 | 77.4 | 77.4 |
| Mixed live and stillbirth | 0.07 | 0.03 | 0.02 | 0.02 | 0.02 | 0.03 | 0.03 | 0.03 | 0.03 |
| Stillbirth | 0.3 | 0.5 | 0.4 | 0.3 | 0.3 | 0.7 | 0.5 | 0.4 | 0.4 |
| Unspecified abortion | 0.3 | 0.8 | 1.3 | 1.3 | 0.8 | 1.1 | 1.7 | 1.7 | 1.1 |
| Spontaneous abortion | 13.5 | 11.4 | 11.0 | 11.2 | 11.6 | 15.1 | 14.7 | 14.8 | 15.4 |
| Induced abortion | 4.7 | 3.0 | 3.0 | 3.0 | 3.0 | 3.9 | 4.0 | 4.0 | 4.0 |
| Ectopic or molar pregnancy | 2.2 | 1.1 | 1.2 | 1.2 | 1.3 | 1.5 | 1.6 | 1.6 | 1.7 |
| Uncategorized delivery | 0.0 | 6.5 | 6.9 | 6.8 | 6.8 | 0.0 | 0.0 | 0.0 | 0.0 |
| Lost to follow-up | 0.0 | 24.7 | 24.7 | 24.7 | 24.7 | 0.0 | 0.0 | 0.0 | 0.0 |
| Gestational age (weeks), % <sup>†</sup> |  |  |  |  |  |  |  |  |  |
| ≤8 | 3.4 | 1.5 | 1.6 | 1.6 | 1.6 | 1.6 | 1.8 | 1.8 | 1.8 |
| 9-12 | 16.9 | 27.4 | 27.5 | 27.6 | 27.6 | 19.2 | 19.3 | 19.5 | 19.4 |
| 13-20 | 0.4 | 3.8 | 3.9 | 3.9 | 3.9 | 0.8 | 0.9 | 0.9 | 0.9 |
| 21-27 | 0.3 | 4.4 | 4.4 | 4.4 | 4.4 | 0.5 | 0.5 | 0.5 | 0.5 |
| 28-31 | 0.5 | 2.5 | 2.4 | 2.3 | 2.3 | 1.0 | 0.8 | 0.7 | 0.7 |
| 32-37 | 8.0 | 7.9 | 7.9 | 7.9 | 7.9 | 7.9 | 7.8 | 7.8 | 7.8 |
| 38-41 | 70.3 | 50.9 | 50.9 | 50.8 | 50.8 | 67.3 | 67.3 | 67.2 | 67.2 |
| ≥ 42 | 0.3 | 1.5 | 1.5 | 1.5 | 1.5 | 1.8 | 1.7 | 1.7 | 1.7 |

\* LTFU, lost to follow-up. The analysis grouped uncategorized deliveries among live births and excluded pregnancies ending in LTFU to facilitate comparison between the retrospective and prospective algorithms.
† Gestational age at pregnancy outcome or the date of lost to follow-up for unknown outcomes.

### Comparison with retrospectively identified pregnancy cohort

Retrospectively identified pregnancies had similar distributions of demographic characteristics, comorbidities, and healthcare utilization compared to pregnancies with observed outcomes from prospective algorithms A1-A4 (Table 1, Table S5), as well as similar distributions of pregnancy outcomes (Table 2). Gestational age distributions were comparable, with the exception of differences in singleton stillbirth and mixed live and stillbirth (Table S6).

For outcome agreement, 72% of A1-A4 pregnancies were matched 1:1 to 99% of retrospective pregnancies, and 81% of unmatched pregnancies from A1-A4 were LTFU. 89% of matched pregnancies agreed on assigned outcome. Using the retrospective algorithm as reference, agreement was high for live births (90%) and spontaneous abortions (95%-98%), but lower for other outcomes, with greater variation across algorithms (e.g., 0.2%-23% for unspecified abortion) (Table 3). Outcomes with the lowest agreement were mixed live and stillbirths and unspecified abortions, which were generally classified as other delivery or abortion types, respectively. Uncategorized deliveries in the prospective algorithm accounted for a portion of the matches for live birth, stillbirth, and mixed live and still birth; 9%-10% of the live births identified by the retrospective algorithm were classified as uncategorized delivery by the prospective algorithm. Only 0.5% of all overlapping pregnancies were m:n matches, predominantly retrospective live births matched to a combination of live births and uncategorized deliveries in the prospective algorithm (Table S7).

**Table 3.**
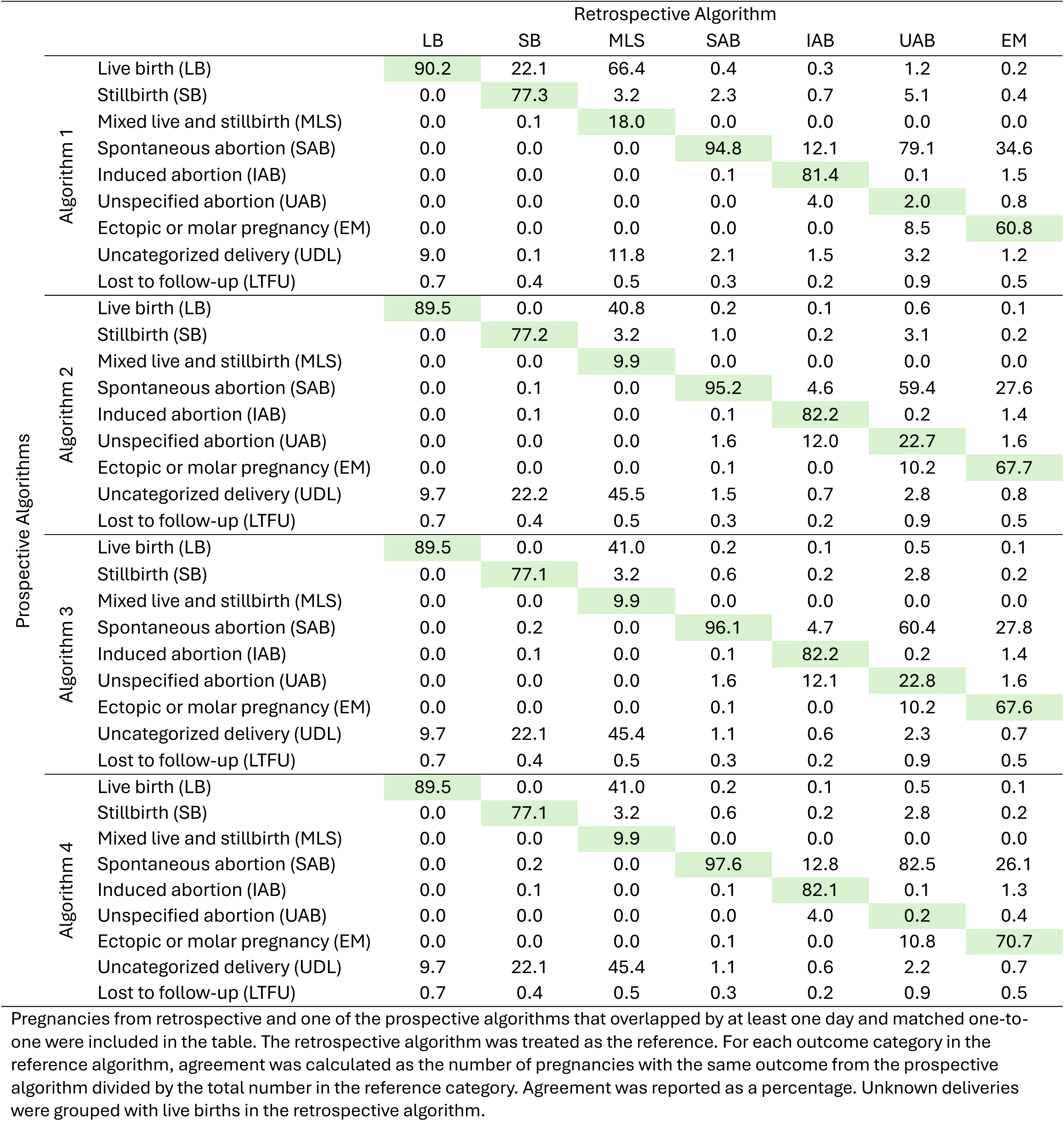
Agreement of pregnancy outcomes identified by overlapping pregnancies between the retrospective algorithm versus prospective algorithms 1 through 4.

|  |  |  | Retrospective Algorithm |  |  |  |  |  |  |
|  |  |  | LB | SB | MLS | SAB | IAB | UAB | EM |
|---|---|---|---|---|---|---|---|---|---|
| Prospective Algorithms | Algorithm 1 | Live birth (LB) | 90.2 | 22.1 | 66.4 | 0.4 | 0.3 | 1.2 | 0.2 |
|  |  | Stillbirth (SB) | 0.0 | 77.3 | 3.2 | 2.3 | 0.7 | 5.1 | 0.4 |
|  |  | Mixed live and stillbirth (MLS) | 0.0 | 0.1 | 18.0 | 0.0 | 0.0 | 0.0 | 0.0 |
|  |  | Spontaneous abortion (SAB) | 0.0 | 0.0 | 0.0 | 94.8 | 12.1 | 79.1 | 34.6 |
|  |  | Induced abortion (IAB) | 0.0 | 0.0 | 0.0 | 0.1 | 81.4 | 0.1 | 1.5 |
|  |  | Unspecified abortion (UAB) | 0.0 | 0.0 | 0.0 | 0.0 | 4.0 | 2.0 | 0.8 |
|  |  | Ectopic or molar pregnancy (EM) | 0.0 | 0.0 | 0.0 | 0.0 | 0.0 | 8.5 | 60.8 |
|  |  | Uncategorized delivery (UDL) | 9.0 | 0.1 | 11.8 | 2.1 | 1.5 | 3.2 | 1.2 |
|  |  | Lost to follow-up (LTFU) | 0.7 | 0.4 | 0.5 | 0.3 | 0.2 | 0.9 | 0.5 |
|  | Algorithm 2 | Live birth (LB) | 89.5 | 0.0 | 40.8 | 0.2 | 0.1 | 0.6 | 0.1 |
|  |  | Stillbirth (SB) | 0.0 | 77.2 | 3.2 | 1.0 | 0.2 | 3.1 | 0.2 |
|  |  | Mixed live and stillbirth (MLS) | 0.0 | 0.0 | 9.9 | 0.0 | 0.0 | 0.0 | 0.0 |
|  |  | Spontaneous abortion (SAB) | 0.0 | 0.1 | 0.0 | 95.2 | 4.6 | 59.4 | 27.6 |
|  |  | Induced abortion (IAB) | 0.0 | 0.1 | 0.0 | 0.1 | 82.2 | 0.2 | 1.4 |
|  |  | Unspecified abortion (UAB) | 0.0 | 0.0 | 0.0 | 1.6 | 12.0 | 22.7 | 1.6 |
|  |  | Ectopic or molar pregnancy (EM) | 0.0 | 0.0 | 0.0 | 0.1 | 0.0 | 10.2 | 67.7 |
|  |  | Uncategorized delivery (UDL) | 9.7 | 22.2 | 45.5 | 1.5 | 0.7 | 2.8 | 0.8 |
|  |  | Lost to follow-up (LTFU) | 0.7 | 0.4 | 0.5 | 0.3 | 0.2 | 0.9 | 0.5 |
|  | Algorithm 3 | Live birth (LB) | 89.5 | 0.0 | 41.0 | 0.2 | 0.1 | 0.5 | 0.1 |
|  |  | Stillbirth (SB) | 0.0 | 77.1 | 3.2 | 0.6 | 0.2 | 2.8 | 0.2 |
|  |  | Mixed live and stillbirth (MLS) | 0.0 | 0.0 | 9.9 | 0.0 | 0.0 | 0.0 | 0.0 |
|  |  | Spontaneous abortion (SAB) | 0.0 | 0.2 | 0.0 | 96.1 | 4.7 | 60.4 | 27.8 |
|  |  | Induced abortion (IAB) | 0.0 | 0.1 | 0.0 | 0.1 | 82.2 | 0.2 | 1.4 |
|  |  | Unspecified abortion (UAB) | 0.0 | 0.0 | 0.0 | 1.6 | 12.1 | 22.8 | 1.6 |
|  |  | Ectopic or molar pregnancy (EM) | 0.0 | 0.0 | 0.0 | 0.1 | 0.0 | 10.2 | 67.6 |
|  |  | Uncategorized delivery (UDL) | 9.7 | 22.1 | 45.4 | 1.1 | 0.6 | 2.3 | 0.7 |
|  |  | Lost to follow-up (LTFU) | 0.7 | 0.4 | 0.5 | 0.3 | 0.2 | 0.9 | 0.5 |
|  | Algorithm 4 | Live birth (LB) | 89.5 | 0.0 | 41.0 | 0.2 | 0.1 | 0.5 | 0.1 |
|  |  | Stillbirth (SB) | 0.0 | 77.1 | 3.2 | 0.6 | 0.2 | 2.8 | 0.2 |
|  |  | Mixed live and stillbirth (MLS) | 0.0 | 0.0 | 9.9 | 0.0 | 0.0 | 0.0 | 0.0 |
|  |  | Spontaneous abortion (SAB) | 0.0 | 0.2 | 0.0 | 97.6 | 12.8 | 82.5 | 26.1 |
|  |  | Induced abortion (IAB) | 0.0 | 0.1 | 0.0 | 0.1 | 82.1 | 0.1 | 1.3 |
|  |  | Unspecified abortion (UAB) | 0.0 | 0.0 | 0.0 | 0.0 | 4.0 | 0.2 | 0.4 |
|  |  | Ectopic or molar pregnancy (EM) | 0.0 | 0.0 | 0.0 | 0.1 | 0.0 | 10.8 | 70.7 |
|  |  | Uncategorized delivery (UDL) | 9.7 | 22.1 | 45.4 | 1.1 | 0.6 | 2.2 | 0.7 |
|  |  | Lost to follow-up (LTFU) | 0.7 | 0.4 | 0.5 | 0.3 | 0.2 | 0.9 | 0.5 |

Pregnancies from retrospective and one of the prospective algorithms that overlapped by at least one day and matched one-to-one were included in the table. The retrospective algorithm was treated as the reference. For each outcome category in the reference algorithm, agreement was calculated as the number of pregnancies with the same outcome from the prospective algorithm divided by the total number in the reference category. Agreement was reported as a percentage. Unknown deliveries were grouped with live births in the retrospective algorithm.

### LTFU Pregnancies

Among LTFU pregnancies, 53% were LTFU (defined as the last pregnancy claim) between 8-12 weeks of gestation, 13% between 13-20 weeks, and 16% between 21-27 weeks (Table S6). Compared to pregnancies with observed outcomes, those LTFU had a higher prevalence of chronic hypertension, pregestational diabetes, and depression at LMP (Table S5), regardless of continuous enrollment requirements (Table S8-S9). LTFU pregnancies had more outpatient, inpatient, and emergency healthcare claims in the preconception period and early pregnancy, but fewer ongoing pregnancy claims (Table S5).

For brevity, the detailed description of the characteristics of LTFU pregnancies were presented only for A3 (Table 4), with characteristics of LTFU pregnancies in A1, A2, and A4 included in Tables S10-S12. Characteristics of LTFU pregnancies differed substantially based on the number of ongoing pregnancy claims, and among ICD-10 pregnancies, characteristics also differed by whether week-specific gestational age codes were present (Table 4). LTFU pregnancies with >1 pregnancy claim or ≥1 week-specific gestational age code were more often observed in younger women with fewer comorbidities. Most LTFU pregnancies with only 1 pregnancy claim (93%) or 0 week-specific gestational age codes (79%) were LTFU before 20 weeks of gestation. The corresponding proportions were lower among those with >1 pregnancy claims (42%) or ≥1 week-specific gestational age code (36%), respectively (Table 4). The cumulative incidence of disenrollment within 30 days after LTFU was higher among pregnancies with >1 versus 1 pregnancy claim, and among pregnancies with ≥1 versus 0 week-specific gestational codes in the ICD 10 era (53% vs 16% and 60% vs 24%, respectively) (Table 4).

**Table 4.**
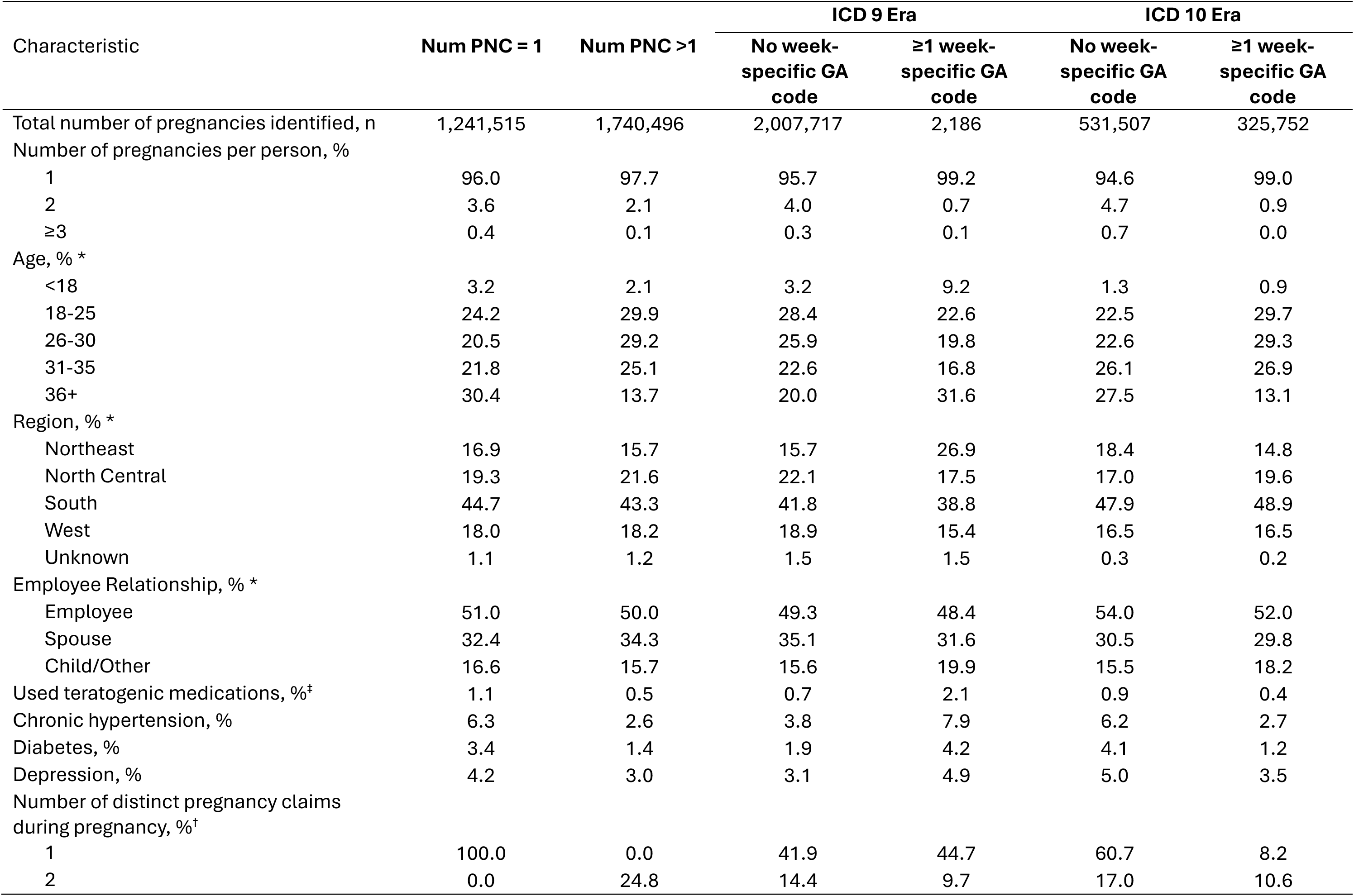
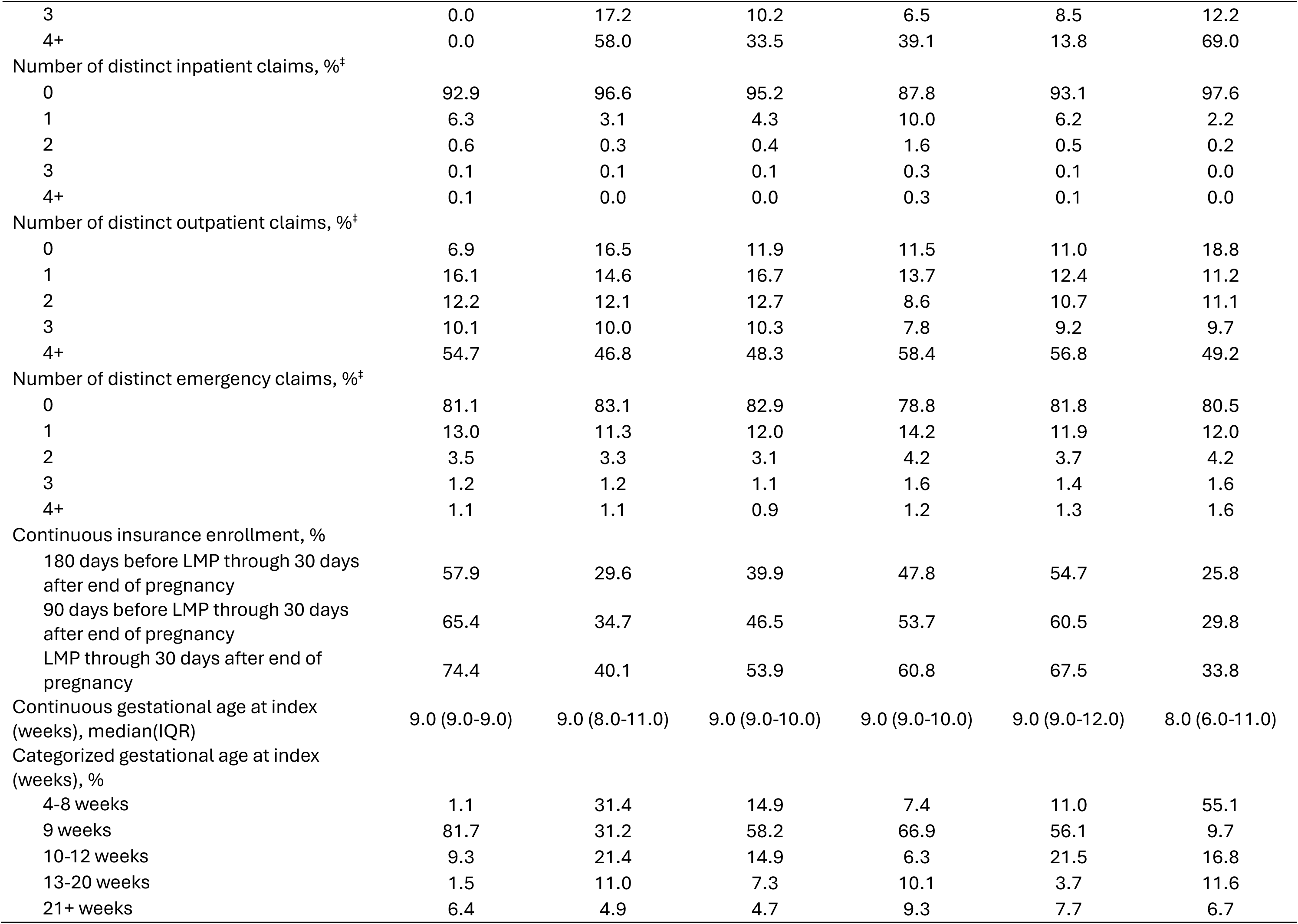
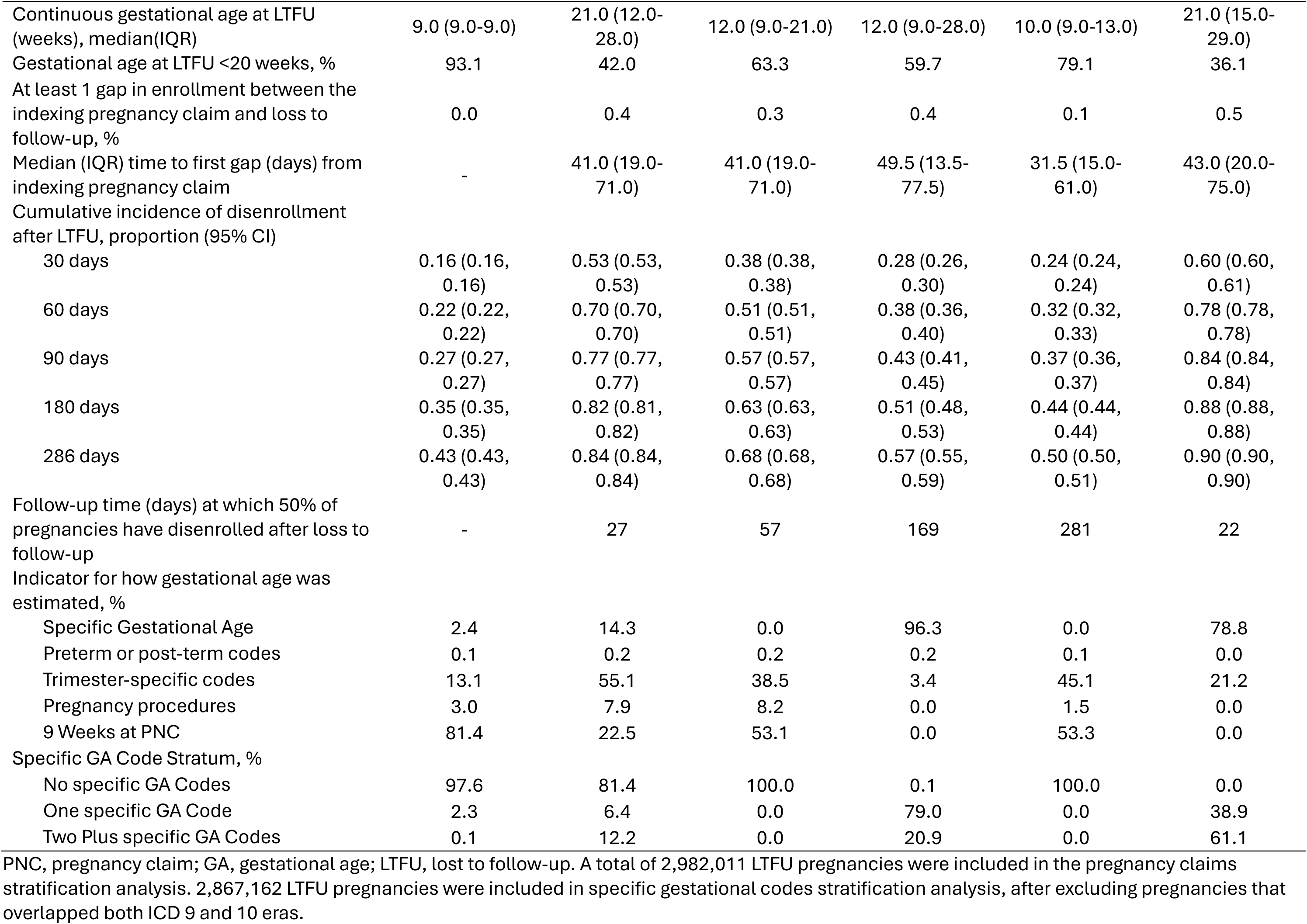
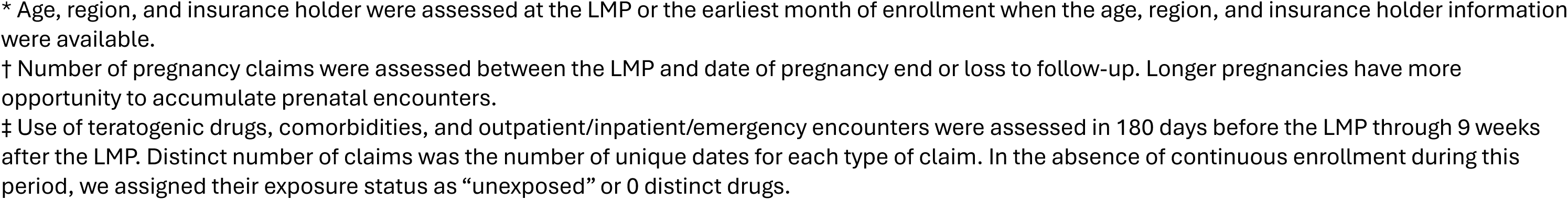
Characteristics of pregnancies lost to follow-up identified by algorithm 3 stratified by number of pregnancy claims and by number of specific gestational codes.

### Manual review of LTFU pregnancies

Among the 60 reviewed pregnancies, both reviewers agreed that 28 (41%) were probably pregnancies (Table S13) with an additional 5 (8%) by consensus (Table S14). 8 out of 10 pregnancies with ≥1 week-specific GA code were considered to be true pregnancies with high agreement between reviewers, compared to both pregnancies with no, or only non-specific, GA codes (Table S13). Reviewers more often agreed that the person was probably pregnant when more supporting information was present (e.g., 1 ongoing pregnancy claim and week-specific gestational age code) in the ICD-10 but not the ICD-9 era. When reviewers agreed the person was probably pregnant, the most commonly cited evidence was disenrollment before the end of pregnancy (Table S15). When reviewers agreed that the person probably was not pregnant, the most common reason was an apparent miscode in a complex care encounter. Overall, we found that pregnancies LTFU with week-specific GA codes in the ICD-10 era were more likely true pregnancies, while only around half of other manually reviewed pregnancies were likely pregnancies.

### Sensitivity analyses

Pregnancies with ≥180 days of pre-LMP continuous enrollment had more comorbidities, outpatient claims, and emergency claims (Table S8, Table S16), but outcome distributions and agreement were consistent with the main analysis (Tables S17-S19). Results were similar after further restriction to pregnancies with continuous enrollment through 307 days post-LMP (Table S9, Tables S20-S23), except that the proportion of LTFU pregnancies in the prospective cohorts decreased by 11% (Table S21) and had shorter gestational lengths (Table S22).

Compared with ICD-9 era pregnancies, ICD-10 era pregnancies had higher prevalence of comorbidities, possibly due to the higher proportion of continuous insurance enrollment (Tables S24-S27). Fewer uncategorized deliveries were identified in the ICD-10 era (Tables S28-S29). ICD-10 era pregnancies also had a wider gestational length distribution among live births, mixed live and stillbirths, and stillbirths, compared to ICD-9 era pregnancies, reflecting the availability of ICD-10 codes for gestational age (Tables S30-S31). Outcome agreement between the prospective and retrospective algorithms was higher for the ICD-10 than the ICD-9 era, particularly for live births (96 % vs 87%, Tables S32-S33).

Results were similar when a 7-day window was used to group pregnancy outcome codes compared with the 30-day window in our primary analysis (Tables S34-S38).

## Discussion

In this article, we evaluated four novel algorithms for prospectively identifying pregnancies in private payor claims data in comparison to an established, retrospective algorithm.^7^ Pregnancy distributions were similar across the four algorithms, suggesting that our proposed algorithms were robust to the prioritization scheme used to assign a pregnancy outcome to a group of related codes. Further, all four prospective algorithms largely agreed with the retrospective algorithm, particularly for the most common pregnancy outcomes (live birth and spontaneous abortion). This held true in both the ICD-9 and ICD-10 eras. Some disagreement was observed, reflecting different algorithm decision rules. Overall, these findings suggest, first, that identifying pregnancies LTFU minimally affects the identification of pregnancies with observed outcomes and, second, that our prospective algorithms have similar validity to a retrospective algorithm for pregnancies with observed outcomes.

This study extends previous research showing that pregnancies LTFU comprise a large percentage of pregnancies observed in claims data by demonstrating that these pregnancies may differ meaningfully from those with observed outcomes.^2^ In our study, pregnancies LTFU tended to occur in younger people with a higher prevalence of chronic comorbidities than pregnancies with observed outcomes. These findings suggest LTFU pregnancies may represent a large, non-random subset of the target population in studies of prenatal exposures. Simply excluding these pregnancies could result in meaningful selection bias.^18,19^

The extent of selection bias, however, will depend on whether LTFU pregnancies represent true pregnancies. In this study, LTFU pregnancies had wide variation in number of pregnancy-related claims. Pregnancies with ≥2 pregnancy claims or ≥1 week-specific gestational age code (during the ICD-10 era) were more similar in their pre-pregnancy comorbidity and geographic distribution to pregnancies with observed outcomes, though they still tended to be younger. Further, these pregnant people overwhelmingly disenrolled quickly after LTFU, which often occurred on or after 20 weeks’ gestation. Alongside results from the manual claim review, these data suggest that these are likely true pregnancies among persons who disenrolled from or changed health insurance (e.g., switched to Medicaid) during pregnancy. This may explain the higher proportion of young enrollees among these pregnancies, as younger people in the U.S. experience more insurance churn.^17^

In contrast, patterns differed among LTFU pregnancies with only 1 pregnancy claim or 0 week-specific gestational age codes (ICD-10 era). These pregnancies tended to occur among older people, people from the Northeastern region of the U.S., and people who had more comorbidities and claims. There are multiple potential explanations for these differences. Given that over 80% of these pregnancies were LTFU prior to 20 weeks’ gestation, these could overwhelmingly represent early losses and terminations. This hypothesis would align with the older age and higher comorbidity prevalence in this population, within which early loss is more likely.^36^ Early losses would also be unlikely to lead to disenrollment in preference for Medicaid coverage of pregnancy; this is further supported by the observed low disenrollment for these pregnancies. However, it is also possible that these observed pregnancies are due to coding errors, an explanation supported by manual claims review where reviewers cited an apparent miscode during a complex care encounter as the most common reason for classifying pregnancy episodes as “probably not pregnant”: patients with more comorbidities also have more contact with the healthcare system and therefore more opportunity for miscodes.

Furthermore, in line with previous research demonstrating greater errors in the estimation of gestational age for pregnancies not ending in delivery,^37^ the estimated gestational age of pregnancies LTFU could be also be prone to error. The early gestational age at LTFU is likely observed because most of these pregnancies had no gestational age codes and were thus assigned an LMP by assuming the pregnancy was 9 weeks’ gestation at their first and often only pregnancy claim.

This study has important strengths. Our proposed pregnancy algorithms are built on a deep literature investigating optimal approaches to identify pregnancies in claims data, and we have made SAS code for this algorithm publicly available. Further, we compared the performance of our algorithm to an established pregnancy identification approach in Marketscan claims data. However, this study is also subject to important limitations. We did not have access to gold standard reference data, such as medical charts, to evaluate the validity of identified pregnancies, instead relying on manual review of line-level claims.

While claims are adjudicated and thus should represent real care events, some miscoding is still expected. Further, manual review was insufficient to evaluate the validity of the gestational age of identified pregnancies. Future work should prioritize replicating these results in claims data linked to other data sources, such as electronic health records.

Finally, our analyses were limited to private payor claims data in the U.S. The prevalence and patterns of LTFU pregnancies may substantially differ in other U.S. databases, such as Medicaid, in which pregnancy is an indication for coverage at specific income thresholds, and in electronic health records data, in which patient care may appear fragmented, as well as in other countries with single-payor healthcare systems and/or population-based health registries.

## Conclusions

There has been much debate surrounding whether claims-based comparative analyses of prenatal exposures should include LTFU pregnancies,^38^ particularly on the tradeoffs between potential reductions in selection bias^18^ versus increases in misclassification of episodes and error in the estimation of gestational age. Our analyses point to wide variation in the supporting data observed within pregnancies LTFU, suggesting that investigators including these pregnancies in comparative studies may need to consider additional criteria, such as the presence of a week-specific gestational age code. We recommend that investigators should include pregnancies LTFU in comparative studies to avoid bias,^18^ but should also implement sensitivity analyses to investigate the potential impact on results.^39^ Future work to establish best practices for inclusion of pregnancies LTFU is needed.

## Data Availability

Data included in these analyses can be obtained through a data use agreement with Merative. Copyright 2026 Merative. All Rights Reserved.

https://github.com/Safe2Treat/Pregnancy-algorithm-prospective

## Acknowledgements

Data included in these analyses can be obtained through a data use agreement with Merative. Copyright ©2026 Merative. All Rights Reserved.

