## Supplemental Information for "Algorithms for Prospectively Identifying Pregnancies and Their Outcomes in a US Insurance Claims Database"

- **Table S13.** Results from manual line-level claims review. Two reviewers were provided up to 6 months of claims from before and after an identified pregnancy. Reviewers were asked to determine whether they believed the person probably was or probably was not

pregnant during an assigned window. Reviewers were then asked to indicate their level of confidence in the determination (confident or not confident). Results in this table show pregnancies were categorized according to whether the two assigned reviewers (1) agreed that this probably was a pregnancy, (2) agreed that this probably was not a pregnancy, or (3) disagreed as to whether the window was probably a pregnancy. We report counts and weighted percentages. Results are further stratified according to whether both reviewers were confident in their selection or at least one indicated not being confident. ..... 74

**Table S33.** Agreement of pregnancy outcomes identified by overlapping pregnancies across algorithms among pregnancies identified in the ICD-10 era (i.e., pregnancies with last menstrual periods on or after January 1, 2016). ... 107

**Table S34.** Characteristics of pregnancy cohort identified by the retrospective and prospective algorithms using the 7-day window to group pregnancy outcome codes ... 108

**Table S35.** Characteristics of pregnancy cohort identified by the retrospective and prospective algorithms, stratified by observed outcome versus lost to follow-up (LTFU) status using the 7-day window to group pregnancy outcome codes ... 110

**Table S36.** Distribution of pregnancy outcomes and gestational age at the pregnancy outcome or loss to follow-up across the retrospective and prospective pregnancy identification algorithms using the 7-day window to group pregnancy outcome codes ... 113

**Table S37.** Distribution of gestational age at the pregnancy outcome or lost to follow-up date, stratified by pregnancy outcome, across algorithms using the 7-day window to group pregnancy outcome codes ... 114

**Table S38.** Agreement of pregnancy outcomes identified by overlapping pregnancies across algorithms using the 7-day window to group pregnancy outcome codes ... 116

References ... 117

### Methods

**Methods S1.** Methodology used for manual claim review.

We implemented stratified random sampling to select pregnancies from manual review, including only those pregnancies with last menstrual periods between July 1, 2000 an February 1, 2023. All pregnancies were reviewed twice by a random pairing of reviewers, selected from BZ, CDL, ES, OO, and MEW, all of whom are perinatal epidemiologists with extensive training using administrative healthcare data to study pregnancy. All abstractors were provided with the instructions below for the manual claim review. Disagreements were resolved by discussion, and if consensus could not be reached, we reported the decision reached by the majority of reviewers.

#### ABSTRACTOR INSTRUCTIONS

##### Background

We have implemented five algorithms to identify pregnancies in MarketScan claims data. Four of these five algorithms identify pregnancies that were lost to follow-up (i.e., their end-of-pregnancy outcomes are not observed in MarketScan). **We are conducting this review because we would like to understand if the series of claims that we've identified as a pregnancy truly do or do not represent a pregnancy, based on line-level manual claim review.**

##### Abstractor Instructions:

BZ has selected a random sample of pregnancies with unobserved outcomes from MarketScan, based on algorithm 3. For each pregnancy, BZ has compiled a list of all inpatient and outpatient claims from 6 months before the estimated last menstrual period (LMP) through 6 months after the pregnancy’s loss to follow-up date. In addition, he has provided the start and end date for the index pregnancy as well as the start date, end date, and assigned end-of-pregnancy outcome for the most recent prior and subsequent pregnancy.

Abstractors should complete the following steps for each pregnancy:[a]

1. Identify the pregnancy record you need to review at the following file: [FILE NAME]. Each row represents a unique combination of the pregnancy identifier and the reviewer’s identifier. This information has additionally been concatenated into one record identifier.
2. Create a new REDCap form this pregnancy record in the following REDCap survey, “Marketscan Pregnancy Algorithm Claims Review- 22-2471”.
3. Review the line-level claims compiled for that pregnancy. Each pregnancy has a unique Excel file where these claims are recorded, which can be found on the N2

server at [LOCATION]. *Before reviewing, double-check that the pregnancy ID for the claims aligns with your assigned record.*

   a. Review these line-level claims to determine if the person probably was or was *not* pregnant between the provided start and end dates. Consult the figure in the REDCap form that provides example evidence that can be used to support this decision, *though this is not an exhaustive list.*
   b. Assign a level of confidence to that determination (confident or not confident).

4. Once completed, save the REDCap record.

[a] File paths are suppressed, as they are stored on secure servers. Suppressed text is indicated with brackets.

#### REDCAP QUESTIONS

##### Background

We have implemented five algorithms to identify pregnancies in MarketScan claims data. Four of these five algorithms identify pregnancies that were lost to follow-up (i.e., their end-of-pregnancy outcomes are not observed in MarketScan). **We are conducting this review because we would like to understand if the series of claims that we've identified as a pregnancy truly do or do not represent a pregnancy, based on line-level manual claim review.**

For each pregnancy, Baijun Zhou has compiled a list of all inpatient and outpatient claims from 6 months before the estimated last menstrual period (LMP) through 6 months after the pregnancy's loss to follow-up date. In addition, he has provided the start and end dates for this identified pregnancy as well as the start date, end date, and assigned end-of-pregnancy outcomes for the most recent prior and subsequent pregnancy.

##### Instructions

Review the line-level claims for the assigned pregnancy. Each pregnancy has a unique Excel file where these claims are recorded, which can be found at **[LOCATION]**. ***Before reviewing, double check that the pregnancy ID for the claims aligns with your assigned record.***

1. Review these line-level claims to determine if the person probably was or was *not* pregnant between the provided start and end dates. Consult the figure in this REDCap form that provides example evidence that can be used to support this decision (*non-exhaustive list*).
2. Assign a level of confidence to this determination (confident or not confident).
3. Once completed, save the REDCap record.

##### Questions

1. Reviewer ID:
2. Pregnancy ID:

We are trying to validate some pregnancies where we're uncertain if the person was truly pregnant. Below, we provide a (non-exhaustive) list of some instances that could have created uncertainty and potential evidence that the person was likely pregnant or not during the start and end dates assigned to this identified pregnancy.

| Probably Pregnant | Probably NOT Pregnant |
| --- | --- |
| • **Disenrolled before the end of pregnancy**.<br>• **Apparent loss or termination**. This could be indicated by unwanted pregnancy or vaginal bleeding codes. Other health experiences may also indicate loss such as a vehicular accident or an emergency room claim.<br>• **Erroneously split 1 pregnancy into 2.** Claims may indicate that a person was continuously pregnant through the assigned loss to follow-up date, and this pregnant time is attributed to a subsequent pregnancy.<br>• **Pregnancy outcome code found during manual review.** A relevant code was likely missed by the algorithm.<br>• **Provider associated with claim is likely to provide pregnancy care,** such as OBGYN, midwife, or family planning. | • **This current “pregnancy” is likely postpartum care for a prior pregnancy.** This may be indicated by, for example, codes for postpartum care or a recent pregnancy outcome.<br>• **Recent evidence that pregnancy is unlikely.** The person had a hysterectomy or oophorectomy before this pregnancy window (without ART/IVF), or is using highly effective contraception such as a LARC<br>• **Apparent reproductive history coding.** Care patterns may reflect workup before a major procedure (e.g., hysterectomy, oophorectomy).<br>• **Preconception counseling was misclassified as pregnancy.** This could be indicated, for example, by the presence of preconception counseling codes (e.g., ICD-10 code Z31.61).<br>• **Apparent miscode among larger care encounter.** For example, a venous thromboembolism (VTE) is documented, but the only pregnancy-related code is "VTE in pregnancy" with no other supporting evidence. |

3. Was this person pregnant during the estimated start and end dates?
   a. Probably yes
   b. Probably no
4. Indicate your level of confidence in this determination.
   a. Confident
   b. Not confident

If “Probably yes” to 3:

5. What evidence did you use to determine that this person was likely pregnant during the estimated pregnancy start and end dates? Select all that apply.
   a. Disenrolled before the end of pregnancy
   b. Apparent loss or termination
   c. Erroneously split 1 pregnancy into 2
   d. Pregnancy outcome code observed.

        i. What was the code type?
        ii. What was the code?
    e. Provider associated with claim is likely to provide pregnancy care
    f. Other (please specify)

If “Probably no” to 3:

5. What evidence did you use to determine that this person was likely NOT pregnant during the estimated pregnancy start and end dates? Select all that apply.
    a. Postpartum claims flagged as a new pregnancy
    b. Recent evidence that pregnancy unlikely
    c. Preconception counseling flagged as a new pregnancy
    d. Apparent miscode among complex care encounter
    e. Other (please specify)

### Tables

**Table S1.** Detailed tabular description of the prospective approach used to identify pregnancies from the Merative™ MarketScan® Commercial Claims and Encounters Database (hereafter, “MarketScan”). The four algorithms are distinguished by their approaches to assigning pregnancy outcomes to pregnancy outcome groups (i.e., groups of claims with at least 1 pregnancy outcome code), indicated in each column.

| Step | Algorithm 1 | Algorithm 2 | Algorithm 3 | Algorithm 4 |
| --- | --- | --- | --- | --- |
| **00 - Prepare the MarketScan claims data for implementation of the algorithm.** | | | | |
| 0a | We selected International Classification of Disease, 9th and 10th edition, Clinical Modification (ICD-9-CM, ICD-10-CM) diagnosis and procedure codes, Current Procedure Terminology (CPT) codes, Healthcare Common Procedure Coding System (HCPCS) codes, and prescription fills indicating pregnancy based on published literature and manual code review. These codes were then classified as indicative of ongoing pregnancy, pregnancy outcomes, or gestational age based on reviewer agreement (MRD, JK, ES, CDL) and discussion with clinical colleagues (LK). Specifically, MRD and JK reviewed codes independently; ES reviewed disagreements and discussed them with CDL and MEW. Any places of uncertainty after discussion were reviewed with LK. | | | |
| 0b | MarketScan claims data contains adjudicated claims data for outpatient services, inpatient services and admissions, and prescription fills as well as enrollment information with limited demographic data for beneficiaries. The first step of defining pregnancies was to gather the relevant claims from the raw MarketScan data, creating derived files such that every row is a diagnosis or procedure code from a claim. Qualifying claims had to occur during an enrollment month where a person’s sex was female, and they were 12-55 years of age (inclusive). Further, we define the dates associated with each claim using a series of prespecified steps.<br><br>1. We gathered all diagnosis codes used in the algorithm from outpatient and inpatient claims (Excel file: “Delivery_GA_PregMarker_Codes_forGitHub.xlsx” on GitHub, sheets: prenatal, preg_outcome, gest_age).<br>a. Outpatient codes: We collected all diagnosis codes from outpatient service records and retained the date of service.<br>b. Inpatient codes: We gathered all unique combinations of diagnosis codes and service dates from inpatient services and admissions claims.<br>i. For codes from inpatient services, we retained the date of service.<br>ii. For codes from inpatient admissions, we retained the admission date.<br>2. We gathered all procedure codes used in the algorithm from outpatient and inpatient claims (Excel file: “Delivery_GA_PregMarker_Codes_forGitHub.xlsx” on GitHub, sheets: prenatal, preg_outcome, gest_age).<br>a. Outpatient codes: We retained each distinct code and date combination from the outpatient service claims.<br>b. Inpatient codes:<br>i. We prioritized procedures recorded on inpatient service files and retained the service date for that claim.<br>ii. For inpatient admission files, we retained only those procedure codes for an individual that were not represented on linked inpatient service files. We retained the admission date as the date of the procedure.<br>3. We gathered all prescription fills for misoprostol and mifepristone that could represent care for an incomplete miscarriage or induced abortion (based upon U.S. care standards).[1–4]<br>a. We used MarketScan’s Redbook file to identify 11-digit National Drug Codes (NDCs) for drugs with the generic names misoprostol and mifepristone. We then identified all prescription fills based upon 9-digit NDCs from this list.<br>b. We limited to those fills that would represent care for an incomplete miscarriage or induced abortion. | | | |

| | |
| --- | --- |
| | i. Mifepristone: Prescription claims for 200 mg tablets with 1-2 tablets dispensed.<br>ii. Misoprostol: Prescription claims where the total dose dispensed was 800-3,200 mcg and evenly divisible by 200. |
| 0c | Gather all of the following to be used in the algorithm:<br>• Pregnancy claims: Claims with ≥1 code with evidence of ongoing pregnancy.[5]<br>• Pregnancy outcome claims: Claims with ≥1 pregnancy outcome code.[5–12]<br>• Gestational age claims: Claims with ≥1 code with information regarding the gestational age of the pregnancy at the claim.[12–15]<br>• Prescription fills: These were gathered in #3 above. |
| **1 – Identify groups of pregnancy outcome claims—hereafter pregnancy outcome groups.** | |
| 1a | Group pregnancy outcome claims within a 30-day updating window of each other into one pregnancy outcome group. To illustrate, if claim 2 occurred <30 days after claim 1 and claim 3 occurred <30 days after claim 2, these would be considered one pregnancy outcome group.<br>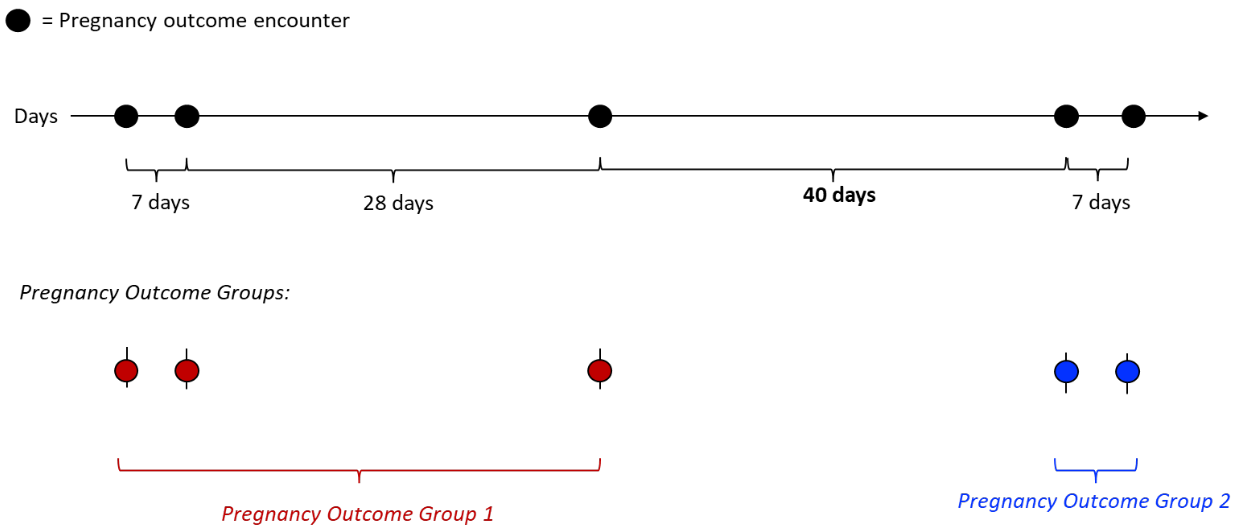<br><br>This algorithm assumes that all pregnancy outcome claims within the same pregnancy outcome group describe the same pregnancy outcome. Step 2B will use one of four algorithms to determine the pregnancy outcome most likely described by the pregnancy outcome claims in that pregnancy outcome group. |
| **2 – Assign a final pregnancy outcome to each pregnancy outcome group.** The goal of this step is to determine which pregnancy outcome is most likely described by each pregnancy outcome group. | |

| | | | |
|---|---|---|---|
| 2a | The following outcomes may be represented by diagnosis or procedure codes in pregnancy outcome claims:<br>1. Live birth, multiple gestation (LBM);<br>2. Live birth, singleton or Livebirth, unclassified number of gestation (LBS);<br>3. Mixed live and stillbirth (MLS);<br>4. Stillbirth (SB);<br>5. Uncategorized delivery (UDL);<br>6. Spontaneous abortion (SAB);<br>7. Induced abortion (IAB);<br>8. Unspecified abortion (UAB);*<br>9. Ectopic or molar pregnancy (EM); and<br>10. Abortion, ectopic, or molar pregnancy (AEM).<br><br>*These included qualifying prescription fills for mifepristone and misoprostol. | | |
| 2b | Assign a final pregnancy outcome using the hierarchy below.<br>1. LBM<br>2. LBS<br>3. MLS<br>4. SB<br>5. UDL<br>6. SAB<br>7. IAB<br>8. UAB<br>9. EM<br>10. AEM | Identify pregnancy outcome groups that have concordant pregnancy outcome codes only. Here, we define concordant outcomes as those outcomes that, in combination, could describe the same pregnancy outcome. For example, a spontaneous abortion code and an unspecified abortion code could together still define a spontaneous abortion.<br><br>Assign the concordant outcome corresponding to those pregnancy outcome codes. Do not consider medication fills for determining if a pregnancy outcome group contains concordant outcomes:<br>1. LBM + UDL = LBM<br>2. LBS + UDL = LBS<br>3. MLS + UDL = MLS<br>4. SB + UDL = SB<br>5. SAB + UAB = SAB<br>6. IAB + UAB = IAB<br>7. EM + AEM = EM<br><br>Pregnancy outcome groups with only concordant codes are complete after this step. | |
| 2b | | For the rest of the pregnancy outcome groups, use a stepwise approach to assign a final pregnancy outcome.<br><br>Apply Hierarchy #1, to determine if procedure codes, diagnosis codes, or prescription fills will be used to determine the pregnancy outcome. The pregnancy outcome with code(s) at the highest level of Hierarchy #1 | Consider those *pregnancy outcome groups* with some diagnosis and/or procedure codes indicating discordant outcomes but ≥ 1 delivery procedure code and concordant outcomes when only considering delivery codes.<br><br>Consider only the delivery codes and assign the concordant pregnancy outcome:<br>1. LBM + UDL = LBM<br>2. LBS + UDL = LBS<br>3. MLS + UDL = MLS<br>4. SB + UDL = SB |

| | | | |
|---|---|---|---|
| | | determine the final pregnancy outcome.<br><br>Hierarchy #1:<br>1. Procedure code<br>2. Diagnosis code<br>3. Prescription fill (abortion outcomes only)<br><br>For pregnancy outcome groups with ≥2 codes at the <u>same level of Hierarchy #1</u> that <u>describe different outcomes</u> (e.g., a procedure code for live birth and stillbirth), apply Hierarchy #2.<br><br>Hierarchy #2<br>1. LBM<br>2. LBS<br>3. MLS<br>4. SB<br>5. UDL<br>6. SAB<br>7. IAB<br>8. UAB<br>9. EM<br>10. AEM | |
| 2c | | Evaluate those pregnancy outcome groups with outcomes assigned in 2b.<br><br>Consider two situations:<br>1. There are concordant delivery codes after ignoring non-delivery pregnancy outcome codes.<br>○ Action: Consider only delivery codes (diagnosis <u>and</u> procedure) within the pregnancy outcome | Consider those *pregnancy outcome groups* with some diagnosis and/or procedure codes indicating discordant outcomes but ≥ 1 delivery procedure code and discordant outcomes when only considering delivery codes.<br><br>Assign the pregnancy outcome groups as having an UDL. |

| | | | | |
|---|---|---|---|---|
| | | group and assign the outcome as the concordant delivery type.<br>2. There are discordant delivery codes after ignoring non-delivery outcome codes.<br>○ Action: Recategorize these pregnancy outcome groups as UDLs. | | |
| 2d | | Evaluate those pregnancy outcome groups with outcomes assigned in 2b-2c that were assigned an abortion outcome (i.e., SAB, IAB, UAB).<br><br>Consider two situations:<br>1. There are concordant abortion codes (including prescription fills) after ignoring non-abortion pregnancy outcome codes.<br>○ Action: Consider only abortion codes and prescription fills within the *pregnancy outcome group* and recategorize the pregnancy outcome according to the concordant abortion type.<br>2. There are discordant abortion codes after ignoring non-abortion pregnancy outcome codes.<br>○ Action: Recategorize the pregnancy outcome group as a UAB. | Consider all other pregnancy outcome groups with discordant pregnancy outcome codes. Assign these groups a pregnancy outcome using a stepwise approach.<br><br>First, apply Hierarchy #1 to determine if procedure codes, diagnosis codes, or prescription fills will be used to determine the final pregnancy outcome. The pregnancy outcome code(s) at the highest level of Hierarchy #1 will determine the final pregnancy outcome.<br><br>Hierarchy #1:<br>1. Procedure code<br>2. Diagnosis code<br>3. Prescription fill<br><br>However, for pregnancy outcome groups with ≥2 codes at the same level of Hierarchy #1 that describe different outcomes (e.g., procedure codes for LBS and SB), apply Hierarchy #2.<br><br>Hierarchy #2:<br>1. SAB | Consider those pregnancy outcome groups with discordant pregnancy outcomes (per diagnosis and procedure codes) and ≥ 1 non-delivery procedure code. Assign these groups a pregnancy outcome using the following hierarchy for the procedure code(s).<br><br>1. EM<br>2. SAB<br>3. IAB<br>4. UAB<br>5. AEM |

| | | | | |
|---|---|---|---|---|
| | | | 2. IAB<br>3. UAB<br>4. SB<br>5. LBM<br>6. LBS<br>7. MLS<br>8. UDL<br>9. EM<br>10. AEM | |
| 2e | | | Apply additional data cleaning to pregnancy outcome groups that were assigned an abortion outcome (i.e., SAB, IAB, UAB) in steps 2b-2d.<br><br>Consider two situations:<br>1. There are concordant abortion codes after ignoring non-abortion codes.<br>○ Action: Consider only abortion codes and prescription fills within the pregnancy outcome group and assign the concordant abortion type.<br>2. There are discordant diagnosis and/or procedure codes for abortion outcomes after ignoring non-abortion outcome codes.<br>○ Action: Recategorize the pregnancy outcome as an UAB. | Consider all other discordant pregnancy outcome groups. Assign a pregnancy outcome using the stepwise approach below.<br><br>First, apply Hierarchy #1, to determine if diagnosis codes or prescription fills will be used to determine the pregnancy outcome for the *pregnancy outcome group*. The pregnancy outcome code(s) at the highest level of Hierarchy #1 will determine the final pregnancy outcome.<br><br>Hierarchy #1:<br>1. Diagnosis code<br>2. Prescription fill<br><br>However, for pregnancy outcome groups with ≥2 codes at the same level of Hierarchy #1 that describe different outcomes (e.g., both a diagnosis code for LBS and SB), apply Hierarchy #2.<br><br>Hierarchy #2:<br>1. SAB<br>2. IAB<br>3. UAB<br>4. SB |

| | | | | |
|---|---|---|---|---|
| | | | | 5. LBM<br>6. LBS<br>7. MLS<br>8. UDL<br>9. EM<br>10. AEM |
| 2f | | | | Apply additional data cleaning to those pregnancy outcome groups that were assigned an abortion outcome (i.e., SAB, IAB, UAB) in steps 2b-2e.<br><br>Consider two situations:<br>1. There are diagnosis and/or procedure codes for SAB and IAB, with or without UAB codes, ignoring non-abortion pregnancy outcome codes.<br>○ Action: Recategorize the pregnancy outcome as a SAB.<br>2. There are concordant abortion codes (diagnosis and/or procedure), ignoring non-abortion pregnancy outcome codes.<br>○ Action: Recategorize the final abortion outcome.<br>▪ SAB+UAB=SAB<br>▪ IAB+UAB = IAB |
| 2g | **Identify the date of the pregnancy outcome for each *pregnancy outcome group*.** This date represents the most likely date that a pregnancy outcome occurred or was treated.<br><br>Assign a pregnancy outcome date to each of the *pregnancy outcome groups* following the hierarchical steps below. Specifically, once a pregnancy outcome date is assigned, do not continue to any subsequent steps.<br><br>If the pregnancy outcome assigned to the pregnancy outcome group is a delivery (LBM, LBS, SB, MLS, UDL):<br><br>1. Define the pregnancy outcome date as the date of the first inpatient claim with ≥1 delivery procedure code, regardless of the type of delivery. | | | |

*Example:*

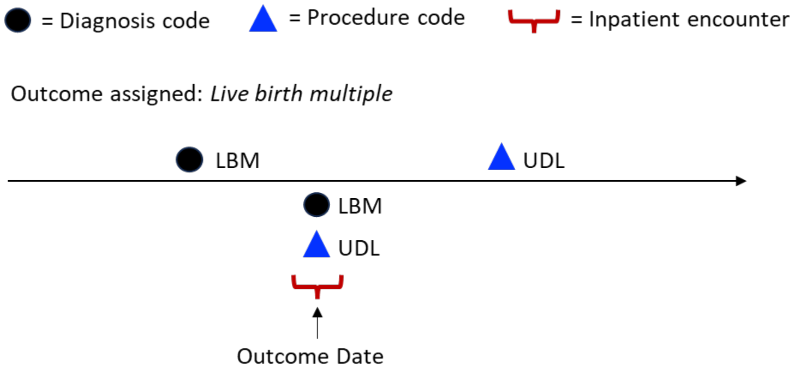

2. Otherwise, define the pregnancy outcome date as the date of the <u>first</u> claim with a *concordant* procedure code (see **Step 2b**).

*Example:*

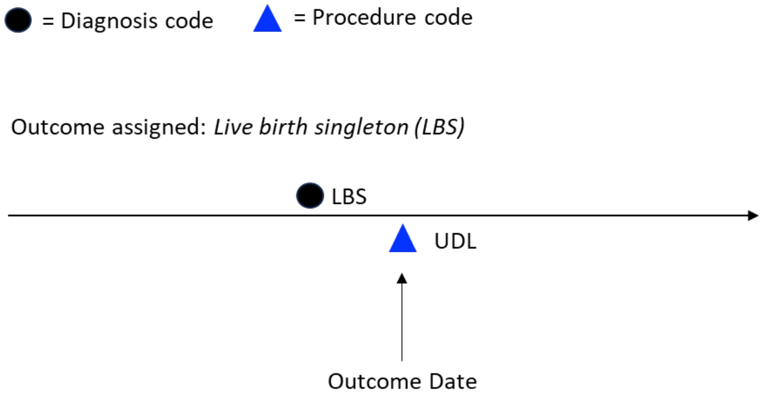

3. Otherwise, define the pregnancy outcome date as the date of the <u>first</u> claim with a delivery procedure code. Note: Due to secondary cleaning of deliveries in Algorithms 2-4, some UDLs will not have UDL procedure codes, but may have other delivery procedure codes.

*Example:*

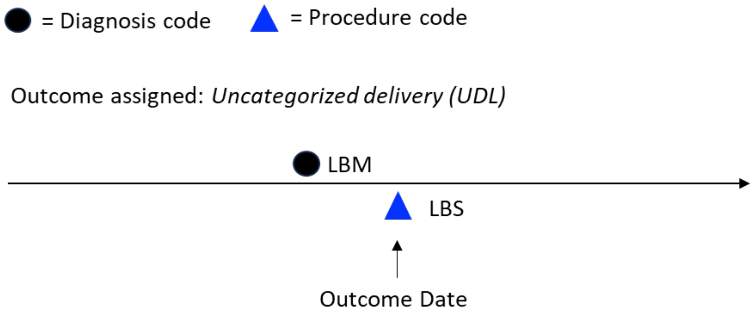

4. Otherwise, define the pregnancy outcome date as the date of the <u>first</u> claim with a *concordant* diagnosis code.

   *Example:*

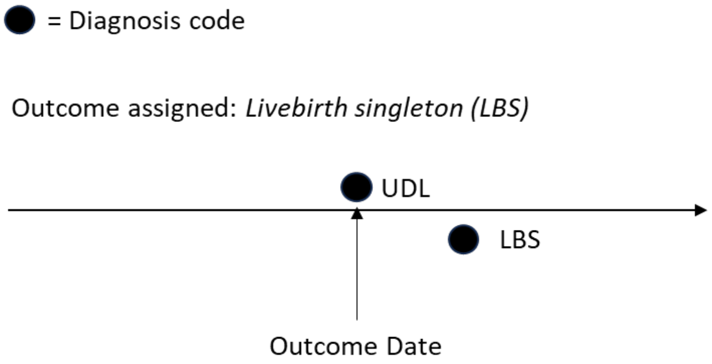

5. Otherwise, define the pregnancy outcome date as the date of the <u>first</u> claim with a delivery diagnosis code. Note: Due to secondary cleaning of deliveries in Algorithms 2-4, some UDLs will not have UDL diagnosis codes but may have other delivery diagnosis codes.

   *Example:*

<table>
<tr>
<td></td>
<td>

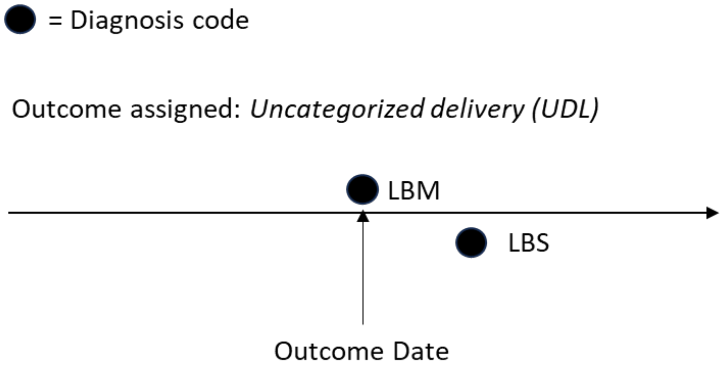

If the pregnancy outcome assigned to the pregnancy outcome group is an abortion (SAB, IAB, UAB):

1. Define the pregnancy outcome date as the date of the <u>first</u> claim with a *concordant* procedure code (see **Step 2b**).

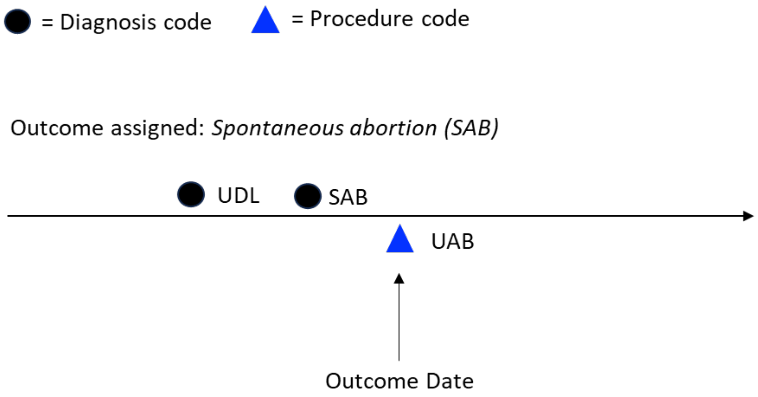

2. Otherwise, define the pregnancy outcome date as the date of the <u>first</u> claim with an abortion procedure code. Note: Due to secondary cleaning of abortions in Algorithms 2-4, some UABs will not have UAB procedure codes but may have other abortion procedure codes.

</td>
</tr>
</table>

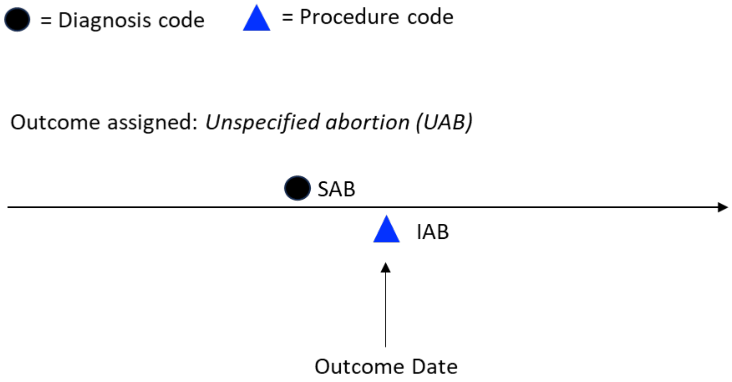

3. For Algorithm 4 Only: Otherwise, define the pregnancy outcome date as the date of the <u>first</u> claim with an abortion procedure code. Note: Due to secondary cleaning of abortions in Algorithm 4, some SABs will not have SAB nor UAB procedure codes but IAB procedure codes.

   *Example: If someone had a SAB diagnosis code, IAB procedure code, and UAB diagnosis code, they would have been assigned as SAB in Algorithm 4. In this case, the date of the UAB would be the date of the IAB procedure code.*

4. Otherwise, define the pregnancy outcome date as the date of the <u>first</u> claim linked to a prescription fill for mifepristone or misoprostol, prioritizing mifepristone over misoprostol.

   *Example:*

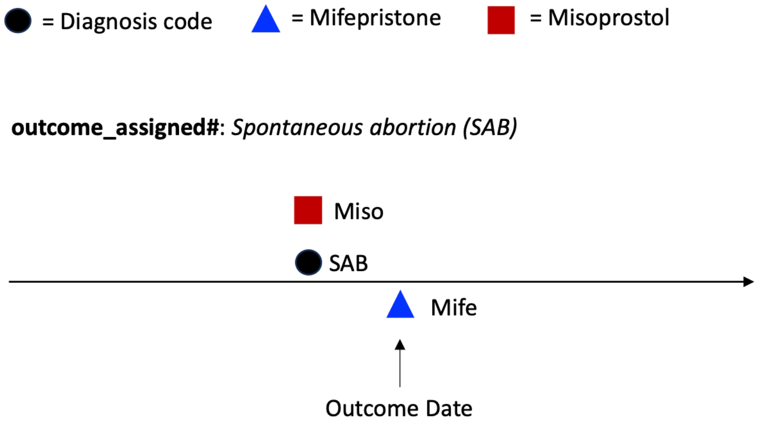

5. Otherwise, define the pregnancy outcome date as the date of the <u>first</u> claim with a *concordant* diagnosis code.

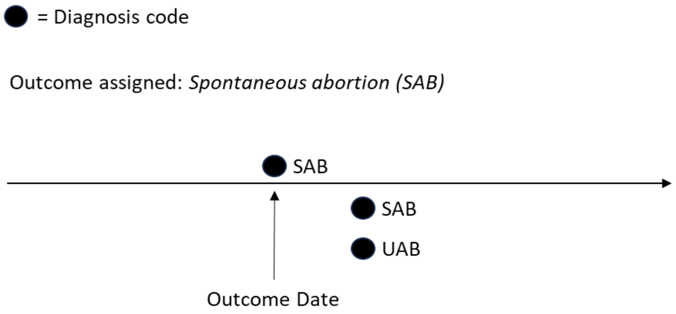

6. Otherwise, define the pregnancy outcome date as the date of the <u>first</u> claim with an abortion diagnosis code. Note: due to our secondary cleaning of abortions in Algorithms 2-4, some UABs do not have UAB diagnosis codes.

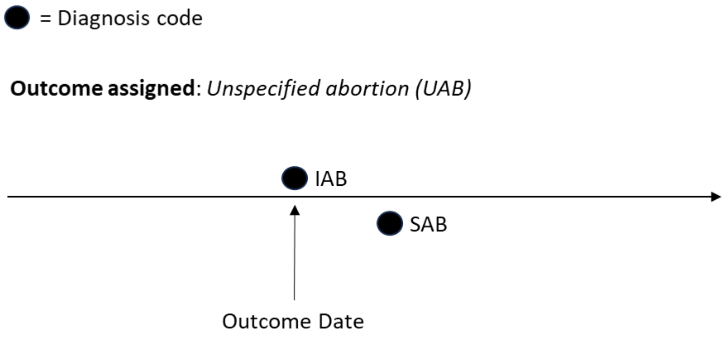

If the pregnancy outcome is an ectopic/molar outcome (EM, AEM):

1. Define the pregnancy outcome date as the date of the <u>first</u> claim with an EM or AEM procedure code.

2. Define the pregnancy outcome date as the date of the <u>first</u> claim with an EM or AEM diagnosis code.

**3 – Identify an *indexing pregnancy claim* for each person.**

*High-Level Description: In Step 3, we identify everyone’s first pregnancy claim (i.e., their first claim with ≥1 prenatal diagnosis or procedure code) – their indexing pregnancy claim. We will use an iterative process, as described in the subsequent steps to link this pregnancy claim to a pregnancy outcome or assign it as being part of a pregnancy that was lost to follow-up.*

*Generally, the next steps of this process will go as follows: from the person’s indexing pregnancy claim, we will look forward 286 days to identify any pregnancy outcome groups that occurred during this period. In Steps 4-5, we will evaluate whether those pregnancy outcome groups should be linked to the indexing pregnancy claim. Once a pregnancy episode (i.e., start and end date) is established for those indexing pregnancy claims linked to*

| | |
| --- | --- |
| *pregnancy outcome group(s), we will link all pregnancy claims between the start and end date of that pregnancy as part of the same pregnancy. Finally, we will move forward to the next pregnancy claim that could represent a new pregnancy (i.e., the new indexing pregnancy claim) and repeat this process until there are no remaining pregnancy claims that need to be linked to a pregnancy outcome group.* | |
| | For individuals with at least one pregnancy claim not yet assigned to a pregnancy, identify their <u>first</u> pregnancy claim that is not yet assigned to a pregnancy. This will be the person’s indexing pregnancy claim.<br><br>*For example, for the first pregnancy claim, we would take each person’s first pregnancy claim. However, if we had already defined 1 pregnancy for a person and were evaluating their second indexing pregnancy claim, this would be the first pregnancy claim date that is not yet linked to a pregnancy.*<br><br>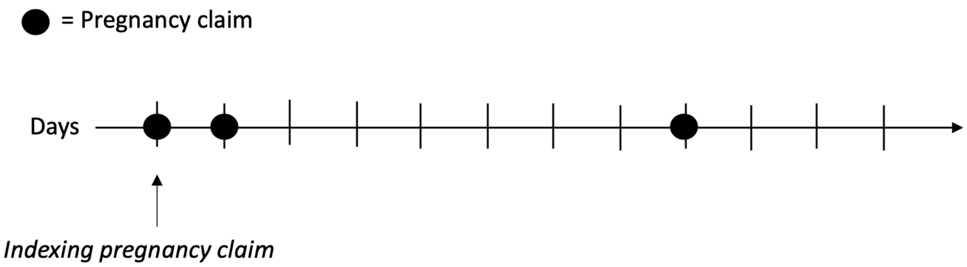<br> |
| **4 – Identify all pregnancy outcome groups (if any) that overlap with the ≤286-day period after the indexing pregnancy claim.** | |
| | For every indexing pregnancy claim, identify all pregnancy outcome groups (not yet linked with a pregnancy) that overlap with the ≤286-day period after the indexing pregnancy claim. Overlap will be determined according to the start and end dates of the pregnancy outcome groups.<br><br>*Example:*<br><br>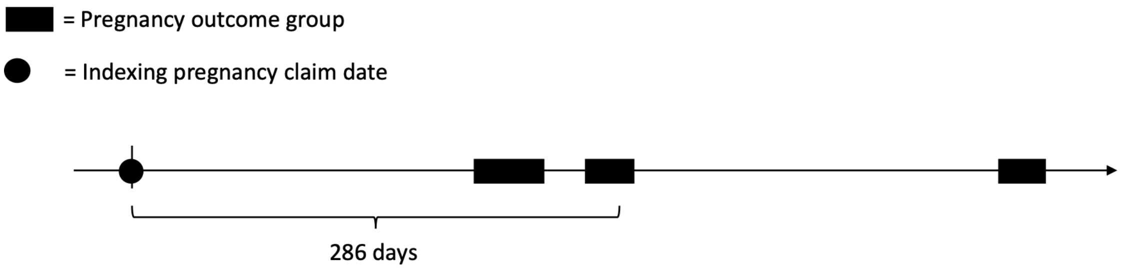<br> |
| **5a & 5b – Determine the pregnancy outcome group (if any) that defines the pregnancy outcome associated with the indexing pregnancy claim (the “outcome-assigning *pregnancy outcome group*”).** | |

<table>
<tr><td colspan="2">
High-level Description:
<ol>
<li>For those indexing pregnancy claims where no pregnancy outcome groups are identified, we will set the pregnancy claim aside to be linked to a pregnancy that was lost to follow-up.</li>
<li>For those indexing pregnancy claims linked to only 1 pregnancy outcome group, we will assume that the pregnancy outcome group is linked to the indexing pregnancy claim and set that indexing pregnancy claim aside for Step 5c.</li>
<li>For those indexing pregnancy claims linked to >1 pregnancy outcome group, we will complete a series of steps to determine which (if any) pregnancy outcome groups within that window should be linked to that indexing pregnancy claim.
<ol type="a">
<li>Compare the first two pregnancy outcome groups.
<ol type="i">
<li>If they are too far apart to be the same pregnancy, assume that only the first is linked to the indexing pregnancy claim and the second is a different pregnancy.</li>
<li>If they are sufficiently close to be the same pregnancy, roll up the two pregnancy outcome groups as the same pregnancy and evaluate those same pregnancy values against the next pregnancy outcome group within the 286-day window.</li>
</ol>
</li>
<li>Repeat this process until all pregnancy outcome groups overlapping with the 286-day window have been linked to the indexing pregnancy claim or stop once one pregnancy outcome group is set aside for linkage with a different pregnancy.</li>
</ol>
</li>
</ol>
</td></tr>
<tr><td colspan="2">5a – Determine which indexing pregnancy claims need to have pregnancy outcome groups evaluated.</td></tr>
<tr><td></td><td>Identify the first (up to) 2 pregnancy outcome groups within the 286-day window after the indexing pregnancy claim. If there are no pregnancy outcome groups overlapping with the 286-day window, then set that indexing pregnancy claim aside for later evaluation. If there is only one pregnancy outcome group overlapping with the 286-day window, skip to Step 5c.</td></tr>
<tr><td colspan="2">5b – For those indexing pregnancy claims with ≥2 pregnancy outcome groups overlapping with the 286-day window, conduct pairwise comparisons to determine which pregnancy outcome group describes the same pregnancy as the indexing pregnancy claim.</td></tr>
<tr><td>5b.1.</td><td>If the first pairwise comparison:<br><br>Identify the first two pregnancy outcome groups. Assume that the first pregnancy outcome group linked to the indexing pregnancy claim is correctly linked. Then compare the first pregnancy outcome group with the second to determine if the groups describe the same pregnancy according to the assigned pregnancy outcomes and the time between them.<br><br>Determine the number of days between two pregnancy outcome groups by counting the number of days between the <u>end date</u> of the first pregnancy outcome group and the <u>start date</u> of the second pregnancy outcome group.<br><br>Example:</td></tr>
</table>

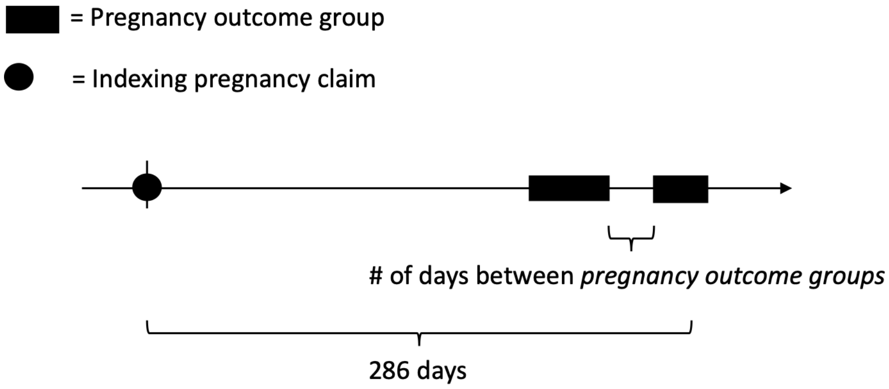

**If NOT the first pairwise comparison:**

The pregnancy outcome defined by the prior pregnancy outcome groups will already have been determined in the prior round. *For example, if this is round 2, we would have already determined the pregnancy outcome described by the first two pregnancy outcome groups.*

Determine the number of days between the new pregnancy outcome group and the pregnancy outcome described by the prior pregnancy outcome groups by counting the number of days between the <u>end</u> of the last-evaluated pregnancy outcome group and the start of the <u>new</u> pregnancy outcome group.

*Example:*

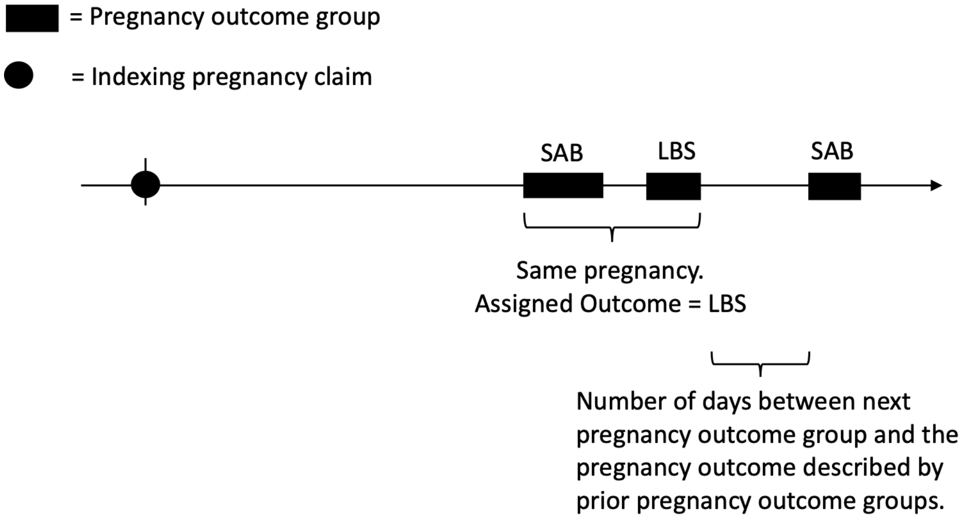

**5b.2.**

Determine if the next group occurs too soon after the prior pregnancy outcome to describe the same pregnancy using the values in **Table S1.1** and the time elapsed as calculated in Step 5b.1.

**Table S1.1.** Minimum timeframes (in days) between two pregnancy outcomes, taken from Bertoia et al. 2022.[12] If two *pregnancy outcome groups* are <u>less than (i.e., <, not ≤)</u> this distance apart, then we assume they are too close for biologic plausibility.

| | **First outcome** | | | | |
|---|---|---|---|---|---|
| **Second outcome** | **Live birth, Mixed live and stillbirth** | **Stillbirth** | **Ectopic and/or Molar** | **Any abortion** | **Uncategorized delivery** |
| **Live birth, Mixed live and stillbirth** | 168 | 168 | 154 | 140 | 168 |
| **Stillbirth** | 168 | 168 | 154 | 140 | 168 |
| **Ectopic and/or Molar** | 70 | 70 | 56 | 42 | 70 |
| **Any abortion** | 70 | 70 | 56 | 42 | 70 |
| **Uncategorized delivery** | 168 | 168 | 154 | 140 | 168 |

**If the two *pregnancy outcome groups* are not too far apart per Table S1.1:** Assume that the two pregnancy outcome groups describe the same pregnancy. Complete Step 5b.2a to determine which pregnancy outcome should be assigned to the pregnancy.

**If the two *pregnancy outcome groups* are sufficiently far apart per Table S1.1:** Assume that the two pregnancy outcome groups describe different pregnancies. Stop pairwise comparisons for the indexing prenatal encounter. Set the unlinked pregnancy outcome groups (including the newest group currently being evaluated) aside for linkage with a new indexing pregnancy claim.

**5b.2a.**

Consider those *pregnancy outcome groups* that have been linked as the same pregnancy. We must determine *which* pregnancy outcome group most likely defines the end of the pregnancy. This determination will be made based upon the data elements (i.e., diagnosis codes, procedure codes, prescription fills) in the pregnancy outcome group that align with the pregnancy outcome class assigned to that pregnancy outcome group (i.e., delivery, abortion, ectopic/molar). **We will henceforth refer to these as the data elements that align with the pregnancy outcome class.** *For example, if a pregnancy outcome group is assigned as a SAB and has a SAB diagnosis code, UAB procedure code, EM diagnosis code, and IAB diagnosis code, we would consider the SAB, UAB, and IAB codes to be the data elements that align with the pregnancy outcome class.*

> Note: If this is the first round of evaluation, consider only the first two pregnancy outcome groups. If subsequent rounds of pairwise comparisons, compare the outcome-assigning pregnancy outcome group according to prior pairwise comparisons with the pregnancy outcome group newly linked to the pregnancy.

*Example of Subsequent Round Comparisons:*

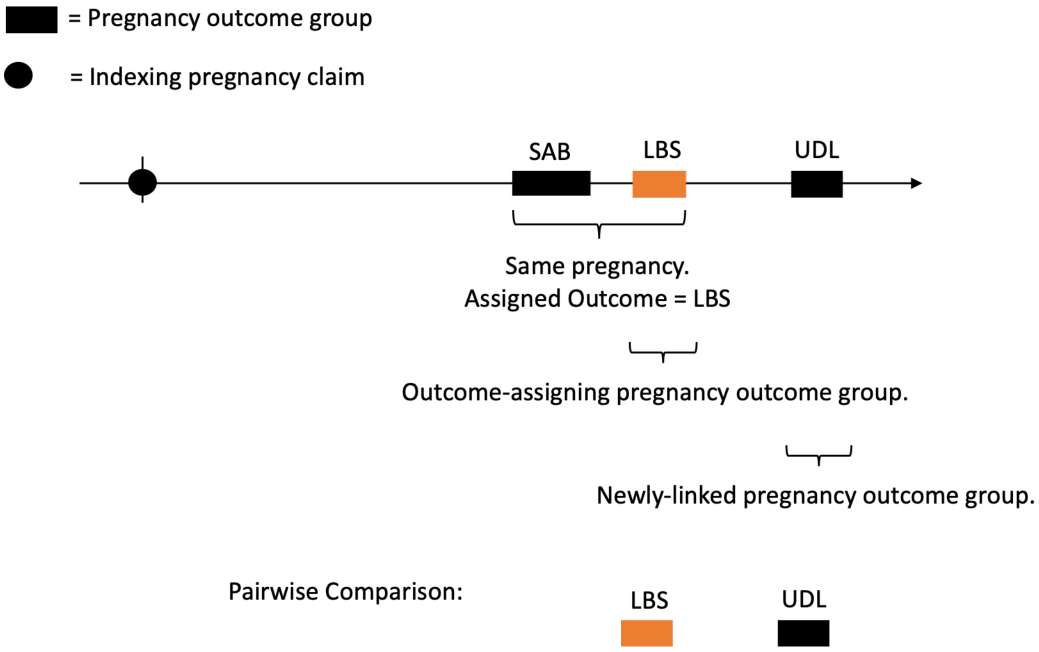

Using the diagnosis codes, procedure codes, and prescription fills that align with the pregnancy outcome class, apply Hierarchy #1 to determine which pregnancy outcome group has the highest ranked data element.

Hierarchy #1:

1. Procedure code (for delivery outcomes, prioritize inpatient procedure codes)
2. Mifepristone order (***abortion outcomes only [i.e., spontaneous abortion, induced abortion, or uncategorized abortion]***)
3. Misoprostol order (***abortion outcomes only***)
4. Diagnosis code.

If only one pregnancy outcome group has a highest-ranked data element of the two groups, then the pregnancy outcome group corresponding to that procedure code, diagnosis code, or prescription fill will be considered the outcome-assigning pregnancy outcome group for that indexing pregnancy claim.

*Example:*

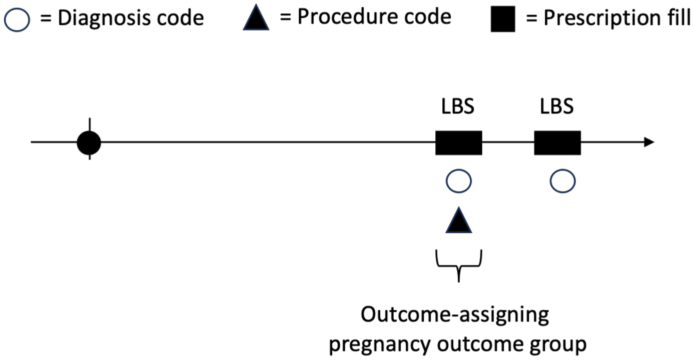

Otherwise, if the two pregnancy outcome groups have diagnosis codes, procedure codes, or prescription fills that are at the same level of Hierarchy #1, use the hierarchies below to determine which pregnancy outcome group describes the pregnancy’s outcome (i.e., the outcome-assigning pregnancy outcome group).

*1.* If both pregnancy outcome groups are deliveries defined via procedure codes with ≥1 inpatient claim, implement Hierarchy #2.

   Hierarchy #2:
   1. Live birth, Multiple
   2. Live birth, Singleton or Uncategorized
   3. Mixed live and stillbirth
   4. Stillbirth
   5. Uncategorized delivery (i.e., delivery only)

   *Example*

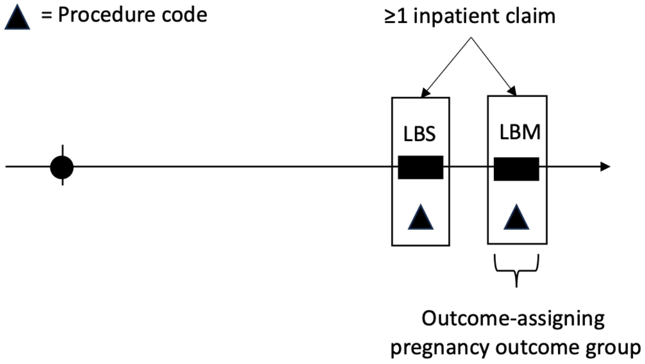

2. Else if both pregnancy outcome groups are deliveries defined via procedure codes but only one contains ≥1 inpatient claim, then conclude that the inpatient pregnancy outcome group is the outcome-assigning pregnancy outcome group.

   *Example*

   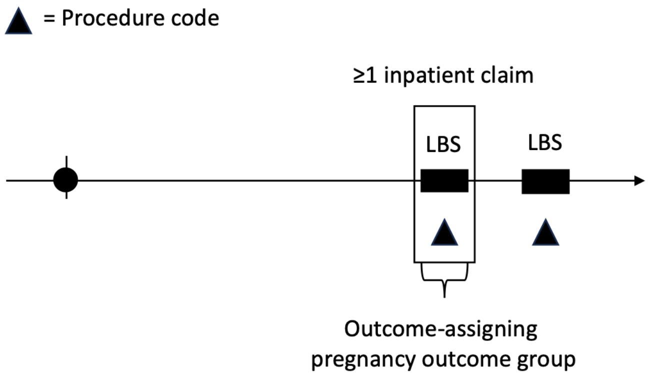

3. Else if both pregnancy outcome groups are defined via procedure codes, implement Hierarchy #3 to determine the outcome-assigning pregnancy outcome group. Of note, if the groups define the same outcome, keep the first group’s outcome date.

   Hierarchy #3:
   1. Live birth, Multiple
   2. Live birth, Singleton or Uncategorized (LBS)
   3. Mixed live and stillbirth
   4. Stillbirth
   5. Uncategorized delivery (i.e., delivery only)
   6. Spontaneous abortion (SAB)
   7. Induced abortion
   8. Unspecified abortion (UAB)
   9. Ectopic pregnancy and/or molar pregnancy
   10. Abortion, ectopic, or molar

   *Example*

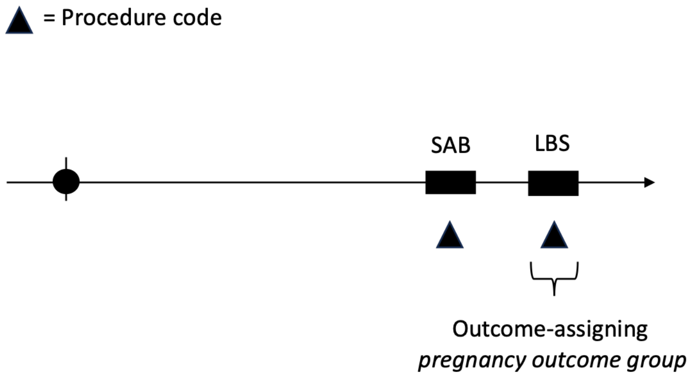

4. Else if both pregnancy outcome groups are defined via diagnosis codes**,** implement Hierarchy #4 to determine the outcome-assigning pregnancy outcome group.

   Hierarchy #4:
   1. Spontaneous abortion
   2. Induced abortion
   3. Unspecified abortion
   4. Ectopic and/or molar pregnancy
   5. Abortion, ectopic, or molar
   6. Stillbirth
   7. Live birth, Multiple
   8. Live birth, Singleton or Uncategorized
   9. Mixed live and stillbirth
   10. Uncategorized delivery (i.e., delivery only)

   *Example*

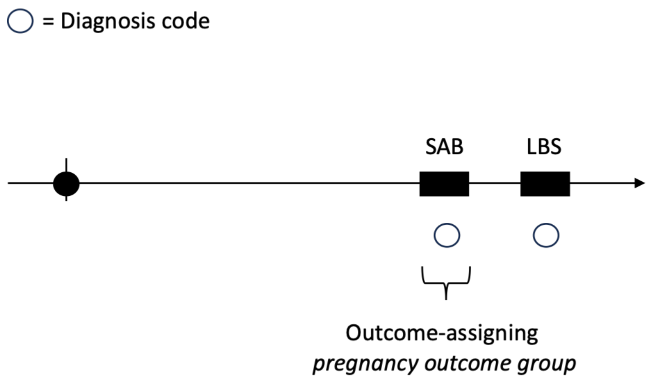

| | |
|---|---|
| | 5. Else if both pregnancy outcome groups are defined via prescription fills**,** prioritize mifepristone over misoprostol.<br><br>*Example*<br>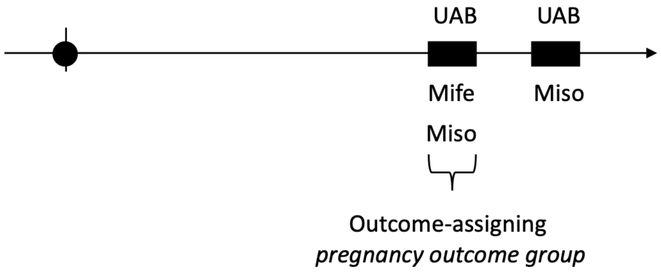<br><br><br>6. Else if both pregnancy outcome groups are defined at the same level of the hierarchies above (i.e., same pregnancy outcomes with the same code types), choose the first pregnancy outcome group as the outcome-assigning pregnancy outcome group. |
| 5b.3 | Go back to Step 5b.1 and repeat until all pregnancy outcome groups linked to the indexing pregnancy claim have been evaluated. |
| 5c – Determine if the indexing pregnancy claim occurs within the pre-specified maximum lookback period for the pregnancy outcome group identified in Steps 5a & 5b.<br><br>*High-level Description: Once the prior steps are complete, we will have an estimated pregnancy outcome for the indexing pregnancy claim. However, it is possible that the identified pregnancy outcome occurs too far after the indexing pregnancy claim to plausibly describe the same pregnancy. In that case, we will mark the pregnancy described by the indexing pregnancy claim as lost to follow-up. If the indexing pregnancy claim is not too far from the pregnancy outcome, then we will assume we have correctly estimated the pregnancy outcome for the indexing pregnancy claim.* | |
| | Determine each pregnancy’s maximum lookback date according to the pregnancy outcome using the values in **Table S1.2:** subtract the maximum lookback period from the start of the pregnancy outcome groups linked to the indexing pregnancy claim. This is the first possible date that an indexing pregnancy claim could occur and still describe the same pregnancy as the pregnancy outcome.<br><br>*Example:* |

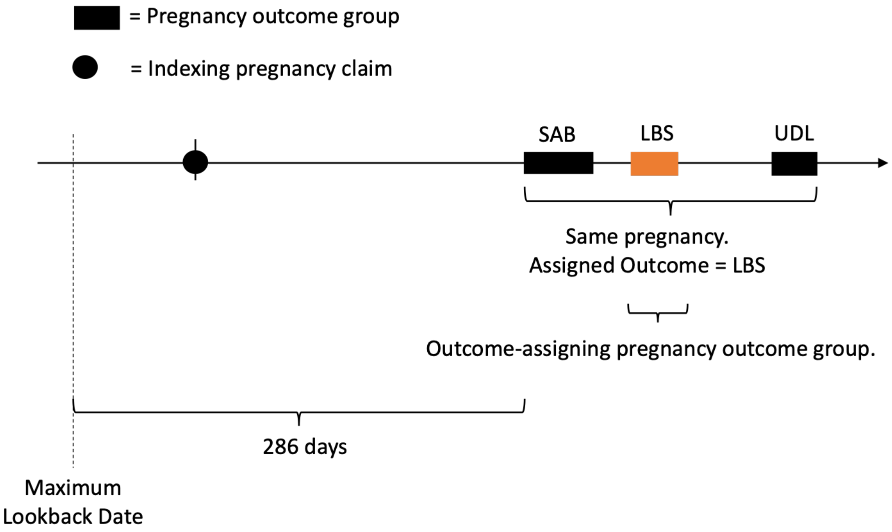

If the indexing pregnancy claim occurs on or after the maximum lookback date, assume these claims describe the same pregnancy as the indexing pregnancy claim.

If the indexing pregnancy claim occurs prior to the maximum lookback date, assume the indexing pregnancy claim describes a different pregnancy than the pregnancy outcome groups. Set the indexing pregnancy claim aside to be later evaluated for linkage with a pregnancy that was lost to follow-up. Further, set the linked pregnancy outcome groups aside to be re-evaluated for linkage with a new.

**Table S1.2**. Maximum lookback periods for each pregnancy outcome.[8]

| Pregnancy Outcome | Maximum Lookback Period |
| --- | --- |
| Live birth (Singleton and Multiple) | 286 days |
| Mixed live and stillbirth | 286 days |
| Stillbirth | 286 days |
| Ectopic or Molar pregnancy | 112 days |
| Induced abortion | 168 days |
| Spontaneous abortion | 133 days |
| Unspecified abortion, including medication-only abortions | 133 days |
| Uncategorized delivery | 286 days |

**5d – Identify the first date on which we could plausibly see an indexing pregnancy claim for a new pregnancy.**

Calculate the look forward date from which you can look for a new indexing pregnancy claim for subsequent evaluation. Calculate this as a specified number of days after the end date of the last linked pregnancy outcome group (**Table S1.3**).

**Table S1.3.** Look-forward periods to identify a later pregnancy, defined for each pregnancy outcome.[5,8,12]

| Pregnancy Outcome | Minimum Period to Look Forward for a New Pregnancy Claim |
| --- | --- |
| Live birth (Singleton and Multiple) | 28 + 14 = 42 days |
| Stillbirth | 42 days |
| Mixed live and stillbirth | 42 days |
| Uncategorized delivery | 42 days |
| Ectopic and/or molar pregnancy | 14 + 14 = 28 days |
| Elective abortion | 28 days |
| Spontaneous abortion | 28 days |
| Unspecified abortion | 28 days |
| Unknown/missing | 28 days |

**6 – Move forward to the next indexing pregnancy claim after the look forward date for a new indexing pregnancy claim and repeat Steps 3-5 to identify later pregnancies.**

**7 – Compile the information for all pregnancies identified via pregnancy claims and linked pregnancy outcome groups in the above rounds.**

*High-level Description: Once Step 6 is complete, all pregnancy claims should have been evaluated and either assigned to a pregnancy with a pregnancy outcome group or determined to be part of a pregnancy that was lost to follow-up. We must compile the information from all the rounds’ evaluations to have the final pregnancy assignments from Steps 3-6 for each pregnancy claim and pregnancy outcome group.*

All these pregnancies are complete and will next need to be assigned a Last Menstrual Period (LMP) date via Step 11.

**8 – Consider pregnancy claims that are not linked to pregnancy outcomes.**

*High-level Description: After completing Steps 3-7, all pregnancy claims that are linkable to a pregnancy outcome group will have been linked together as one pregnancy. However, there will still be pregnancy claims that are not linked to a pregnancy: we assume that these describe a pregnancy that was lost to follow-up. We apply a looping procedure where we identify someone’s first remaining pregnancy claim and link together all pregnancy claims in the ≤140 days afterwards with that claim as one pregnancy.*

Identify all those pregnancy claims that are not accounted for in the above steps (i.e., during an identified pregnancy or within the look-forward period after a pregnancy outcome).

| | |
|---|---|
| | Identify the first of these claims as the indexing pregnancy claim. Group all pregnancy claims ≤140 days after that indexing pregnancy claim as one pregnancy. Record the pregnancy outcome for that indexing pregnancy claim as “missing/unknown” and the date of the last *pregnancy claim* in that window as the date where the pregnancy was lost to follow-up. Pregnancy claims in the 28 days after the ≤140-day window will be identified as in the post-pregnancy period for that pregnancy (**Table S1.3**).<br><br>Once a pregnancy with an unknown outcome is identified, move forward 28 days, identify the next *pregnancy claim*, consider it the new *indexing pregnancy claim*, and repeat this process until all the pregnancy claims have been assigned to a pregnancy that was lost to follow-up. |
| **9 – Addressing pregnancy outcome groups without indexing pregnancy claims.**<br><br>*High-level Description: We now consider those pregnancy outcome groups that have not yet been linked to a pregnancy. These potentially represent pregnancies that can only be identified by the presence of a pregnancy outcome. This might occur, for example, if someone only requires outcome care (e.g., miscarriage in the emergency room). First, we will determine if the pregnancy outcome groups are too close to another pregnancy that has already been identified for a person based upon biological plausibility. Second, we will determine if the remaining pregnancy outcome groups (i.e., those not too close to an identified pregnancy) are too close to each other. We will implement a series of steps to identify a pregnancy based upon these pregnancy outcome groups that are too close to each other.* | |
| 9a | Consider those pregnancy outcome groups that have not yet been linked to a pregnancy and determine if the pregnancy outcome groups are too close to a pregnancy that has already been identified.<br><br>First, establish the pregnancy windows for pregnancies identified via linked indexing pregnancy claims and pregnancy outcome groups or pregnancy claims only.<br><br>For those pregnancies identified via an indexing pregnancy claim and ≥1 pregnancy outcome group, the pregnancy window will be defined via the maximum lookback period from the pregnancy outcome date and the 28 or 42 days after the pregnancy outcome date (i.e., the maximum look-forward date). |

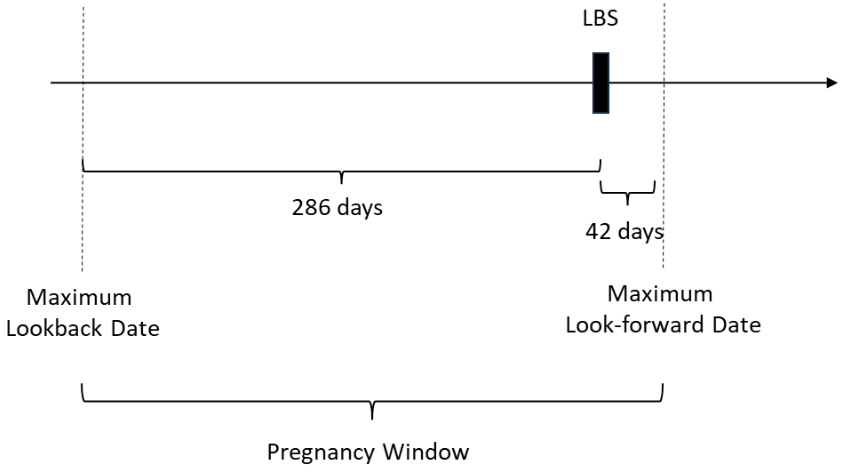

For those pregnancies identified via pregnancy claims only, the pregnancy window will be defined via the date of the $1^{st}$ pregnancy claim and the 28 days after the last *pregnancy claim* (i.e., maximum look-forward date).

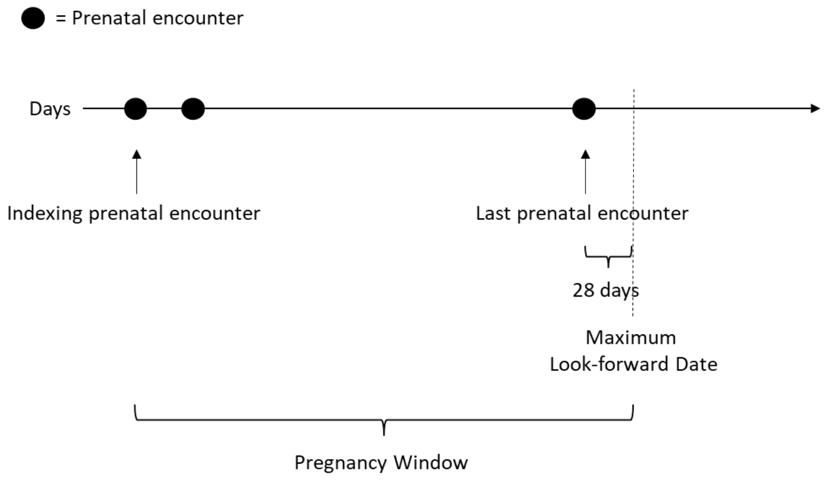

Second, determine if any of the remaining pregnancy outcome groups overlap with the pregnancy window for one of the pregnancies identified in Steps 3-8. If a *pregnancy outcome group* overlaps with an identified pregnancy, then we will assume that that pregnancy outcome group is a data entry error and remove it from subsequent evaluation.

Third, determine if the pregnancy outcome groups are too close to identified pregnancies according to the pregnancy outcome assigned to the pregnancy outcome group and the identified pregnancy. To determine the amount of time that elapsed between a pregnancy outcome group and an identified pregnancy:

1. If the pregnancy outcome group occurs prior to the identified pregnancy, calculate the time elapsed from the end date of the pregnancy outcome group and the start date of the first pregnancy outcome group included in the identified pregnancy.

   *Example:*

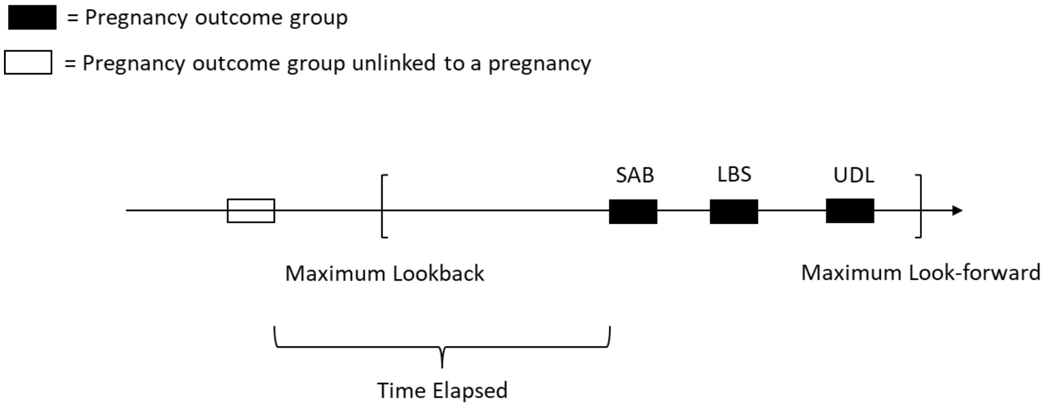

2. If the pregnancy outcome group occurs after the identified pregnancy, calculate the time elapsed from the end date of the last pregnancy outcome group in the identified pregnancy and the start date of the pregnancy outcome group being evaluated.

   *Example:*

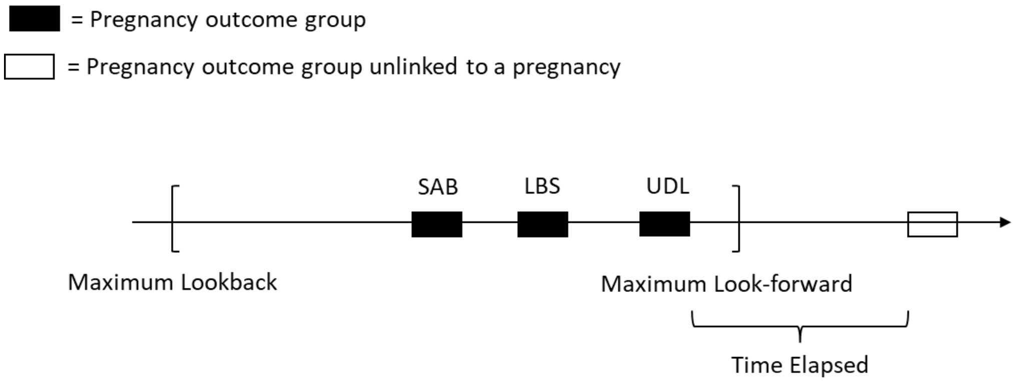

Determine if the pregnancy outcome group is too close to an identified pregnancy according to the pregnancy outcome assigned to the pregnancy outcome group, the identified pregnancy, and the minimum gestational ages outlined in **Table S1.1**. If an unlinked pregnancy outcome group is too close to an identified pregnancy, then we will assume that that pregnancy outcome group is a data entry error and remove it from subsequent evaluation. Any remaining unlinked pregnancy outcome groups that are not considered to be data entry errors will be evaluated in Step 9b.

| | |
|---|---|
| 9b | If a person has ≥2 unlinked pregnancy outcome groups, determine if these pregnancy outcome groups are too close to each other following similar steps to **Step 5**.<br><br>Consider the first two pregnancy outcome groups without pregnancy claims.<br><br>Calculate the days elapsed between the end date of the first pregnancy outcome group and the start date of the second pregnancy outcome group. Determine if these meet the minimum gestational age requirements in **Table S1.1**.<br><br>If the pregnancy outcome groups without pregnancy claims are sufficiently far apart, retain both. If the pregnancy outcome groups without pregnancy claims are too close, then implement the same procedure as **Step 5b** to determine which pregnancy outcome group to retain.<br><br>If there are >2 pregnancy outcome groups without pregnancy claims, repeat this process with the next pregnancy outcome group without pregnancy claims until all pregnancy outcome groups without pregnancy claims have been evaluated. |
| **10 – Recategorize “Abortion, ectopic, or molar” pregnancy outcomes.** | |
| | Any pregnancies defined as “Abortion, ectopic, or molar” outcomes should be recategorized as an “Unspecified abortion”. |
| **11 – Estimate the LMP for all the identified pregnancies.**<br><br>*High-level Description: All pregnancies must be assigned an estimated last menstrual period date. This is done through a series of steps. First, we prioritize gestational age codes recorded around either the pregnancy outcome date or the date that the pregnancy was lost to follow-up. Second, we calculate last menstrual periods for pregnancies with missing/unknown outcomes that don’t have gestational age codes ≤7 days prior to the date that they were lost to follow-up. Finally, we assign the last menstrual period date according to the pregnancy outcome assigned to that pregnancy.* | |
| **11a – Identify gestational age codes around the pregnancy outcome date via diagnosis and procedure codes.** | |
| 11a.1 | Consider all claims with gestational age codes ≤7 days before or after the pregnancy outcome or lost to follow-up date.[13,14] Consider only those claims with those gestational age codes assigned to one of the following code hierarchy levels:<br>1. Abortion<br>2. Extreme prematurity<br>3. Missing<br>4. Other preterm<br>5. Post-term<br>6. Prenatal care[15]<br>7. Specific gestational age<br>Of note, parent codes should not be used to assign gestational age.<br><br>Restrict to only those claims with gestational age codes during the 15-day window where PREG_OUTCOME aligns with the pregnancy outcome assigned to that pregnancy. There are 5 potential values for PREG_OUTCOME: |

| | |
| --- | --- |
| | 1. “All” (all pregnancy outcomes),<br>2. “Delivery” (delivery outcomes only [i.e., LBM, LBS, SB, MLS, and UDL]),<br>3. “Delivery, Missing” (delivery outcomes or pregnancies with missing/unknown outcomes),<br>4. “Not SAB” (pregnancies with any outcome except SAB),<br>5. “Not Delivery” (pregnancies with non-delivery or missing/unknown outcomes),<br>6. “Abortion” (all abortion outcomes [i.e., SAB, IAB, or UAB]),<br>7. “IAB, UAB” (IABs or UABs), and<br>8. “Missing” (pregnancy outcome missing/unknown).<br>*For example, if a pregnancy has a livebirth outcome, we would only consider those gestational age codes where PREG_OUTCOME equals “All”, “Delivery”, or “Delivery, Missing”.*<br><br>Calculate a LMP for each retained gestational age code as the claim date minus the gestational age (in days) assigned to that code: (pregnancy outcome date) – (# of days between the pregnancy outcome date and the date of the gestational age code’s claim)[a] – (gestational age corresponding to that code [in days]).<br><br>[a] For those pregnancies where the gestational age is recorded at an claim after the outcome date, this value will be zero. |
| 11a.2 | For those pregnancies with only 1 LMP estimate, retain that estimate for the pregnancy. |
| 11a.3 | For pregnancies with >1 LMP estimate, implement outcome-specific hierarchies based upon the gestational age codes used to calculate the LMP. Only consider those LMPs derived from gestational age codes that align with the assigned pregnancy outcome. *For example, if a delivery outcome only has a ‘Missing’ gestational age code within 7 days of the pregnancy outcome, that ‘Missing’ gestational age code should be ignored.*<br><br>*Specific steps described in Steps 11a.3x below.*<br><br>Hierarchy for Delivery:<br>1. Specific gestational age<br>2. Extreme prematurity<br>3. Other preterm codes, post-term codes<br><br>Abortion Outcomes:<br>1. Specific gestational age<br>2. Abortion<br><br>Ectopic/Molar Outcomes:<br>1. Specific gestational age<br>2. Extreme prematurity<br>3. Other preterm codes |

| | |
| --- | --- |
| | Missing/Unknown Outcomes<br>1. Specific gestational age<br>2. Extreme prematurity<br>3. Other preterm codes, post-term codes<br>4. Missing |
| 11a.3a | Consider those pregnancies with only 1 LMP with ≥1 gestational age code at the highest level of the hierarchies. Retain the LMP associated with that highest code. |
| 11a.3b | Consider those pregnancies with >1 LMP that have ≥1 gestational age code of the same highest ranking using the hierarchies. Retain the earliest LMP as the LMP for the pregnancy. |
| **11b – Calculate gestational age for pregnancies with missing/unknown outcomes and no gestational age codes ≤7 days prior to being lost to follow-up.** | |
| 11b.1 | Consider *all* their pregnancy claims grouped together as one pregnancy episode (i.e., from the indexing pregnancy claim through the lost to follow-up date). Restrict to claims with gestational age codes (excluding parent codes) in one of the Missing hierarchy categories [i.e., specific gestational age, extreme prematurity, other preterm codes, post-term codes, missing]). |
| 11b.2 | Assign an LMP to each of these gestational age codes using the same procedure as Step 11a.1.<br><br>Use the hierarchy from Step 11b.3 to prioritize the LMPs calculated:<br><br>Missing/Unknown Outcomes<br>1. Specific gestational age<br>2. Extreme prematurity<br>3. Other preterm codes, post-term codes<br>4. Missing<br><br>If there is only 1 LMP or only 1 LMP with ≥1 gestational age code at the highest hierarchy level, retain that LMP.<br><br>If there are >1 LMPs with ≥1 gestational age code at the same hierarchy level, retain the earliest LMP. |
| 11b.3 | Restrict to those pregnancies with unknown/missing outcomes that still do not have an assigned LMP. Subset to those pregnancy claims during the pregnancy window (i.e., from the indexing prenatal date to the LTFU date) that have a gestational age code with a CODE_HIERARCHY value of “Prenatal care.”<br><br>Identify the *first* occurrence of *each* prenatal screening test.[16] |

| | |
|---|---|
| 11b.4 | Among pregnancies with only 1 prenatal screening test, consider only the first instance of that test after the indexing pregnancy claim. Among those pregnancies with multiple, different screening tests, implement the hierarchy according to the ZHU_HIERARCHY column in the ‘GEST_AGE’ sheet of the “Delivery_GA_PregMarker_Codes_forGitHub.xlsx” file on GitHub to determine which claim/test should be used to define gestational age at a claim**.**<br><br>Assign the LMP for the pregnancy as: (claim date for the first occurrence of the highest order screening test) **–** (gestational age [in days] associated with the gestational age code for that test). |

**11c – Assign LMPs according to the pregnancy outcome**.

For those pregnancies that still do not have an assigned LMP, assign their LMP based upon their pregnancy outcome by subtracting the estimated gestational length from the outcome date (**Table S1.4**).

**Table S1.4.** Gestational age estimates based upon pregnancy outcomes.[12]

| Pregnancy Outcome | Pregnancy Duration Prior to Outcome |
|---|---|
| Live birth, Singleton | 273 days (39 weeks) |
| Live birth, Multiples | 252 days (36 weeks) |
| Stillbirth | 196 days (28 weeks) |
| Mixed live and stillbirth | 273 days (39 weeks) |
| Ectopic, Molar, or Ectopic and Molar (Undefined) pregnancy | 56 days (8 weeks) |
| Elective abortion | 70 days (10 weeks) |
| Spontaneous abortion | 70 days (10 weeks) |
| Unspecified abortion | 70 days (10 weeks) |
| Uncategorized delivery | 273 days (39 weeks) |

For those pregnancies with missing/unknown outcomes, assign the LMP by assuming that the pregnancy was 9 weeks’ 0 days’ gestation at the indexing pregnancy claim. This is the estimated average gestational age at prenatal care initiation in the U.S.[17]

**12 – Revise or drop pregnancies that overlap or are too close for biologic plausibility.**

*High-level Description: Despite the efforts to identify plausible pregnancies, some may still have dates that don’t make sense since LMPs are assigned after the pregnancies are identified. We deal with these issues in the steps below.*

| | |
|---|---|
| 12a | We identified pregnancies with indexing pregnancy claim dates prior to the pregnancy outcome. We set the indexing pregnancy claim date as missing. |
| *We then considered those pregnancies with unobserved/unknown outcomes that had gestational lengths beyond biologic plausibility.* | |
| 12b | We identified pregnancies with unknown outcomes and gestational lengths (i.e., the time between the date the pregnancy was lost to follow-up and the estimated LMP) >307 days. We redefined these pregnancies’ LMPs using the steps below. |
| 12b.1 | For those without any gestational age codes, we reassigned their LMP as 4 weeks (28 days) prior to their indexing pregnancy claim. |
| 12b.2 | For those pregnancies with gestational age codes, we redefined their LMPs using the minimum gestational age associated with each code. For this step, we ignored prenatal care procedures. For first trimester codes, we assumed a minimum gestational age of 28 days. |
| 12b.3 | For pregnancies from Step 12b.2 that still had gestational lengths >307 days after redefining their LMP, we assigned their LMP as the latest LMP date suggested by the algorithm. |
| 12b.4 | For pregnancies from Step 12b.3 that still had gestational lengths >307 days after redefining their LMP, we redefined their LMP according to the presence of ‘Specific Gestational Age’ (e.g., Z3A) codes.<br><br>For those without ‘Specific Gestational Age’ codes, we assigned their LMP as 28 days prior to their indexing pregnancy claim.<br><br>For those with ‘Specific Gestational Age’ codes, we assumed that their LMP from Step 12b.2 was correct. We revised the indexing pregnancy claim as the date of the first claim after the revised LMP. |
| *We then considered those pregnancies with indexing pregnancy claims prior to 4 weeks’ (28 days’) gestation. This excluded pregnancies without indexing pregnancy claims. Something was clearly incorrectly estimated for these pregnancies. This could have happened because (1) we incorrectly identified a prenatal encounter or (2) the LMP estimated for the pregnancy was incorrect.* | |
| 12c | We identified those pregnancies with indexing pregnancy claims prior to 4 weeks’ (28 days’) gestation. We assumed that pregnancy claims should not occur prior to this gestational age and revised dates accordingly. This too-early indexing pregnancy claim could have occurred because (1) we incorrectly identified a pregnancy claim or (2) the estimated LMP was incorrect. |
| 12c.1 | Some pregnancies ended up in this sample because they had an observed outcome but no gestational age information: their LMPs were assigned based upon the average gestational length of a pregnancy with their assigned outcome. For these pregnancies, we revised their gestational age at the outcome date to be longer than that originally assumed.<br><br>• Ectopic or molar: 90 ($12^6$ weeks)[18]<br>• Induced abortion: 90 ($12^6$ weeks)<br>• Multiple live birth: 301 (43 weeks)<br>• Livebirth singleton: 301 (43 weeks)<br>• Spontaneous abortion: 90 ($12^6$ weeks)<br>• Stillbirth: 301 (43 weeks)<br>• Unspecified abortion: 90 ($12^6$ weeks)<br>• Uncategorized delivery: 301 (43 weeks) |

| | |
|---|---|
| 12c.1.1 | For those pregnancies with observed outcomes and indexing pregnancy claims still prior to 28 days’ gestation after 12c.1, we revised the index date for those pregnancies as the first claim with evidence of ongoing pregnancy ≥28 days’ gestation a based on the original LMP. Some pregnancies no longer had indexing pregnancy claims after this revision. |
| 12c.2 | For those pregnancies with gestational age codes, we repeated the algorithm to assign the LMP by assuming the maximum gestational age represented by each gestational age code. |
| 12c.2.1 | Pregnancies that now have gestational lengths >307 days will be assigned an LMP by assuming the pregnancy was 28 days’ gestation at their indexing pregnancy claim.*<br><br>* This claim date includes the revised indexing pregnancy claim date after applying the steps from 12b. |
| 12c.2.1.1 | Pregnancies with a revised indexing pregnancy claim on or after 28 days’ gestation will be assumed finalized. |
| 12c.2.1.2 | For pregnancies that still have an indexing pregnancy claim prior to 28 days’ gestation will instead be assigned their minimum LMP according to the revised gestational age algorithm (i.e., step 12c.2). If the pregnancy’s index date now occurs on or prior to 28 days’ gestation, we will assume that LMP is correct. |
| 12c.3 | Those pregnancies that continued to have the indexing pregnancy claim prior to 28 days’ gestation, we stratified the pregnancies according to the presence of ‘Specific gestational age’ codes over the pregnancy (i.e., all claims with gestational age codes between the indexing claim date and the pregnancy outcome or lost to follow-up date). |
| 12c.3.1 | For those pregnancies without ‘Specific gestational age’ codes, we assigned their LMP by assuming the gestational age at their indexing pregnancy claim was 28 days’ gestation. |
| 12c.3.2 | For those pregnancies with ‘Specific gestational age’ codes, we assumed that the LMP derived from the algorithm using the maximum gestational ages (i.e., step 12c.2) was correct and revised the indexing prenatal date. Specifically, we assigned the indexing prenatal date as the date of the first pregnancy claim on or after 28 days gestation.<br><br>If no claim fell within this window, we assumed that the pregnancy did not have an indexing pregnancy claim. |
| *Third, we considered those pregnancies that overlapped or were too close for biologic plausibility according to their estimated LMP and outcome or lost to follow-up date.*<br><br>*Pregnancies could overlap or be too close because: (1) ≥1 of the pregnancies was assigned an incorrect LMP, (2) ≥1 of the pregnancies was identified incorrectly as a pregnancy, or (3) the outcome date is wrong.*<br><br>*Pregnancies were defined as too close for biologic plausibility according to either (1) their outcome dates or (2) the number of days that elapsed between the first pregnancy’s outcome and the second pregnancy’s LMP.*<br><br>*We defined minimum timeframes (in days) between two pregnancy outcomes, using the same approach as Bertoia et al. 2022 (**Table S1.1**).[12] If two pregnancy outcome groups are less than this distance apart, then we assumed that they were too close for biologic plausibility. We defined the minimum time period between a first pregnancy’s outcome and a second pregnancy’s LMP using **Table S1.3.** The “Pregnancy Outcome” column refers to the outcome of the first pregnancy.* | |

| | |
| --- | --- |
| 12d | We identified the first two pregnancies from a series of overlapping or too close pregnancies using the estimated LMP. Series refers to the fact that more than 2 may have been found to be overlapping or too close. For example, if the first overlapped with the second and the second overlapped with the third, then this would be ONE series of overlapping pregnancies.<br><br>If the first and second pregnancies are too close for biologic plausibility but are deliveries that (1) do not overlap, (2) have already been evaluated, and (3) have outcomes sufficiently far apart for biologic plausibility, then we move to the second and third and so on until at least one pregnancy hasn’t been evaluated. If none of the pregnancies met that criterion, then we ignored that series of pregnancies. |
| 12d.1 | If both pregnancies were deliveries, then evaluate whether the outcome dates are sufficiently far apart for biologic plausibility: ≥168 days (**Table S1.1**). |
| 12d.1.1 | If the outcomes are sufficiently far apart for biologic plausibility and overlap: Revise the LMP of the second such that it occurs 1 day after the outcome of the first pregnancy.[15] Revise the indexing pregnancy claim date as the first pregnancy claim on or after 28 days of gestation according to the revised LMP.<br><br>If the outcomes are sufficiently far apart for biologic plausibility but do not overlap: Do not revise the LMP of indexing pregnancy claim date for the second pregnancy.<br><br>If the outcomes are not sufficiently far apart for biologic plausibility: Continue to Step 12d.2. |
| 12d.2 | Implement the below steps/hierarchies to determine which pregnancy should be retained from the pair being evaluated.<br><br>If only one pregnancy has an outcome defined by a procedure code: Retain that pregnancy.<br><br>Else if both pregnancies have outcomes defined by procedure codes: Implement an outcome based hierarchy (categorized delivery [live birth, stillbirth] > uncategorized delivery > spontaneous abortion > induced abortion > unspecified abortion > ectopic or molar). If both pregnancies are at the same level of the hierarchy, then prioritize the pregnancy with ≥1 ‘Specific gestational age’ code. If both or neither have ‘Specific gestational age’ codes, then retain the first based upon LMP.<br><br>Else if only one pregnancy has a ‘Specific gestational age’ code: Retain that pregnancy.<br><br>Else if at least one pregnancy is a delivery defined via a diagnosis code: If only one pregnancy is a delivery defined via a diagnosis code, retain that pregnancy. If both pregnancies are deliveries, implement a hierarchy based on delivery type (live birth > stillbirth or mixed live and stillbirth > uncategorized delivery). If both deliveries are at the same level of the hierarchy, then prioritize the pregnancy with ≥1 ‘Specific gestational age’ code. If both or neither have ‘Specific gestational age’ codes, then retain the first based upon LMP.<br><br>Else if at least one pregnancy is an abortion defined via a prescription fill for misoprostol or mifepristone: If only one pregnancy is an abortion defined via a prescription fill, then retain that pregnancy. If both pregnancies meet that criterion, then implement a hierarchy based on outcome type (spontaneous abortion > induced abortion > unspecified abortion). If both pregnancies are at the same level of the hierarchy, then prioritize the pregnancy with ≥1 ‘Specific gestational age’ code. If both or neither have ‘Specific gestational age’ codes, then retain the first based upon LMP. |

| | |
|---|---|
| | <u>Else if at least one pregnancy is defined via diagnosis codes</u>: If only one pregnancy is defined via diagnosis codes, then retain that pregnancy. If both pregnancies are defined via diagnosis codes, then implement a hierarchy based on outcome type (spontaneous abortion > induced abortion > unspecified abortion > ectopic or molar). If both pregnancies are at the same level of the hierarchy, then prioritize the pregnancy with ≥1 ‘Specific gestational age’ code. If both or neither have ‘Specific gestational age’ codes, then retain the first based upon LMP.<br><br><u>Else if both pregnancies have unknown/unobserved outcomes:</u> Prioritize the pregnancy with ≥1 ‘Specific gestational age’ code. If both or neither have ‘Specific gestational age’ codes, then retain the first based upon LMP. |
| 12d.3 | Assume that the pregnancy outcome, outcome date, and LMP for the retained pregnancy(ies) from Step 12d.2 are correct. Revise the indexing pregnancy claim date as the first claim that occurs on or after 28 days’ gestation. |
| 12d.4 | Re-run the gestational age algorithm on those retained pregnancies, excluding those that were revised because they were 2 deliveries that were plausibly far apart, using gestational age codes that occurred between the revised indexing prenatal encounter date and 7 days after the pregnancy end date. |
| 12d.5 | Re-run the data cleaning steps for pregnancies that are too long (i.e., steps 12b.x) or have an indexing prenatal encounter prior to 28 days’ gestation (i.e., steps 12c.x), excluding those that were revised because they were 2 deliveries that were plausibly far apart. |
| 12d.6 | Join the remaining pregnancies for the person with those retained pregnancies. Repeat steps 12d through 12d.5 until all pregnancies have been evaluated. |
| 12e | Finally, after applying steps 12a-12d.x, start and end dates of pregnancies may have shifted such that more claims with evidence of ongoing pregnancy occur between 28 days’ gestation and the outcome or lost to follow-up date. Create a new variable that’s a revised indexing pregnancy claim date, which represents the date of the first claim with evidence of ongoing pregnancy between 28 days’ gestation (using the revised LMP) and the outcome or lost to follow-up date. |

**Table S2.** Detailed tabular description of the retrospective approach used to identify pregnancies from MarketScan claims data.

| Step | Details |
| --- | --- |
| **0: Create SAS data files with reference code lists.** | Create data files in SAS containing reference lists for delivery, gestational age and pregnancy marker codes. |
| **1: Identify all possible end of pregnancy (EOP) codes** | 1. Pull all instances of codes from all inpatient (using admission file, not services) and outpatient records for females age 12-55<br><br>2. Create a dataset with one line per code/date with following variables:<br>i. Enrolid<br>ii. efmaid<br>iii. age (age at code date)<br>iv. svcdate (date of EOP code)<br>v. setting (=’O’ for outpatient, =’I’ for inpatient<br>vi. code (EOP code)<br>vii. codecat (code type, e.g., ICD9PCS, CPT, etc)<br>viii. prin_dx (whether code was the principal diagnosis in an inpatient visit) (1=yes/0=no)<br>ix. alg (EOP code outcome type, from code list)<br>x. A (indicator for whether code is a gestational age code, from code list) (1=yes/0=no)<br>xi. Prioritygroup1 (indicator for GA algorithm, from code list)<br>xii. Prioritygroup2 (indicator for GA algorithm, from code list)<br>xiii. Priority (ranking for GA algorithm, from code list)<br>xiv. Duration (GA in days, from code list)<br>xv. LB (indicator for whether GA code applies to LB outcomes, 1=yes/0=no)<br>xvi. SB (indicator for whether GA code applies to SB outcomes, 1=yes/0=no)<br>xvii. LBSB (indicator for whether GA code applies to LBSB outcomes, 1=yes/0=no)<br>xviii. SAB (indicator for whether GA code applies to SAB outcomes, 1=yes/0=no)<br>xix. IAB (indicator for whether GA code applies to IAB outcomes, 1=yes/0=no)<br>xx. ABN (indicator for whether GA code applies to ABN outcomes, 1=yes/0=no) |
| **2: Identify all infants** | 1. Identify all entries in the enrollment files with age=0 and non-missing enrolid<br>i. Identify the IDs for everyone that was enrolled in MarketScan during at least 1 monthly enrollment period while age 0 (i.e., age = 0).<br>ii. Grab all monthly enrollment periods for these individuals.<br>2. Identify first period of continuous enrollment starting in age 0<br>i. Create variables for start and end date of enrollment<br>ii. An enrollment gap of greater than 31 days to indicate a new enrollment segment |

3. Pull all inpatient and outpatient claims to identify the date of the infant’s first claim
   i. Use the EOP code lists to create a flag for whether an infant has a code for LB, LBSB or UNK on the first date with $\geq 1$ claim

4. Estimate the month of birth using the enrollment files
   i. Sort enrollment file by ENROLID and monthly enrollment start date (DTSTART).
   ii. General rules:
      1. Year of birth used for DOB_MIN and DOB_MAX is always equal to DOBYR from source files
      2. Consider leap years when assigning MAX_DOB
   iii. Create the following new fields:
      1. ENRSEG (flag): First enrollment segment – Ordering of monthly enrollment period (first to last) with an increase in 1 for each next month.
      2. AGESEG (flag): Sort by monthly enrollment period (first to last) and assign a flag for each age change (e.g. when age changes from 0 to 1)
      3. CESEG (flag): Each gap in continuous eligibility greater than 31 days – Increasing count for each new continuous enrollment period (i.e., the same value for each month within a continuous enrollment period).
      4. ENRSEG_N: Sum all enrollment months grouped by ENROLID
      5. AGESEG_N: Count in sequence enrollment months grouped by ENROLID and AGE

   iv. Consider all enrollment segments identified above. Set date-of-birth (DOB) min and max following the criteria below, in order:
      1. **Logic Group 1** - These infants have enrollment start on any day but the first of the month. This has a high match rate to delivery dates.
         a. If, at the start of enrollment (i.e., first month of enrollment), age=0 (required), enrollment starts on any day of the month except for the 1st, and the year at the start of enrollment is equal to DOBYR, then set to LOGICGROUP=1.
         b. Set DOB_MIN to the first of the month when enrollment starts
         c. Set DOB_MAX to the last of the month when enrollment starts
         d. E.g., if DTSTART = 3/6/2000 then DOB_MIN=3/1/2000 and DOB_MAX=3/31/2000
      2. **Logic Group 2 –** In this scenario, we assume enrollment is starting on the first of the month in which they were born.
         a. If age=0 in the $1^{st}$ (required) and $13^{th}$ month of the first continuous enrollment segment, set to LOGICGROUP=2
         b. Set DOB_MIN to the first day of the $1^{st}$ month
         c. Set DOB_MAX to the last day of the $1^{st}$ month
         d. E.g., if DTSTART on the $1^{st}$ month is 3/1/2000 and DTSTART on the $13^{th}$ month = 3/1/2001 and AGE=0 for both the $1^{st}$ and the $13^{th}$ month, then DOB_MIN=3/1/2000 and DOB_MAX=3/31/2000
      3. **Logic Group 3** - In this scenario, we assume enrollment is starting on the first of the month following birth (e.g., dob=2/29/2000 and enrollment start=3/1/2000)
         a. if age=0 in the $1^{st}$ and $12^{th}$ month of continuous enrollment, and age=1 in the $13^{th}$ month of the same continuous enrollment period, set to LOGICGROUP=3
         b. Set month and day of DOB_MIN to the first of the month prior to the first month of enrollment and set year to DOBYR from the source file

      c. Set month and day of DOB_MAX to the last day of the month prior to the first month of enrollment and set year to DOBYR from the source file
      d. E.g., if DTSTART on the $1^{st}$ month is 3/1/2000 and DTSTART on the $12^{th}$ month = 2/1/2001 and AGE=0 for both the $1^{st}$ and the $12^{th}$ month, then DOB_MIN=2/1/2000 and DOB_MAX=2/29/2000

   4. **Logic Group 4** - In this scenario, we are looking for at least two full age-years (i.e., a span where the age is the same for 12 continuous months) with the same start and end dates.
      a. Flag the last record of each continuous age segment. Explicitly, collect every instance across the enrollment file.
      b. If that flag occurs on the $12^{th}$ month of an age-year, keep that record.
      c. Set month and day of DOB_MIN to the first day of the $12^{th}$ month and set year to DOBYR from the source file
      d. Set month and day of DOB_MAX to the last day of the $12^{th}$ month and set year to DOBYR from the source file
      e. Keep records where there are at least two continuous age segment records with matching dates for each ENROLID. As such, take the following steps:
         i. Split file into those with one full-year segment and those with at least two full-year segments. Delete those with one full year segment, as they will be evaluated in subsequent logic groups. Move those with at least two full-year segments (DUP1) to be evaluated in the next step.
         ii. Split (DUP1) file into those with matching dates and those with non-matching dates. Retain those with matching dates (SINGLES2) and move those with non-matching dates (DUP2) to the next step.
         iii. Remove all end-of-year terms (i.e., month=12) from file (DUP2), then split (DUP2) file into those with matching dates and those with non-matching dates. Retain those with matching dates (SINGLES3) and move those with non-matching dates (DUP3) to the next step.
         iv. From file (DUP3), retain record with max month for each ENROLID (SINGLES4).
         v. Join and dedup files: SINGLES2, SINGLES3, and SINGLES4.

   5. **Logic Group 5** - In this scenario, we are looking for at least 1 full age-year (i.e., a span where the age is the same for 12 months). This logic is the same as for Logic Group 4 but does not require more than one record for an ENROLID.
      a. Flag the last record of each age segment among the continuous enrollment periods identified.
      b. If that flag occurs on the $12^{th}$ month of an age-year, keep that record.
      c. Set month and day of DOB_MIN to the first of the $12^{th}$ month and set year to DOBYR from the source file.
      d. Set month and day of DOB_MAX to the last day of the $12^{th}$ month and set year to DOBYR from the source file.
      e. Retain an individual’s record only if they have 1 DOB_MIN and 1 DOB_MAX estimate.

   6. **Logic Group 0 –** These infants do not have enough data to determine a month-of-birth.
      a. Set all records that have not been assigned a logic group equal to LOGICGROUP=0.
      b. Set DOB_MIN and DOB_MAX to ‘.’

5. Create a dataset with the following variables:
   i. Enrolid
   ii. Ce_start (start date of first continuous enrollment period)
   iii. Ce_end (end date of first continuous enrollment period)
   iv. Svcdate (date of first claim in infant record)
   v. Pgclaim (indicator for whether first claim is a pregnancy-related code, including outcome, gestational age, or pregnancy marker code)

| | |
|---|---|
| | vi. Delclaim (indicator for whether first claim is a delivery-related code, including alg = LB, LBSB, or UNK)<br>vii. DOB_MIN (minimum estimate of DOB)<br>viii. DOB_MAX (maximum estimate of DOB) |
| **3: Identify pregnancy episodes** | 1. Deduplicate EOP codes by date, regardless of setting (delete outpatient version if the same code appears on the same day in inpatient records)<br>2. Group together EOP codes that occur within 30-day windows<br>a. Identify the first EOP code in the record.<br>b. Identify all EOP codes that occur within 30 days of the first EOP code.<br>c. Restart 30-day window with first EOP code that occurs outside of the 30-day window.<br>d. Create a new ID variable that identifies the maternal ID and the episode number.<br>3. Assign the estimated EOP date<br>a. Select the first date within each episode that is not defined by a principal code only<br>b. If the episode dates are only defined by principal codes, select the first date among these principal codes<br>c. Create a flag indicating whether the EOP date was determined using principal codes only<br>4. Output dataset should have one line per code in each episode (do not collapse by episode yet) |
| **4: Link pregnancy episodes to infants** | 1. Merge the infant records with the pregnancy episode records by efamid and calendar year<br>a. Min and max calendar years are defined based on min and max estimate DOB; link to either the min or max year<br>2. Create flags for different infant match criteria:<br>a. Flag1: infant first claim date is the same as the code date<br>i. Code date is used instead of estimated EOP date because if the infant first claim date exactly matches an EOP code date, it is likely to be the true delivery date (which may be different from the estimated EOP date for the episode)<br>b. Flag2: the estimated EOP date is between (or on) the infant min and max DOB<br>c. Flag3: infant first claim date is between one day prior to the estimated EOP date to 30 days after the estimated EOP_date<br>3. Collapse to one line per linked pregnancy/infant<br>a. Delete lines with all flags=0<br>b. Set the EOP date to the infant first claim date if flag1=1. Otherwise, keep the estimated EOP date from the episode.<br>4. Apply criteria for keeping best infant linkage<br>a. Keep preg/infant link if flag1=1 (if infant first claim date = an EOP code date)<br>i. Assign infkeep=1<br>b. Next, keep preg/infant link if flag2=1 and flag3=1 (estimated EOP date is between min and max infant DOB, AND infant first claim date is between 1 day prior and 30 days after estimated EOP date)<br>i. Assign infkeep=2<br>c. Next, keep preg/inf link if flag2=1 (estimated EOP date is between min and max infant DOB)<br>i. Assign infkeep=3<br>d. Next, keep preg/inf link if flag3=1 (infant first claim date is between 1 day prior and 30 days after estimated EOP date)<br>i. Assign infkeep=4 |

5. Apply linkage rules for infants who link to more than one pregnancy
    a. Count the number of linked pregnancies and mothers to each infant
    b. If an infant links to multiple pregnancies of the same mother, keep the preg/inf link with the lowest value of infkeep
        i. Delete infant information but keep pregnancy for other preg/inf links (these pregnancies will be cleaned up in later stages)
    c. If an infant links to multiple mothers, delete all linked pregnancies
        i. These are likely to be duplicate records of the same mother, and we cannot tell which is more accurate, so delete all pregnancies
        ii. Sometimes these instances appear to be 2 different women (very different ages) with the same efamid id and close delivery dates. We could keep the preg/inf link with the lowest value of infkeep in these cases, but it would require additional rules (e.g., when are 2 mother records deemed likely different people?)
    d. Create dataset with all EOP codes in all pregnancy episodes, including final preg/inf linkages
    e. Classify EOP type
        i. Create indicators for each EOP type based on the value of ALG for each EOP in the episode
            1. E.g. if alg=’LB’ then eop_lb=1
        ii. Collapse to one line per episode
            1. Keep the earliest EOP date. There will only be one EOP date per episode for nearly all episodes. However, when multiple infants link to a single pregnancy, those infants may have different EOP dates because the EOP date was set using the infant first claim date. Therefore, we take the earliest EOP date in these scenarios.
            2. Sum over the EOP type indicators to get the count of codes for each type
        iii. Use the MacDonald hierarchy to assign EOP type (“outcome”). See Table.
        iv. Drop episodes with no assigned EOP type or assigned as ectopic
    f. Remove pregnancy episodes with EOP dates that are close in time to other EOP dates
        i. For live births, stillbirths, and mixed births, flag pregnancy EOP dates that occur within 211 days after the previous EOP date
        ii. For miscarriages, induced abortions, and unknown abortions, flag pregnancy EOP dates that occur within 61 days after the previous EOP date
        iii. After identifying “close” pregnancies, prioritize choosing the pregnancy to keep in the following order: (1) infant linkage, (2) live birth, (3) mixed birth, (4) stillbirth, (5) spontaneous abortion (miscarriage), (6) induced abortion, (7) unknown abortion
            1. If both “close” pregnancies have the same prioritization, keep the earliest occurring pregnancy that is not defined only based on principal diagnosis codes (prin_code=0) and has the largest number of distinct EOP codes in the episode (num_code)
        iv. After deleting the “close” pregnancy not chosen for prioritization, loop through steps i-iii multiple times until no “close” pregnancies are identified. This is the final pregnancy cohort.

**Table. Hierarchy for assigning EOP outcome type, from MacDonald 2019**

| Final Pregnancy Type | Evidence #1 | Evidence #2 | Other Requirements |
| --- | --- | --- | --- |
| Mixed Birth | ≥ 1 Mixed Birth EOP Code | ≥ 1 Unclassified Delivery EOP Code | |
| Livebirth | ≥ 1 Livebirth EOP Code | ≥ 1 Unclassified Delivery EOP Code | |
| | ≥ 1 Livebirth EOP Code | Infant linkage | |
| | ≥ 1 Unclassified Delivery EOP Code | Infant linkage | |
| | ≥ 2 Unclassified Delivery EOP Codes | | No other end-of-pregnancy codes |
| | 1 Unclassified Delivery EOP Code | ≥ 1 Pregnancy Marker Code | No other end-of-pregnancy codes |
| | 1 Livebirth EOP Code | ≥ 1 Pregnancy Marker Code | |
| Ectopic or Molar Pregnancy | ≥ 1 Ectopic/ Molar Pregnancy | NA | |
| Elective Termination | ≥ 2 Elective Termination EOP Codes | | No infant linkage |
| | 1 Elective Termination EOP Code | ≥ 1 Unspecified Abortion EOP Code | No infant linkage<br>0 Spontaneous Abortion EOP Codes<br>0 Stillbirth EOP Code |
| | 1 Elective Termination EOP Code | ≥ 1 Pregnancy Marker | No infant linkage<br>0 Spontaneous Abortion EOP Codes<br>0 Stillbirth EOP Code |
| Spontaneous Abortion | ≥ 2 Spontaneous EOP Codes | | No infant linkage |
| | 1 Spontaneous EOP Code | ≥ 1 Unspecified Abortion EOP Code | No infant linkage<br>0 Elective Termination EOP Code<br>0 Stillbirth EOP Code |
| | 1 Spontaneous EOP Code | ≥ 1 Pregnancy Marker | No infant linkage<br>0 Elective Termination EOP Code<br>0 Stillbirth EOP Code |
| Unspecified Abortion | 1 Spontaneous EOP Code | 1 Elective Termination EOP Code | No infant linkage |
| | ≥ 2 Unspecified Abortion EOP Code | | No infant linkage<br>0 Stillbirth EOP Code |

<table>
<tr>
<td></td>
<td>
<table>
<tr><td></td><td>1 Unspecified Abortion EOP Code</td><td>1 Pregnancy Marker</td><td>No infant linkage<br>0 Stillbirth EOP Code</td></tr>
<tr><td>Stillbirth</td><td>≥ 1 Stillbirth EOP Code</td><td>≥ 1 Unclassified Delivery EOP Code</td><td>No infant linkage</td></tr>
</table>
</td>
</tr>
<tr>
<td>5: Estimate gestational age for each pregnancy</td>
<td>
1. Keep gestational age codes that occur between 7 days prior and 30 days after the EOP date for each episode and match the outcome type<br>
2. Sort the data by episode ID, priority group 1, priority group 2, and priority to select the appropriate gestational age code<br>
a. Keep the first instance of the gestational age code after sorting<br>
3. If no gestational age code was found for a pregnancy episode, assign a default gestational age by outcome type:<br>
a. Live birth: 273 days<br>
b. Stillbirth: 196 days<br>
c. Mixed birth: 245 days<br>
d. Miscarriage: 63 days<br>
e. Induced abortion: 70 days<br>
f. Unknown abortion: 63 days
</td>
</tr>
</table>

**Table S3.** Detailed descriptions of identifying comorbidities and teratogenic medications.

| Variable | Definition | Codes |
| --- | --- | --- |
| Chronic Hypertension | ≥1 outpatient or inpatient code ≤180 days prior to the LMP through 9 weeks after the LMP (or up to the pregnancy outcome date, if that occurs first).[19,20] | ICD-9: 401, 642.0, 642.7<br>ICD-10: O10, O11, I10 |
| Pregestational Diabetes | Identify all pregnant individuals with diabetes by the presence of ≥1 of the following ≤180 days prior to the LMP through 9 weeks after the LMP (or up to the pregnancy outcome date, if that occurs first):<br>1. ≥2 outpatient (different dates) or ≥1 inpatient diabetes diagnosis code (any type), or<br>2. ≥1 code for diabetes (any type) and ≥1 fill for an antidiabetic medication other than metformin, or<br>3. ≥2 fills for antidiabetic medications other than metformin.[21] | ICD-9: 250, 648.0, 648.8<br>ICD-10: E10, E11, E13, O24, O99.81<br>Antidiabetic medication: pramlintide, insulin, glipizide, glyburide, acetohexamide, chlorpropamide, tolazamide, tolbutamide, pioglitazone, rosiglitazone, canagliflozin, dapagliflozin, acarbose, miglitol, empagliflozin, ertugliflozin, alogliptin, linagliptin, saxagliptin, sitagliptin, exenatide, liraglutide, albiglutide, dulaglutide, semaglutide, nateglinide, repaglinide |
| Depression | ≥2 outpatient (different dates) or ≥1 inpatient (any position) diagnosis code ≤180 days prior to the LMP through 9 weeks after the LMP (or up to the pregnancy outcome date, if that occurs first)[22] | ICD-9: 296.2, 296.3, 296.5, 300.4, 309<br>ICD-10: F20.4, F31.3, F31.4, F31.5, F32, F34.1, F41.2, F43.2 |
| Teratogenic medication | Medications: acitretin, azathioprine, carbamazepine, ciclosporin, fosphenytoin, isotretinoin, lithium, methotrexate, misoprostol, mycophenolic acid, phenytoin, tacrolimus, thalidomide, valproic acid, warfarin | ATC: D05BB02, L04AX01, N03AF01, L04AD01, N03AB05, D10AD04, D10BA01, N05AN01, L01BA01, L04AX03, A02BB01, L04AA06, N03AB02, D11AH01, L04AD02, L04AX02, N03AG01, B01AA03 |

**Table S4.** Number of pregnancies per person by pregnancy outcomes

| | Retrospective Algorithm | Prospective Algorithms | | | |
|---|---|---|---|---|---|
| | | 1 | 2 | 3 | 4 |
| Number of pregnancies per person, % | | | | | |
| 1 | 78.1 | 76.0 | 76.0 | 76.0 | 76.0 |
| 2 | 16.8 | 17.6 | 17.6 | 17.6 | 17.6 |
| 3 | 3.8 | 4.6 | 4.6 | 4.6 | 4.6 |
| 4 | 0.9 | 1.3 | 1.3 | 1.3 | 1.3 |
| 5+ | 0.3 | 0.5 | 0.5 | 0.5 | 0.5 |
| Number of live births per person, % | | | | | |
| 1 | 83.9 | 85.1 | 85.2 | 85.2 | 85.2 |
| 2 | 14.2 | 13.2 | 13.2 | 13.1 | 13.1 |
| 3 | 1.7 | 1.5 | 1.5 | 1.5 | 1.5 |
| 4 | 0.2 | 0.2 | 0.2 | 0.2 | 0.2 |
| 5+ | 0.0 | 0.0 | 0.0 | 0.0 | 0.0 |
| Number of mixed live and stillbirths per person, % | | | | | |
| 1 | 99.8 | 99.7 | 99.7 | 99.7 | 99.7 |
| 2 | 0.2 | 0.3 | 0.3 | 0.3 | 0.3 |
| 3 | 0.0 | 0.0 | 0.0 | 0.0 | 0.0 |
| 4 | 0.0 | 0.0 | 0.0 | 0.0 | 0.0 |
| 5+ | 0.0 | 0.0 | 0.0 | 0.0 | 0.0 |
| Number of stillbirths per person, % | | | | | |
| 1 | 99.3 | 98.1 | 98.2 | 98.1 | 98.1 |
| 2 | 0.7 | 1.8 | 1.8 | 1.8 | 1.8 |
| 3 | 0.0 | 0.1 | 0.1 | 0.1 | 0.1 |
| 4 | 0.0 | 0.0 | 0.0 | 0.0 | 0.0 |
| 5+ | 0.0 | 0.0 | 0.0 | 0.0 | 0.0 |
| Number of spontaneous abortions per person, % | | | | | |
| 1 | 88.9 | 88.1 | 88.1 | 88.0 | 87.9 |
| 2 | 9.4 | 10.0 | 10.0 | 10.0 | 10.1 |
| 3 | 1.4 | 1.6 | 1.6 | 1.6 | 1.6 |
| 4 | 0.2 | 0.3 | 0.3 | 0.3 | 0.3 |
| 5+ | 0.1 | 0.1 | 0.1 | 0.1 | 0.1 |
| Number of indicated abortions per person, % | | | | | |
| 1 | 89.9 | 89.2 | 89.2 | 89.2 | 89.3 |
| 2 | 7.9 | 8.5 | 8.5 | 8.4 | 8.4 |
| 3 | 1.5 | 1.6 | 1.6 | 1.6 | 1.6 |
| 4 | 0.4 | 0.4 | 0.4 | 0.4 | 0.4 |
| 5+ | 0.2 | 0.2 | 0.2 | 0.2 | 0.2 |
| Number of unspecified abortions per person, % | | | | | |
| 1 | 98.7 | 97.3 | 97.3 | 97.3 | 97.3 |
| 2 | 1.2 | 2.4 | 2.4 | 2.4 | 2.4 |
| 3 | 0.1 | 0.2 | 0.2 | 0.2 | 0.2 |
| 4 | 0.0 | 0.0 | 0.0 | 0.0 | 0.0 |
| 5+ | 0.0 | 0.0 | 0.0 | 0.0 | 0.0 |

| | | | | | |
| --- | --- | --- | --- | --- | --- |
| Number of uncategorized deliveries per person, % | | | | | |
| 1 | 90.4 | 94.7 | 94.4 | 94.4 | 94.2 |
| 2 | 7.4 | 4.7 | 4.9 | 4.9 | 5.1 |
| 3 | 1.5 | 0.5 | 0.5 | 0.5 | 0.6 |
| 4 | 0.4 | 0.1 | 0.1 | 0.1 | 0.1 |
| 5+ | 0.3 | 0.1 | 0.1 | 0.1 | 0.1 |
| Number of ectopic or molar pregnancies per person, % | | | | | |
| 1 | - | 93.7 | 93.9 | 93.9 | 93.9 |
| 2 | - | 5.9 | 5.7 | 5.7 | 5.7 |
| 3 | - | 0.4 | 0.4 | 0.4 | 0.4 |
| 4 | - | 0.0 | 0.0 | 0.0 | 0.0 |
| 5+ | - | 0.0 | 0.0 | 0.0 | 0.0 |
| Number of LTFU pregnancy outcomes per person, % | | | | | |
| 1 | - | 94.9 | 94.9 | 94.9 | 94.9 |
| 2 | - | 4.6 | 4.6 | 4.6 | 4.6 |
| 3 | - | 0.4 | 0.4 | 0.4 | 0.4 |
| 4 | - | 0.1 | 0.1 | 0.1 | 0.1 |
| 5+ | - | 0.0 | 0.0 | 0.0 | 0.0 |

**Table S5.** Characteristics of pregnancy cohort identified by the retrospective and prospective algorithms and by outcome status

| | Retrospective Algorithm | Prospective algorithms – Observed outcomes | | | | Prospective algorithms – LTFU | | | |
|---|---|---|---|---|---|---|---|---|---|
| | | 1 | 2 | 3 | 4 | 1 | 2 | 3 | 4 |
| Total number of pregnancies identified, n | 8,762,855 | 9,082,486 | 9,084,723 | 9,085,315 | 9,085,098 | 2,980,914 | 2,981,721 | 2,982,011 | 2,982,061 |
| Age, % * | | | | | | | | | |
| <18 | 1.5 | 1.6 | 1.6 | 1.6 | 1.6 | 2.5 | 2.5 | 2.5 | 2.5 |
| 18-25 | 21.5 | 21.4 | 21.4 | 21.4 | 21.4 | 27.5 | 27.5 | 27.5 | 27.5 |
| 26-30 | 31.2 | 30.6 | 30.6 | 30.6 | 30.6 | 25.6 | 25.6 | 25.6 | 25.6 |
| 31-35 | 29.7 | 29.3 | 29.3 | 29.3 | 29.3 | 23.7 | 23.7 | 23.7 | 23.7 |
| 36+ | 16.2 | 17.1 | 17.1 | 17.1 | 17.1 | 20.6 | 20.6 | 20.7 | 20.7 |
| Region, % * | | | | | | | | | |
| Northeast | 16.2 | 16.2 | 16.2 | 16.2 | 16.2 | 16.2 | 16.2 | 16.2 | 16.2 |
| North Central | 22.4 | 22.3 | 22.3 | 22.3 | 22.3 | 20.7 | 20.7 | 20.7 | 20.7 |
| South | 41.2 | 41.2 | 41.2 | 41.2 | 41.2 | 43.9 | 43.9 | 43.9 | 43.9 |
| West | 19.4 | 19.5 | 19.5 | 19.5 | 19.5 | 18.1 | 18.1 | 18.1 | 18.1 |
| Unknown | 0.9 | 0.8 | 0.8 | 0.8 | 0.8 | 1.1 | 1.1 | 1.1 | 1.1 |
| Use of teratogenic drug in early pregnancy, % [†] | 0.4 | 0.4 | 0.4 | 0.4 | 0.4 | 0.7 | 0.7 | 0.7 | 0.7 |
| Number of distinct generic teratogenic drugs used, % | | | | | | | | | |
| 0 | 99.6 | 99.6 | 99.6 | 99.6 | 99.6 | 99.3 | 99.3 | 99.3 | 99.3 |
| 1 | 0.4 | 0.4 | 0.4 | 0.4 | 0.4 | 0.7 | 0.7 | 0.7 | 0.7 |
| 2 | 0.0 | 0.0 | 0.0 | 0.0 | 0.0 | 0.0 | 0.0 | 0.0 | 0.0 |
| 3 | 0.0 | 0.0 | 0.0 | 0.0 | 0.0 | 0.0 | 0.0 | 0.0 | 0.0 |
| 4 | 0.0 | 0.0 | 0.0 | 0.0 | 0.0 | 0.0 | 0.0 | 0.0 | 0.0 |
| Comorbidity, % | | | | | | | | | |
| Chronic hypertension | 2.2 | 2.3 | 2.3 | 2.3 | 2.3 | 4.2 | 4.2 | 4.2 | 4.2 |
| Pregestational diabetes | 0.9 | 1.0 | 1.0 | 1.0 | 1.0 | 2.2 | 2.2 | 2.2 | 2.2 |
| Depression | 2.6 | 2.6 | 2.6 | 2.6 | 2.6 | 3.5 | 3.5 | 3.5 | 3.5 |
| The pregnant person’s source of insurance, % * | | | | | | | | | |
| Main insurance holder | 50.2 | 50.2 | 50.2 | 50.2 | 50.2 | 50.4 | 50.4 | 50.4 | 50.4 |
| Spouse | 40.6 | 40.3 | 40.3 | 40.3 | 40.3 | 33.5 | 33.5 | 33.5 | 33.5 |
| Child/other | 9.2 | 9.5 | 9.5 | 9.5 | 9.5 | 16.1 | 16.1 | 16.1 | 16.1 |
| Number of distinct outpatient claims, % | | | | | | | | | |
| 0 | 24.5 | 25.4 | 25.3 | 25.2 | 25.2 | 12.5 | 12.5 | 12.5 | 12.5 |

| | | | | | | | | | |
|---|---|---|---|---|---|---|---|---|---|
| 1 | 9.4 | 9.9 | 9.8 | 9.8 | 9.8 | 15.2 | 15.2 | 15.2 | 15.2 |
| 2 | 10.0 | 10.2 | 10.1 | 10.1 | 10.1 | 12.1 | 12.1 | 12.1 | 12.1 |
| 3 | 9.2 | 9.1 | 9.1 | 9.1 | 9.1 | 10.1 | 10.1 | 10.1 | 10.1 |
| 4+ | 47.0 | 45.5 | 45.6 | 45.7 | 45.7 | 50.1 | 50.1 | 50.1 | 50.1 |
| Number of distinct inpatient claims, % | | | | | | | | | |
| 0 | 97.4 | 97.4 | 97.4 | 97.4 | 97.4 | 95.1 | 95.1 | 95.1 | 95.1 |
| 1 | 2.4 | 2.4 | 2.4 | 2.4 | 2.4 | 4.4 | 4.4 | 4.4 | 4.4 |
| 2 | 0.2 | 0.2 | 0.2 | 0.2 | 0.2 | 0.4 | 0.4 | 0.4 | 0.4 |
| 3 | 0.0 | 0.0 | 0.0 | 0.0 | 0.0 | 0.1 | 0.1 | 0.1 | 0.1 |
| 4+ | 0.0 | 0.0 | 0.0 | 0.0 | 0.0 | 0.0 | 0.0 | 0.0 | 0.0 |
| Number of distinct emergency claims, % | | | | | | | | | |
| 0 | 84.8 | 86.6 | 86.5 | 86.5 | 86.4 | 82.3 | 82.3 | 82.3 | 82.3 |
| 1 | 10.7 | 9.4 | 9.5 | 9.5 | 9.5 | 12.0 | 12.0 | 12.0 | 12.0 |
| 2 | 2.9 | 2.5 | 2.6 | 2.6 | 2.6 | 3.4 | 3.4 | 3.4 | 3.4 |
| 3 | 0.9 | 0.8 | 0.8 | 0.8 | 0.8 | 1.2 | 1.2 | 1.2 | 1.2 |
| 4+ | 0.7 | 0.7 | 0.7 | 0.7 | 0.7 | 1.1 | 1.1 | 1.1 | 1.1 |
| Number of distinct pregnancy claims during pregnancy, %[‡] | | | | | | | | | |
| 0 | 4.2 | 6.7 | 6.7 | 6.7 | 6.7 | 0.0 | 0.0 | 0.0 | 0.0 |
| 1 | 8.8 | 8.2 | 8.2 | 8.2 | 8.2 | 41.6 | 41.6 | 41.6 | 41.6 |
| 2 | 7.1 | 6.8 | 6.8 | 6.8 | 6.8 | 14.5 | 14.5 | 14.5 | 14.5 |
| 3 | 5.6 | 5.6 | 5.6 | 5.6 | 5.6 | 10.1 | 10.1 | 10.1 | 10.1 |
| 4+ | 74.3 | 72.7 | 72.8 | 72.8 | 72.8 | 33.8 | 33.8 | 33.8 | 33.8 |
| Continuous insurance enrollment, % | | | | | | | | | |
| 180 days before LMP through 9 weeks after LMP | 57.6 | 57.9 | 58.0 | 58.0 | 58.0 | 63.5 | 63.5 | 63.5 | 63.5 |
| 180 days before LMP through 30 days after end of pregnancy or LTFU | 55.1 | 55.5 | 55.6 | 55.6 | 55.6 | 41.3 | 41.3 | 41.3 | 41.4 |
| 90 days before LMP through 30 days after end of pregnancy or LTFU | 62.3 | 62.7 | 62.8 | 62.8 | 62.8 | 47.5 | 47.5 | 47.5 | 47.5 |

| | | | | | | | | | |
|---|---|---|---|---|---|---|---|---|---|
| LMP through 30 days after end of pregnancy or LTFU | 70.8 | 71.3 | 71.4 | 71.4 | 71.4 | 54.3 | 54.4 | 54.4 | 54.4 |

LTFU, lost to follow-up.

* Age, region, and insurance holder were assessed at the LMP or the earliest month of enrollment when the age, region, and insurance holder information were available.

† Use of teratogenic drugs, comorbidities, and outpatient/inpatient/emergency claims were assessed in 180 days before the LMP through 9 weeks after the LMP. Distinct number of claims was the number of unique dates for each type of claim. In the absence of continuous enrollment during this period, we assigned their exposure status as “unexposed” or 0 distinct drugs.

‡ Number of pregnancy claims were assessed between the LMP and date of pregnancy end or loss to follow-up. Longer pregnancies have more opportunity to accumulate prenatal encounters.

**Table S6.** Distribution of gestational age at the pregnancy outcome or lost to follow-up date, stratified by pregnancy outcome, across algorithms

| | Retrospective Algorithm | Prospective algorithm | | | |
|---|---|---|---|---|---|
| | | 1 | 2 | 3 | 4 |
| Gestational age (weeks) by pregnancy outcome, % | | | | | |
| Live birth | | | | | |
| ≤8 | 0.0 | 0.0 | 0.0 | 0.0 | 0.0 |
| 9-12 | 0.0 | 0.0 | 0.0 | 0.0 | 0.0 |
| 13-20 | 0.0 | 0.0 | 0.0 | 0.0 | 0.0 |
| 21-27 | 0.3 | 0.5 | 0.4 | 0.4 | 0.4 |
| 28-31 | 0.4 | 0.6 | 0.5 | 0.5 | 0.5 |
| 32-37 | 9.9 | 10.1 | 9.6 | 9.6 | 9.6 |
| 38-41 | 89.0 | 86.7 | 87.2 | 87.2 | 87.2 |
| ≥ 42 | 0.4 | 2.2 | 2.2 | 2.2 | 2.2 |
| Mixed live and stillbirth | | | | | |
| ≤8 | 0.0 | 0.0 | 0.0 | 0.0 | 0.0 |
| 9-12 | 0.0 | 0.0 | 0.0 | 0.0 | 0.0 |
| 13-20 | 0.3 | 0.6 | 0.4 | 0.4 | 0.4 |
| 21-27 | 3.3 | 3.7 | 2.1 | 2.1 | 2.1 |
| 28-31 | 1.8 | 1.9 | 0.7 | 0.7 | 0.7 |
| 32-37 | 85.6 | 20.1 | 12.8 | 12.9 | 12.9 |
| 38-41 | 8.8 | 73.5 | 83.8 | 83.7 | 83.7 |
| ≥ 42 | 0.2 | 0.3 | 0.2 | 0.2 | 0.2 |
| Stillbirth | | | | | |
| ≤8 | 0.0 | 0.0 | 0.0 | 0.0 | 0.0 |
| 9-12 | 0.0 | 0.0 | 0.0 | 0.0 | 0.0 |
| 13-20 | 2.9 | 2.1 | 2.6 | 2.9 | 2.9 |
| 21-27 | 11.0 | 8.1 | 10.7 | 11.9 | 11.9 |
| 28-31 | 62.5 | 71.5 | 61.5 | 56.9 | 56.9 |
| 32-37 | 20.2 | 9.9 | 13.9 | 15.6 | 15.6 |
| 38-41 | 3.3 | 1.6 | 2.3 | 2.6 | 2.6 |
| ≥ 42 | 0.1 | 6.7 | 9.1 | 10.2 | 10.2 |
| Unspecified abortion | | | | | |
| ≤8 | 4.0 | 0.2 | 0.5 | 0.5 | 0.1 |
| 9-12 | 93.0 | 99.6 | 94.8 | 94.8 | 99.6 |
| 13-20 | 2.6 | 0.1 | 4.2 | 4.2 | 0.1 |
| 21-27 | 0.3 | 0.0 | 0.3 | 0.3 | 0.0 |
| 28-31 | 0.0 | 0.0 | 0.0 | 0.0 | 0.0 |
| 32-37 | 0.0 | 0.1 | 0.0 | 0.0 | 0.1 |
| 38-41 | 0.0 | 0.0 | 0.0 | 0.0 | 0.1 |
| ≥ 42 | 0.0 | 0.0 | 0.0 | 0.0 | 0.0 |
| Spontaneous abortion | | | | | |
| ≤8 | 7.6 | 1.5 | 1.5 | 1.5 | 1.5 |
| 9-12 | 90.3 | 94.1 | 93.7 | 93.7 | 93.5 |
| 13-20 | 2.0 | 4.4 | 4.8 | 4.8 | 5.0 |
| 21-27 | 0.0 | 0.0 | 0.0 | 0.0 | 0.0 |
| 28-31 | 0.0 | 0.0 | 0.0 | 0.0 | 0.0 |
| 32-37 | 0.0 | 0.0 | 0.0 | 0.0 | 0.0 |
| 38-41 | 0.0 | 0.0 | 0.0 | 0.0 | 0.0 |

| | | | | | |
|---|---|---|---|---|---|
| ≥ 42 | 0.0 | 0.0 | 0.0 | 0.0 | 0.0 |
| Induced abortion | | | | | |
| ≤8 | 3.3 | 0.5 | 0.5 | 0.5 | 0.5 |
| 9-12 | 94.4 | 97.9 | 97.8 | 97.8 | 97.8 |
| 13-20 | 1.8 | 1.3 | 1.3 | 1.3 | 1.3 |
| 21-27 | 0.5 | 0.3 | 0.4 | 0.4 | 0.4 |
| 28-31 | 0.0 | 0.0 | 0.0 | 0.0 | 0.0 |
| 32-37 | 0.0 | 0.0 | 0.0 | 0.0 | 0.0 |
| 38-41 | 0.0 | 0.0 | 0.0 | 0.0 | 0.0 |
| ≥ 42 | 0.0 | 0.0 | 0.0 | 0.0 | 0.0 |
| Ectopic or molar pregnancy | | | | | |
| ≤8 | 100.0 | 96.2 | 95.5 | 95.5 | 95.0 |
| 9-12 | 0.0 | 3.2 | 3.8 | 3.8 | 4.4 |
| 13-20 | 0.0 | 0.4 | 0.4 | 0.4 | 0.5 |
| 21-27 | 0.0 | 0.1 | 0.1 | 0.1 | 0.1 |
| 28-31 | 0.0 | 0.0 | 0.0 | 0.0 | 0.0 |
| 32-37 | 0.0 | 0.0 | 0.0 | 0.0 | 0.0 |
| 38-41 | 0.0 | 0.0 | 0.0 | 0.0 | 0.0 |
| ≥ 42 | 0.0 | 0.0 | 0.0 | 0.0 | 0.0 |
| Uncategorized delivery | | | | | |
| ≤8 | - | 0.0 | 0.0 | 0.0 | 0.0 |
| 9-12 | - | 0.0 | 0.0 | 0.0 | 0.0 |
| 13-20 | - | 0.1 | 0.1 | 0.1 | 0.1 |
| 21-27 | - | 0.9 | 1.2 | 1.2 | 1.2 |
| 28-31 | - | 0.7 | 0.9 | 0.9 | 0.9 |
| 32-37 | - | 10.0 | 12.2 | 12.2 | 12.2 |
| 38-41 | - | 86.1 | 83.5 | 83.4 | 83.4 |
| ≥ 42 | - | 2.3 | 2.2 | 2.2 | 2.2 |
| Lost to follow-up | | | | | |
| ≤8 | - | 0.9 | 0.9 | 0.9 | 0.9 |
| 9-12 | - | 52.4 | 52.4 | 52.4 | 52.4 |
| 13-20 | - | 13.2 | 13.2 | 13.2 | 13.2 |
| 21-27 | - | 16.3 | 16.3 | 16.3 | 16.3 |
| 28-31 | - | 7.3 | 7.3 | 7.3 | 7.3 |
| 32-37 | - | 8.1 | 8.1 | 8.1 | 8.1 |
| 38-41 | - | 0.9 | 0.9 | 0.9 | 0.9 |
| ≥ 42 | - | 0.9 | 0.9 | 0.9 | 0.9 |

Gestational age at pregnancy outcome date or the date of loss to follow-up.

**Table S7.** Frequency statistics for those situations where more than 1 pregnancies overlapped between prospective and retrospective algorithms.

| | | Prospective Algorithm, n (% of >1:1 overlap pregnancies) | | | |
|---|---|---|---|---|---|
| Outcomes from Retrospective Algorithm | Outcomes from Prospective Algorithm | 1 | 2 | 3 | 4 |
| LB | LB-UDL | 24,002 (58.8) | 23,770 (59.0) | 23,492 (59.2) | 23,492 (59.1) |
| LB-LB | LB | 4,583 (11.2) | 4,532 (11.3) | 4,559 (11.5) | 4,559 (11.5) |
| LB | UDL-UDL | 2,052 (5.0) | 2,242 (5.6) | 2,209 (5.6) | 2,209 (5.6) |
| LB | LB-SB | 1,347 (3.3) | 1,278 (3.2) | 1,213 (3.1) | 1,213 (3.1) |
| LB | LB-LB | 973 (2.4) | 946 (2.3) | 911 (2.3) | 911 (2.3) |
| SAB-SAB | UDL | 792 (1.9) | 684 (1.7) | 584 (1.5) | 584 (1.5) |
| SAB-SAB | SAB | 488 (1.2) | 486 (1.2) | 483 (1.2) | 501 (1.3) |
| LB-SAB | LB-UDL | 484 (1.2) | 473 (1.2) | 469 (1.2) | 469 (1.2) |
| LB | UNK-UNK | 432 (1.1) | 432 (1.1) | 432 (1.1) | 432 (1.1) |
| LB-LB | UDL | 408 (1.0) | 453 (1.1) | 458 (1.2) | 458 (1.2) |
| LB | LB-SAB | 345 (0.8) | 323 (0.8) | 331 (0.8) | 342 (0.9) |
| SAB-SAB | SB | 343 (0.8) | 196 (0.5) | 163 (0.4) | 163 (0.4) |
| LB-SAB | LB | 337 (0.8) | 335 (0.8) | 338 (0.9) | 338 (0.9) |
| LB-LB | LB-SAB | 279 (0.7) | 298 (0.7) | 307 (0.8) | 319 (0.8) |
| EM-EM | SAB | 229 (0.6) | 183 (0.5) | 183 (0.5) | 174 (0.4) |
| Other combinations | | 3,733 (9.1) | 3,639 (9.0) | 3,577 (9.0) | 3,583 (9.0) |

Pregnancies from retrospective and one of the prospective algorithms that overlapped by at least one day and matched more than one pregnancy were included in the table. The retrospective algorithm was treated as the reference. LB, live birth. SB, stillbirth. MLS, mixed live and stillbirth. SAB, spontaneous abortion. IAB, indicated abortion. UAB, unspecified abortion. UDL, uncategorized abortion. EM, ectopic or molar pregnancy. LTFU, lost to follow-up.

**Table S8.** Characteristics of pregnancy cohort identified by four algorithms and by outcome status among pregnancies with continuous insurance enrollment for at least 180 days prior to the last menstrual period (LMP)

| | Retrospective Algorithm | Prospective algorithms – Observed outcomes | | | | Prospective algorithms – LTFU | | | |
|---|---|---|---|---|---|---|---|---|---|
| | | 1 | 2 | 3 | 4 | 1 | 2 | 3 | 4 |
| Total number of pregnancies identified, n | 5,070,789 | 5,276,318 | 5,282,021 | 5,284,410 | 5,284,404 | 1,897,344 | 1,897,906 | 1,898,085 | 1,898,123 |
| Age, % * | | | | | | | | | |
| <18 | 1.6 | 1.8 | 1.8 | 1.8 | 1.8 | 2.8 | 2.8 | 2.8 | 2.8 |
| 18-25 | 19.4 | 19.4 | 19.3 | 19.3 | 19.3 | 25.4 | 25.3 | 25.3 | 25.3 |
| 26-30 | 30.2 | 29.5 | 29.5 | 29.5 | 29.5 | 24.1 | 24.1 | 24.1 | 24.1 |
| 31-35 | 31.1 | 30.6 | 30.6 | 30.6 | 30.6 | 24.6 | 24.6 | 24.6 | 24.6 |
| 36+ | 17.7 | 18.8 | 18.8 | 18.8 | 18.8 | 23.2 | 23.2 | 23.2 | 23.2 |
| Region, % * | | | | | | | | | |
| Northeast | 16.2 | 16.2 | 16.2 | 16.2 | 16.2 | 16.4 | 16.4 | 16.4 | 16.4 |
| North Central | 22.8 | 22.6 | 22.6 | 22.6 | 22.6 | 21.1 | 21.1 | 21.1 | 21.1 |
| South | 41.0 | 41.1 | 41.1 | 41.1 | 41.1 | 43.1 | 43.1 | 43.1 | 43.1 |
| West | 19.2 | 19.3 | 19.3 | 19.3 | 19.3 | 18.2 | 18.2 | 18.2 | 18.2 |
| Unknown | 0.8 | 0.8 | 0.8 | 0.8 | 0.8 | 1.1 | 1.1 | 1.1 | 1.1 |
| Use of teratogenic drug in early pregnancy, % † | 0.6 | 0.6 | 0.6 | 0.6 | 0.6 | 0.9 | 0.9 | 0.9 | 0.9 |
| Number of distinct generic teratogenic drugs used, % | | | | | | | | | |
| 0 | 99.4 | 99.4 | 99.4 | 99.4 | 99.4 | 99.1 | 99.1 | 99.1 | 99.1 |
| 1 | 0.6 | 0.6 | 0.6 | 0.6 | 0.6 | 0.9 | 0.9 | 0.9 | 0.9 |
| 2 | 0.0 | 0.0 | 0.0 | 0.0 | 0.0 | 0.1 | 0.1 | 0.1 | 0.1 |
| 3 | 0.0 | 0.0 | 0.0 | 0.0 | 0.0 | 0.0 | 0.0 | 0.0 | 0.0 |
| 4 | 0.0 | 0.0 | 0.0 | 0.0 | 0.0 | 0.0 | 0.0 | 0.0 | 0.0 |
| Comorbidity, % | | | | | | | | | |
| Chronic hypertension | 3.1 | 3.3 | 3.3 | 3.3 | 3.3 | 5.2 | 5.2 | 5.2 | 5.2 |
| Pregestational diabetes | 1.2 | 1.3 | 1.3 | 1.3 | 1.3 | 2.9 | 2.9 | 2.9 | 2.9 |
| Depression | 3.7 | 3.8 | 3.8 | 3.8 | 3.8 | 4.6 | 4.6 | 4.6 | 4.6 |
| The pregnant person’s source of insurance, % * | | | | | | | | | |
| Main insurance holder | 51.7 | 51.6 | 51.6 | 51.6 | 51.6 | 48.9 | 48.9 | 48.9 | 48.9 |
| Spouse | 37.0 | 36.7 | 36.7 | 36.7 | 36.7 | 32.2 | 32.2 | 32.2 | 32.2 |
| Child/other | 11.3 | 11.7 | 11.7 | 11.7 | 11.7 | 18.9 | 18.9 | 18.9 | 18.9 |
| Number of distinct outpatient claims, % | | | | | | | | | |

| | | | | | | | | | |
|---|---|---|---|---|---|---|---|---|---|
| 0 | 5.0 | 5.7 | 5.7 | 5.7 | 5.7 | 4.4 | 4.4 | 4.4 | 4.4 |
| 1 | 8.2 | 8.8 | 8.8 | 8.8 | 8.8 | 10.2 | 10.2 | 10.2 | 10.2 |
| 2 | 10.4 | 10.7 | 10.7 | 10.7 | 10.7 | 11.2 | 11.2 | 11.2 | 11.2 |
| 3 | 10.7 | 10.7 | 10.7 | 10.7 | 10.7 | 10.6 | 10.6 | 10.6 | 10.6 |
| 4+ | 65.7 | 64.0 | 64.1 | 64.1 | 64.1 | 63.5 | 63.5 | 63.5 | 63.5 |
| Number of distinct inpatient claims, % | | | | | | | | | |
| 0 | 96.3 | 96.2 | 96.2 | 96.2 | 96.2 | 93.4 | 93.4 | 93.4 | 93.4 |
| 1 | 3.4 | 3.5 | 3.5 | 3.5 | 3.5 | 5.9 | 5.9 | 5.9 | 5.9 |
| 2 | 0.2 | 0.3 | 0.3 | 0.3 | 0.3 | 0.5 | 0.5 | 0.5 | 0.5 |
| 3 | 0.0 | 0.0 | 0.0 | 0.0 | 0.0 | 0.1 | 0.1 | 0.1 | 0.1 |
| 4+ | 0.0 | 0.0 | 0.0 | 0.0 | 0.0 | 0.1 | 0.1 | 0.1 | 0.1 |
| Number of distinct emergency claims, % | | | | | | | | | |
| 0 | 80.0 | 82.1 | 82.0 | 82.0 | 81.9 | 79.4 | 79.4 | 79.4 | 79.4 |
| 1 | 13.8 | 12.4 | 12.4 | 12.4 | 12.4 | 13.7 | 13.7 | 13.7 | 13.7 |
| 2 | 3.9 | 3.4 | 3.5 | 3.5 | 3.5 | 4.1 | 4.1 | 4.1 | 4.1 |
| 3 | 1.3 | 1.2 | 1.2 | 1.2 | 1.2 | 1.5 | 1.5 | 1.5 | 1.5 |
| 4+ | 1.1 | 1.0 | 1.0 | 1.0 | 1.0 | 1.4 | 1.4 | 1.4 | 1.4 |
| Number of distinct pregnancy claims during pregnancy, %[‡] | | | | | | | | | |
| 0 | 3.5 | 6.5 | 6.5 | 6.5 | 6.5 | 0.0 | 0.0 | 0.0 | 0.0 |
| 1 | 8.4 | 7.7 | 7.7 | 7.7 | 7.7 | 44.0 | 44.0 | 44.0 | 44.0 |
| 2 | 6.6 | 6.1 | 6.1 | 6.1 | 6.1 | 14.2 | 14.2 | 14.2 | 14.2 |
| 3 | 4.6 | 4.6 | 4.6 | 4.6 | 4.6 | 9.7 | 9.7 | 9.7 | 9.7 |
| 4+ | 77.0 | 75.1 | 75.1 | 75.0 | 75.1 | 32.1 | 32.1 | 32.1 | 32.1 |
| Continuous insurance enrollment, % | | | | | | | | | |
| 180 days before LMP through 9 weeks after LMP | 99.6 | 99.7 | 99.7 | 99.7 | 99.7 | 99.7 | 99.7 | 99.7 | 99.7 |
| 180 days before LMP through 30 days after end of pregnancy or LTFU | 95.2 | 95.6 | 95.6 | 95.6 | 95.6 | 65.0 | 65.0 | 65.0 | 65.0 |
| 90 days before LMP through 30 days after end of pregnancy or LTFU | 95.2 | 95.6 | 95.6 | 95.6 | 95.6 | 65.0 | 65.0 | 65.0 | 65.0 |

| | | | | | | | | | |
|---|---|---|---|---|---|---|---|---|---|
| LMP through 30 days after end of pregnancy or LTFU | 95.2 | 95.6 | 95.6 | 95.6 | 95.6 | 65.0 | 65.0 | 65.0 | 65.0 |

LTFU, lost to follow-up.

* Age, region, and insurance holder were assessed at the LMP or the earliest month of enrollment when the age, region, and insurance holder information were available.

† Use of teratogenic drugs, comorbidities, and outpatient/inpatient/emergency claims were assessed in 180 days before the LMP through 9 weeks after the LMP. Distinct number of claims was the number of unique dates for each type of claim. In the absence of continuous enrollment during this period, we assigned their exposure status as “unexposed” or 0 distinct drugs.

‡ Number of pregnancy claims were assessed between the LMP and date of pregnancy end or loss to follow-up. Longer pregnancies have more opportunity to accumulate prenatal encounters.

**Table S9.** Characteristics of pregnancy cohort identified by four algorithms and by outcome status among pregnancies with continuous insurance enrollment for at least 180 days prior to the last menstrual period (LMP) through 307 days after the LMP

| | Retrospective Algorithm | Prospective algorithms – Observed outcomes | | | | Prospective algorithms – LTFU | | | |
|---|---|---|---|---|---|---|---|---|---|
| | | 1 | 2 | 3 | 4 | 1 | 2 | 3 | 4 |
| Total number of pregnancies identified, n | 4,548,509 | 4,743,997 | 4,746,093 | 4,746,673 | 4,746,563 | 773,537 | 774,031 | 774,179 | 774,207 |
| Age, % * | | | | | | | | | |
| <18 | 1.6 | 1.8 | 1.8 | 1.8 | 1.8 | 3.9 | 3.8 | 3.8 | 3.8 |
| 18-25 | 18.8 | 18.8 | 18.8 | 18.8 | 18.8 | 22.2 | 22.2 | 22.2 | 22.2 |
| 26-30 | 30.4 | 29.8 | 29.8 | 29.8 | 29.8 | 17.1 | 17.1 | 17.1 | 17.2 |
| 31-35 | 31.5 | 31.0 | 31.0 | 31.0 | 31.0 | 22.1 | 22.1 | 22.1 | 22.1 |
| 36+ | 17.6 | 18.6 | 18.6 | 18.6 | 18.6 | 34.7 | 34.7 | 34.7 | 34.7 |
| Region, % * | | | | | | | | | |
| Northeast | 15.9 | 15.9 | 15.9 | 15.9 | 15.9 | 17.0 | 17.0 | 17.0 | 17.0 |
| North Central | 22.9 | 22.8 | 22.8 | 22.8 | 22.8 | 19.9 | 19.9 | 19.9 | 19.9 |
| South | 41.1 | 41.2 | 41.2 | 41.2 | 41.2 | 44.0 | 44.0 | 44.0 | 44.0 |
| West | 19.3 | 19.4 | 19.4 | 19.4 | 19.4 | 18.2 | 18.2 | 18.2 | 18.2 |
| Unknown | 0.8 | 0.7 | 0.7 | 0.7 | 0.7 | 0.9 | 0.9 | 0.9 | 0.9 |
| Use of teratogenic drug in early pregnancy, % [†] | 0.6 | 0.6 | 0.6 | 0.6 | 0.6 | 1.4 | 1.4 | 1.4 | 1.4 |
| Number of distinct generic teratogenic drugs used, % | | | | | | | | | |
| 0 | 99.4 | 99.4 | 99.4 | 99.4 | 99.4 | 98.6 | 98.6 | 98.6 | 98.6 |
| 1 | 0.6 | 0.6 | 0.6 | 0.6 | 0.6 | 1.3 | 1.3 | 1.3 | 1.3 |
| 2 | 0.0 | 0.0 | 0.0 | 0.0 | 0.0 | 0.1 | 0.1 | 0.1 | 0.1 |
| 3 | 0.0 | 0.0 | 0.0 | 0.0 | 0.0 | 0.0 | 0.0 | 0.0 | 0.0 |
| 4 | 0.0 | 0.0 | 0.0 | 0.0 | 0.0 | 0.0 | 0.0 | 0.0 | 0.0 |
| Comorbidity, % | | | | | | | | | |
| Chronic hypertension | 3.0 | 3.2 | 3.2 | 3.2 | 3.2 | 7.7 | 7.7 | 7.7 | 7.7 |
| Pregestational diabetes | 1.2 | 1.3 | 1.3 | 1.3 | 1.3 | 4.6 | 4.6 | 4.6 | 4.6 |
| Depression | 3.7 | 3.7 | 3.7 | 3.7 | 3.7 | 5.3 | 5.3 | 5.3 | 5.3 |
| The pregnant person’s source of insurance, % * | | | | | | | | | |
| Main insurance holder | 51.3 | 51.3 | 51.3 | 51.3 | 51.3 | 47.7 | 47.7 | 47.7 | 47.7 |
| Spouse | 37.7 | 37.4 | 37.4 | 37.4 | 37.4 | 32.1 | 32.1 | 32.1 | 32.1 |
| Child/other | 11.0 | 11.3 | 11.3 | 11.3 | 11.3 | 20.2 | 20.2 | 20.2 | 20.2 |
| Number of distinct outpatient claims, % | | | | | | | | | |

| | | | | | | | | | |
|---|---|---|---|---|---|---|---|---|---|
| 0 | 5.1 | 5.7 | 5.7 | 5.7 | 5.7 | 3.4 | 3.4 | 3.4 | 3.4 |
| 1 | 8.3 | 8.9 | 8.8 | 8.8 | 8.8 | 9.0 | 9.0 | 9.0 | 9.0 |
| 2 | 10.5 | 10.8 | 10.8 | 10.8 | 10.8 | 10.0 | 10.0 | 10.0 | 10.0 |
| 3 | 10.7 | 10.8 | 10.8 | 10.8 | 10.8 | 9.7 | 9.7 | 9.7 | 9.7 |
| 4+ | 65.3 | 63.8 | 63.9 | 64.0 | 64.0 | 67.9 | 67.9 | 67.9 | 67.9 |
| Number of distinct inpatient claims, % | | | | | | | | | |
| 0 | 96.5 | 96.3 | 96.3 | 96.3 | 96.3 | 90.8 | 90.8 | 90.8 | 90.8 |
| 1 | 3.3 | 3.4 | 3.4 | 3.4 | 3.4 | 8.2 | 8.2 | 8.2 | 8.2 |
| 2 | 0.2 | 0.2 | 0.2 | 0.2 | 0.2 | 0.8 | 0.8 | 0.8 | 0.8 |
| 3 | 0.0 | 0.0 | 0.0 | 0.0 | 0.0 | 0.1 | 0.1 | 0.1 | 0.1 |
| 4+ | 0.0 | 0.0 | 0.0 | 0.0 | 0.0 | 0.1 | 0.1 | 0.1 | 0.1 |
| Number of distinct emergency claims, % | | | | | | | | | |
| 0 | 81.0 | 82.6 | 82.6 | 82.6 | 82.5 | 78.2 | 78.2 | 78.2 | 78.2 |
| 1 | 13.2 | 12.1 | 12.1 | 12.1 | 12.1 | 14.5 | 14.5 | 14.5 | 14.5 |
| 2 | 3.7 | 3.3 | 3.3 | 3.3 | 3.3 | 4.3 | 4.3 | 4.3 | 4.3 |
| 3 | 1.2 | 1.1 | 1.1 | 1.1 | 1.1 | 1.5 | 1.5 | 1.5 | 1.5 |
| 4+ | 1.0 | 0.9 | 0.9 | 0.9 | 0.9 | 1.5 | 1.5 | 1.5 | 1.5 |
| Number of distinct pregnancy claims during pregnancy, %[‡] | | | | | | | | | |
| 0 | 2.9 | 5.7 | 5.7 | 5.7 | 5.7 | 0.0 | 0.0 | 0.0 | 0.0 |
| 1 | 7.1 | 6.5 | 6.5 | 6.5 | 6.5 | 69.3 | 69.3 | 69.3 | 69.3 |
| 2 | 5.6 | 5.3 | 5.3 | 5.3 | 5.3 | 13.7 | 13.7 | 13.7 | 13.7 |
| 3 | 4.0 | 4.0 | 4.0 | 4.1 | 4.1 | 5.8 | 5.8 | 5.8 | 5.8 |
| 4+ | 80.4 | 78.4 | 78.4 | 78.4 | 78.4 | 11.3 | 11.3 | 11.3 | 11.3 |
| Continuous insurance enrollment, % | | | | | | | | | |
| 180 days before LMP through 9 weeks after LMP | 100.0 | 100.0 | 100.0 | 100.0 | 100.0 | 100.0 | 100.0 | 100.0 | 100.0 |
| 180 days before LMP through 30 days after end of pregnancy or LTFU | 99.9 | 99.8 | 99.8 | 99.8 | 99.8 | 99.4 | 99.4 | 99.4 | 99.4 |
| 90 days before LMP through 30 days after end of pregnancy or LTFU | 99.9 | 99.8 | 99.8 | 99.8 | 99.8 | 99.4 | 99.4 | 99.4 | 99.4 |

| | | | | | | | | | |
|---|---|---|---|---|---|---|---|---|---|
| LMP through 30 days after end of pregnancy or LTFU | 99.9 | 99.8 | 99.8 | 99.8 | 99.8 | 99.4 | 99.4 | 99.4 | 99.4 |

LTFU, lost to follow-up.

* Age, region, and insurance holder were assessed at the LMP or the earliest month of enrollment when the age, region, and insurance holder information were available.

† Use of teratogenic drugs, comorbidities, and outpatient/inpatient/emergency claims were assessed in 180 days before the LMP through 9 weeks after the LMP. Distinct number of claims was the number of unique dates for each type of claim.

‡ Number of pregnancy claims were assessed between the LMP and date of pregnancy end or loss to follow-up. Longer pregnancies have more opportunity to accumulate prenatal encounters.

**Table S10.** Characteristics of pregnancies lost to follow-up identified by algorithm 1 stratified by number of pregnancy claims and by number of specific gestational codes.

| | | | **ICD 9 Era** | | **ICD 10 Era** | |
|---|---|---|---|---|---|---|
| Characteristic | **Num PNC = 1** | **Num PNC >1** | **No week-specific GA code** | **≥1 week-specific GA code** | **No week-specific GA code** | **≥1 week-specific GA code** |
| Total number of pregnancies identified, n | 1,240,851 | 1,740,063 | 2,006,941 | 2,185 | 531,255 | 325,740 |
| Number of pregnancies per person, % | | | | | | |
| 1 | 96.0 | 97.7 | 95.7 | 99.2 | 94.6 | 99.0 |
| 2 | 3.6 | 2.1 | 3.9 | 0.7 | 4.7 | 0.9 |
| ≥3 | 0.4 | 0.1 | 0.3 | 0.1 | 0.7 | 0.0 |
| Age, % * | | | | | | |
| <18 | 3.2 | 2.1 | 3.2 | 9.2 | 1.3 | 0.9 |
| 18-25 | 24.2 | 29.9 | 28.4 | 22.6 | 22.5 | 29.7 |
| 26-30 | 20.5 | 29.2 | 25.9 | 19.8 | 22.6 | 29.3 |
| 31-35 | 21.7 | 25.1 | 22.6 | 16.8 | 26.1 | 26.9 |
| 36+ | 30.4 | 13.7 | 20.0 | 31.6 | 27.5 | 13.1 |
| Region, % * | | | | | | |
| Northeast | 16.9 | 15.7 | 15.7 | 26.8 | 18.4 | 14.8 |
| North Central | 19.3 | 21.6 | 22.1 | 17.5 | 17.0 | 19.6 |
| South | 44.7 | 43.3 | 41.8 | 38.8 | 47.9 | 48.9 |
| West | 18.0 | 18.2 | 18.9 | 15.4 | 16.5 | 16.5 |
| Unknown | 1.1 | 1.2 | 1.5 | 1.5 | 0.3 | 0.2 |
| Employee Relationship, % * | | | | | | |
| Employee | 51.0 | 50.0 | 49.3 | 48.5 | 54.0 | 52.0 |
| Spouse | 32.4 | 34.3 | 35.1 | 31.6 | 30.5 | 29.8 |
| Child/Other | 16.6 | 15.7 | 15.6 | 19.9 | 15.5 | 18.2 |
| Used teratogenic medications, %[‡] | 1.1 | 0.5 | 0.7 | 2.1 | 0.9 | 0.4 |
| Chronic hypertension, % | 6.3 | 2.6 | 3.8 | 7.9 | 6.2 | 2.7 |
| Diabetes, % | 3.4 | 1.4 | 1.9 | 4.2 | 4.1 | 1.2 |
| Depression, % | 4.2 | 3.0 | 3.1 | 4.9 | 5.0 | 3.5 |
| Number of distinct pregnancy claims during pregnancy, %[†] | | | | | | |
| 1 | 100.0 | 0.0 | 41.9 | 44.7 | 60.7 | 8.2 |
| 2 | 0.0 | 24.8 | 14.4 | 9.7 | 17.0 | 10.6 |
| 3 | 0.0 | 17.2 | 10.2 | 6.5 | 8.5 | 12.2 |
| 4+ | 0.0 | 58.0 | 33.5 | 39.1 | 13.8 | 69.0 |

| | | | | | | |
|---|---|---|---|---|---|---|
| Number of distinct inpatient claims, %[‡] | | | | | | |
| 0 | 92.9 | 96.6 | 95.2 | 87.8 | 93.1 | 97.6 |
| 1 | 6.3 | 3.1 | 4.3 | 10.0 | 6.2 | 2.2 |
| 2 | 0.6 | 0.3 | 0.4 | 1.6 | 0.5 | 0.2 |
| 3 | 0.1 | 0.1 | 0.1 | 0.3 | 0.1 | 0.0 |
| 4+ | 0.1 | 0.0 | 0.0 | 0.3 | 0.1 | 0.0 |
| Number of distinct outpatient claims, %[‡] | | | | | | |
| 0 | 6.9 | 16.5 | 11.9 | 11.5 | 11.0 | 18.8 |
| 1 | 16.1 | 14.6 | 16.7 | 13.7 | 12.4 | 11.2 |
| 2 | 12.2 | 12.1 | 12.7 | 8.6 | 10.7 | 11.1 |
| 3 | 10.1 | 10.0 | 10.3 | 7.8 | 9.2 | 9.7 |
| 4+ | 54.7 | 46.8 | 48.3 | 58.4 | 56.8 | 49.2 |
| Number of distinct emergency claims, %[‡] | | | | | | |
| 0 | 81.1 | 83.1 | 82.9 | 78.8 | 81.8 | 80.5 |
| 1 | 13.0 | 11.3 | 12.0 | 14.2 | 11.8 | 12.0 |
| 2 | 3.5 | 3.3 | 3.1 | 4.2 | 3.7 | 4.2 |
| 3 | 1.2 | 1.2 | 1.1 | 1.6 | 1.4 | 1.6 |
| 4+ | 1.1 | 1.1 | 0.9 | 1.2 | 1.3 | 1.6 |
| Continuous insurance enrollment, % | | | | | | |
| 180 days before LMP through 30 days after end of pregnancy | 57.9 | 29.6 | 39.9 | 47.8 | 54.7 | 25.8 |
| 90 days before LMP through 30 days after end of pregnancy | 65.4 | 34.7 | 46.5 | 53.6 | 60.5 | 29.8 |
| LMP through 30 days after end of pregnancy | 74.4 | 40.1 | 53.9 | 60.8 | 67.5 | 33.8 |
| Continuous gestational age at index (weeks), median(IQR) | 9.0(9.0-9.0) | 9.0(8.0-11.0) | 9.0(9.0-10.0) | 9.0(9.0-10.0) | 9.0(9.0-12.0) | 8.0(6.0-11.0) |
| Categorized gestational age at index (weeks), % | | | | | | |
| 4-8 weeks | 1.1 | 31.5 | 14.9 | 7.4 | 11.0 | 55.1 |
| 9 weeks | 81.7 | 31.2 | 58.2 | 66.9 | 56.0 | 9.7 |
| 10-12 weeks | 9.3 | 21.4 | 14.9 | 6.3 | 21.5 | 16.8 |
| 13-20 weeks | 1.5 | 11.0 | 7.3 | 10.1 | 3.7 | 11.6 |
| 21+ weeks | 6.4 | 4.9 | 4.7 | 9.3 | 7.7 | 6.7 |
| Continuous gestational age at LTFU (weeks), median(IQR) | 9.0(9.0-9.0) | 21.0(12.0-28.0) | 12.0(9.0-21.0) | 12.0(9.0-28.0) | 10.0(9.0-13.0) | 21.0(15.0-29.0) |
| Gestational age at LTFU <20 weeks, % | 93.1 | 41.9 | 63.3 | 59.7 | 79.1 | 36.1 |

| | | | | | | |
|---|---|---|---|---|---|---|
| At least 1 gap in enrollment between the indexing pregnancy claim and loss to follow-up, % | 0.0 | 0.4 | 0.3 | 0.4 | 0.1 | 0.5 |
| Median (IQR) time to first gap (days) from indexing pregnancy claim | - | 41.0(19.0-71.0) | 41.0(19.0-71.0) | 49.5(13.5-77.5) | 31.5(15.0-61.0) | 43.0(20.0-75.0) |
| Cumulative incidence of disenrollment after LTFU, proportion (95% CI) | | | | | | |
| 30 days | 0.16 (0.16, 0.16) | 0.53 (0.53, 0.53) | 0.38 (0.38, 0.38) | 0.28 (0.26, 0.30) | 0.24 (0.24, 0.24) | 0.60 (0.60, 0.61) |
| 60 days | 0.22 (0.22, 0.22) | 0.70 (0.70, 0.71) | 0.51 (0.51, 0.51) | 0.38 (0.36, 0.40) | 0.32 (0.32, 0.33) | 0.78 (0.78, 0.78) |
| 90 days | 0.27 (0.27, 0.27) | 0.77 (0.77, 0.77) | 0.57 (0.57, 0.57) | 0.43 (0.41, 0.45) | 0.37 (0.36, 0.37) | 0.84 (0.84, 0.84) |
| 180 days | 0.35 (0.35, 0.35) | 0.82 (0.81, 0.82) | 0.63 (0.63, 0.63) | 0.51 (0.48, 0.53) | 0.44 (0.44, 0.44) | 0.88 (0.88, 0.88) |
| 286 days | 0.43 (0.43, 0.43) | 0.84 (0.84, 0.84) | 0.68 (0.68, 0.68) | 0.57 (0.55, 0.59) | 0.50 (0.50, 0.51) | 0.90 (0.90, 0.90) |
| Follow-up time (days) at which 50% of pregnancies have disenrolled after loss to follow-up | - | 27 | 57 | 169 | 281 | 22 |
| Indicator for how gestational age was assigned, % | | | | | | |
| Specific Gestational Age | 2.4 | 14.3 | 0.0 | 96.3 | 0.0 | 78.8 |
| Preterm or post-term codes | 0.1 | 0.2 | 0.2 | 0.2 | 0.1 | 0.0 |
| Trimester-specific codes | 13.1 | 55.1 | 38.5 | 3.4 | 45.1 | 21.2 |
| Prenatal care procedures | 3.0 | 7.9 | 8.2 | 0.0 | 1.5 | 0.0 |
| 9 Weeks at PNC | 81.4 | 22.5 | 53.1 | 0.0 | 53.3 | 0.0 |
| Specific GA Code Stratum, % | | | | | | |
| No specific GA Codes | 97.6 | 81.4 | 100.0 | 0.1 | 100.0 | 0.0 |
| One specific GA Code | 2.3 | 6.4 | 0.0 | 78.9 | 0.0 | 38.9 |
| Two Plus specific GA Codes | 0.1 | 12.2 | 0.0 | 20.9 | 0.0 | 61.1 |

PNC, pregnancy claim; GA, gestational age; LTFU, lost to follow-up. A total of 2,982,061 LTFU pregnancies were included in the pregnancy claims stratification analysis. 2,867,211 LTFU pregnancies were included in specific gestational codes stratification analysis, after excluding pregnancies that overlapped both ICD 9 and 10 eras.

* Age, region, and insurance holder were assessed at the LMP or the earliest month of enrollment when the age, region, and insurance holder information were available.

† Number of pregnancy claims were assessed between the LMP and date of pregnancy end or loss to follow-up. Longer pregnancies have more opportunity to accumulate prenatal encounters.

‡ Use of teratogenic drugs, comorbidities, and outpatient/inpatient/emergency encounters were assessed in 180 days before the LMP through 9 weeks after the LMP. Distinct number of claims was the number of unique dates for each type of claim. In the absence of continuous enrollment during this period, we assigned their exposure status as “unexposed” or 0 distinct drugs.

**Table S11.** Characteristics of pregnancies lost to follow-up identified by algorithm 2 stratified by number of pregnancy claims and by number of specific gestational codes.

| | | | ICD 9 Era | | ICD 10 Era | |
|---|---|---|---|---|---|---|
| Characteristic | **Num PNC = 1** | **Num PNC >1** | **No week-specific GA code** | **≥1 week-specific GA code** | **No week-specific GA code** | **≥1 week-specific GA code** |
| Total number of pregnancies identified, n | 1,241,352 | 1,740,369 | 2,007,510 | 2,186 | 531,450 | 325,739 |
| Number of pregnancies per person, % | | | | | | |
| 1 | 96.0 | 97.7 | 95.7 | 99.2 | 94.6 | 99.0 |
| 2 | 3.6 | 2.1 | 4.0 | 0.7 | 4.7 | 0.9 |
| ≥3 | 0.4 | 0.1 | 0.3 | 0.1 | 0.7 | 0.0 |
| Age, % * | | | | | | |
| <18 | 3.2 | 2.1 | 3.2 | 9.2 | 1.3 | 0.9 |
| 18-25 | 24.2 | 29.9 | 28.4 | 22.6 | 22.5 | 29.7 |
| 26-30 | 20.5 | 29.2 | 25.9 | 19.8 | 22.6 | 29.3 |
| 31-35 | 21.8 | 25.1 | 22.6 | 16.8 | 26.1 | 26.9 |
| 36+ | 30.4 | 13.7 | 20.0 | 31.6 | 27.5 | 13.1 |
| Region, % * | | | | | | |
| Northeast | 16.9 | 15.7 | 15.7 | 26.9 | 18.4 | 14.8 |
| North Central | 19.3 | 21.6 | 22.1 | 17.5 | 17.0 | 19.6 |
| South | 44.7 | 43.3 | 41.8 | 38.8 | 47.9 | 48.9 |
| West | 18.0 | 18.2 | 18.9 | 15.4 | 16.5 | 16.5 |
| Unknown | 1.1 | 1.2 | 1.5 | 1.5 | 0.3 | 0.2 |
| Employee Relationship, % * | | | | | | |
| Employee | 51.0 | 50.0 | 49.3 | 48.4 | 54.0 | 52.0 |
| Spouse | 32.4 | 34.3 | 35.1 | 31.6 | 30.5 | 29.8 |
| Child/Other | 16.6 | 15.7 | 15.6 | 19.9 | 15.5 | 18.2 |
| Used teratogenic medications, %[‡] | 1.1 | 0.5 | 0.7 | 2.1 | 0.9 | 0.4 |
| Chronic hypertension, % | 6.3 | 2.6 | 3.8 | 7.9 | 6.2 | 2.7 |
| Diabetes, % | 3.4 | 1.4 | 1.9 | 4.2 | 4.1 | 1.2 |
| Depression, % | 4.2 | 3.0 | 3.1 | 4.9 | 5.0 | 3.5 |
| Number of distinct pregnancy claims during pregnancy, %[†] | | | | | | |
| 1 | 100.0 | 0.0 | 41.9 | 44.7 | 60.7 | 8.2 |
| 2 | 0.0 | 24.8 | 14.4 | 9.7 | 17.0 | 10.6 |
| 3 | 0.0 | 17.2 | 10.2 | 6.5 | 8.5 | 12.2 |
| 4+ | 0.0 | 58.0 | 33.5 | 39.1 | 13.8 | 69.0 |

| | | | | | | |
|---|---|---|---|---|---|---|
| Number of distinct inpatient claims, %[‡] | | | | | | |
| 0 | 92.9 | 96.6 | 95.2 | 87.8 | 93.1 | 97.6 |
| 1 | 6.3 | 3.1 | 4.3 | 10.0 | 6.2 | 2.2 |
| 2 | 0.6 | 0.3 | 0.4 | 1.6 | 0.5 | 0.2 |
| 3 | 0.1 | 0.1 | 0.1 | 0.3 | 0.1 | 0.0 |
| 4+ | 0.1 | 0.0 | 0.0 | 0.3 | 0.1 | 0.0 |
| Number of distinct outpatient claims, %[‡] | | | | | | |
| 0 | 6.9 | 16.5 | 11.9 | 11.5 | 11.0 | 18.8 |
| 1 | 16.1 | 14.6 | 16.7 | 13.7 | 12.4 | 11.2 |
| 2 | 12.2 | 12.1 | 12.7 | 8.6 | 10.7 | 11.1 |
| 3 | 10.1 | 10.0 | 10.3 | 7.8 | 9.2 | 9.7 |
| 4+ | 54.7 | 46.8 | 48.3 | 58.4 | 56.8 | 49.2 |
| Number of distinct emergency claims, %[‡] | | | | | | |
| 0 | 81.1 | 83.1 | 82.9 | 78.8 | 81.8 | 80.5 |
| 1 | 13.0 | 11.3 | 12.0 | 14.2 | 11.9 | 12.0 |
| 2 | 3.5 | 3.3 | 3.1 | 4.2 | 3.7 | 4.2 |
| 3 | 1.2 | 1.2 | 1.1 | 1.6 | 1.4 | 1.6 |
| 4+ | 1.1 | 1.1 | 0.9 | 1.2 | 1.3 | 1.6 |
| Continuous insurance enrollment, % | | | | | | |
| 180 days before LMP through 30 days after end of pregnancy | 57.9 | 29.6 | 39.9 | 47.8 | 54.7 | 25.8 |
| 90 days before LMP through 30 days after end of pregnancy | 65.4 | 34.7 | 46.5 | 53.7 | 60.5 | 29.8 |
| LMP through 30 days after end of pregnancy | 74.4 | 40.1 | 53.9 | 60.8 | 67.5 | 33.8 |
| Continuous gestational age at index (weeks), median(IQR) | 9.0(9.0-9.0) | 9.0(8.0-11.0) | 9.0(9.0-10.0) | 9.0(9.0-10.0) | 9.0(9.0-12.0) | 8.0(6.0-11.0) |
| Categorized gestational age at index (weeks), % | | | | | | |
| 4-8 weeks | 1.1 | 31.4 | 14.9 | 7.4 | 11.0 | 55.1 |
| 9 weeks | 81.7 | 31.2 | 58.2 | 66.9 | 56.1 | 9.7 |
| 10-12 weeks | 9.3 | 21.4 | 14.9 | 6.3 | 21.5 | 16.8 |
| 13-20 weeks | 1.5 | 11.0 | 7.3 | 10.1 | 3.7 | 11.6 |
| 21+ weeks | 6.4 | 4.9 | 4.7 | 9.3 | 7.7 | 6.7 |
| Continuous gestational age at LTFU (weeks), median(IQR) | 9.0(9.0-9.0) | 21.0(12.0-28.0) | 12.0(9.0-21.0) | 12.0(9.0-28.0) | 10.0(9.0-13.0) | 21.0(15.0-29.0) |
| Gestational age at LTFU <20 weeks, % | 93.1 | 42.0 | 63.3 | 59.7 | 79.1 | 36.1 |

| | | | | | | |
|---|---|---|---|---|---|---|
| At least 1 gap in enrollment between the indexing pregnancy claim and loss to follow-up, % | 0.0 | 0.4 | 0.3 | 0.4 | 0.1 | 0.5 |
| Median (IQR) time to first gap (days) from indexing pregnancy claim | - | 41.0(19.0-71.0) | 41.0(19.0-71.0) | 49.5(13.5-77.5) | 31.5(15.0-61.0) | 43.0(20.0-75.0) |
| Cumulative incidence of disenrollment after LTFU, proportion (95% CI) | | | | | | |
| 30 days | 0.16 (0.16, 0.16) | 0.53 (0.53, 0.53) | 0.38 (0.38, 0.38) | 0.28 (0.26, 0.30) | 0.24 (0.24, 0.24) | 0.60 (0.60, 0.61) |
| 60 days | 0.22 (0.22, 0.22) | 0.70 (0.70, 0.70) | 0.51 (0.51, 0.51) | 0.38 (0.36, 0.40) | 0.32 (0.32, 0.33) | 0.78 (0.78, 0.78) |
| 90 days | 0.27 (0.27, 0.27) | 0.77 (0.77, 0.77) | 0.57 (0.57, 0.57) | 0.43 (0.41, 0.45) | 0.37 (0.36, 0.37) | 0.84 (0.84, 0.84) |
| 180 days | 0.35 (0.35, 0.35) | 0.82 (0.81, 0.82) | 0.63 (0.63, 0.63) | 0.51 (0.48, 0.53) | 0.44 (0.44, 0.44) | 0.88 (0.88, 0.88) |
| 286 days | 0.43 (0.43, 0.43) | 0.84 (0.84, 0.84) | 0.68 (0.68, 0.68) | 0.57 (0.55, 0.59) | 0.50 (0.50, 0.51) | 0.90 (0.90, 0.90) |
| Follow-up time (days) at which 50% of pregnancies have disenrolled after loss to follow-up | - | 27 | 57 | 169 | 281 | 22 |
| Indicator for how gestational age was assigned, % | | | | | | |
| Specific Gestational Age | 2.4 | 14.3 | 0.0 | 96.3 | 0.0 | 78.8 |
| Preterm or post-term codes | 0.1 | 0.2 | 0.2 | 0.2 | 0.1 | 0.0 |
| Trimester-specific codes | 13.1 | 55.1 | 38.5 | 3.4 | 45.1 | 21.2 |
| Prenatal care procedures | 3.0 | 7.9 | 8.2 | 0.0 | 1.5 | 0.0 |
| 9 Weeks at PNC | 81.4 | 22.5 | 53.1 | 0.0 | 53.3 | 0.0 |
| Specific GA Code Stratum, % | | | | | | |
| No specific GA Codes | 97.6 | 81.4 | 100.0 | 0.1 | 100.0 | 0.0 |
| One specific GA Code | 2.3 | 6.4 | 0.0 | 79.0 | 0.0 | 38.9 |
| Two Plus specific GA Codes | 0.1 | 12.2 | 0.0 | 20.9 | 0.0 | 61.1 |

PNC, pregnancy claim; GA, gestational age; LTFU, lost to follow-up. A total of 2,982,061 LTFU pregnancies were included in the pregnancy claims stratification analysis. 2,867,211 LTFU pregnancies were included in specific gestational codes stratification analysis, after excluding pregnancies that overlapped both ICD 9 and 10 eras.

* Age, region, and insurance holder were assessed at the LMP or the earliest month of enrollment when the age, region, and insurance holder information were available.

† Number of pregnancy claims were assessed between the LMP and date of pregnancy end or loss to follow-up. Longer pregnancies have more opportunity to accumulate prenatal encounters.

‡ Use of teratogenic drugs, comorbidities, and outpatient/inpatient/emergency encounters were assessed in 180 days before the LMP through 9 weeks after the LMP. Distinct number of claims was the number of unique dates for each type of claim. In the absence of continuous enrollment during this period, we assigned their exposure status as “unexposed” or 0 distinct drugs.

**Table S12.** Characteristics of pregnancies lost to follow-up identified by algorithm 4 stratified by number of pregnancy claims and by number of specific gestational codes.

| | | | ICD 9 Era | | ICD 10 Era | |
|---|---|---|---|---|---|---|
| Characteristic | **Num PNC = 1** | **Num PNC >1** | **No week-specific GA code** | **≥1 week-specific GA code** | **No week-specific GA code** | **≥1 week-specific GA code** |
| Total number of pregnancies identified, n | 1,241,541 | 1,740,520 | 2,007,735 | 2,186 | 531,537 | 325,753 |
| Number of pregnancies per person, % | | | | | | |
| 1 | 96.0 | 97.7 | 95.7 | 99.2 | 94.6 | 99.0 |
| 2 | 3.6 | 2.1 | 4.0 | 0.7 | 4.7 | 0.9 |
| ≥3 | 0.4 | 0.1 | 0.3 | 0.1 | 0.7 | 0.0 |
| Age, % * | | | | | | |
| <18 | 3.2 | 2.1 | 3.2 | 9.2 | 1.3 | 0.9 |
| 18-25 | 24.2 | 29.9 | 28.4 | 22.6 | 22.5 | 29.7 |
| 26-30 | 20.5 | 29.2 | 25.9 | 19.8 | 22.6 | 29.3 |
| 31-35 | 21.8 | 25.1 | 22.6 | 16.8 | 26.1 | 26.9 |
| 36+ | 30.4 | 13.7 | 20.0 | 31.6 | 27.5 | 13.2 |
| Region, % * | | | | | | |
| Northeast | 16.9 | 15.7 | 15.7 | 26.9 | 18.4 | 14.8 |
| North Central | 19.3 | 21.6 | 22.1 | 17.5 | 17.0 | 19.6 |
| South | 44.7 | 43.3 | 41.8 | 38.8 | 47.9 | 48.9 |
| West | 18.0 | 18.2 | 18.9 | 15.4 | 16.5 | 16.5 |
| Unknown | 1.1 | 1.2 | 1.5 | 1.5 | 0.3 | 0.2 |
| Employee Relationship, % * | | | | | | |
| Employee | 51.0 | 50.0 | 49.3 | 48.4 | 54.0 | 52.0 |
| Spouse | 32.4 | 34.3 | 35.1 | 31.6 | 30.5 | 29.8 |
| Child/Other | 16.6 | 15.7 | 15.6 | 19.9 | 15.5 | 18.2 |
| Used teratogenic medications, %[‡] | 1.1 | 0.5 | 0.7 | 2.1 | 0.9 | 0.4 |
| Chronic hypertension, % | 6.3 | 2.6 | 3.8 | 7.9 | 6.2 | 2.7 |
| Diabetes, % | 3.4 | 1.4 | 1.9 | 4.2 | 4.1 | 1.2 |
| Depression, % | 4.2 | 3.0 | 3.1 | 4.9 | 5.0 | 3.5 |
| Number of distinct pregnancy claims during pregnancy, %[†] | | | | | | |
| 1 | 100.0 | 0.0 | 41.9 | 44.7 | 60.7 | 8.2 |
| 2 | 0.0 | 24.8 | 14.4 | 9.7 | 17.0 | 10.6 |
| 3 | 0.0 | 17.2 | 10.2 | 6.5 | 8.5 | 12.2 |
| 4+ | 0.0 | 58.0 | 33.5 | 39.1 | 13.8 | 69.0 |

| | | | | | | |
|---|---|---|---|---|---|---|
| Number of distinct inpatient claims, %[‡] | | | | | | |
| 0 | 92.9 | 96.6 | 95.2 | 87.8 | 93.1 | 97.6 |
| 1 | 6.3 | 3.1 | 4.3 | 10.0 | 6.2 | 2.2 |
| 2 | 0.6 | 0.3 | 0.4 | 1.6 | 0.5 | 0.2 |
| 3 | 0.1 | 0.1 | 0.1 | 0.3 | 0.1 | 0.0 |
| 4+ | 0.1 | 0.0 | 0.0 | 0.3 | 0.1 | 0.0 |
| Number of distinct outpatient claims, %[‡] | | | | | | |
| 0 | 6.9 | 16.5 | 11.9 | 11.5 | 11.0 | 18.8 |
| 1 | 16.1 | 14.6 | 16.7 | 13.7 | 12.4 | 11.2 |
| 2 | 12.2 | 12.1 | 12.7 | 8.6 | 10.7 | 11.1 |
| 3 | 10.1 | 10.0 | 10.3 | 7.8 | 9.2 | 9.7 |
| 4+ | 54.7 | 46.8 | 48.3 | 58.4 | 56.8 | 49.2 |
| Number of distinct emergency claims, %[‡] | | | | | | |
| 0 | 81.1 | 83.1 | 82.9 | 78.8 | 81.8 | 80.5 |
| 1 | 13.0 | 11.3 | 12.0 | 14.2 | 11.9 | 12.0 |
| 2 | 3.5 | 3.3 | 3.1 | 4.2 | 3.7 | 4.2 |
| 3 | 1.2 | 1.2 | 1.1 | 1.6 | 1.4 | 1.6 |
| 4+ | 1.1 | 1.1 | 0.9 | 1.2 | 1.3 | 1.6 |
| Continuous insurance enrollment, % | | | | | | |
| 180 days before LMP through 30 days after end of pregnancy | 57.9 | 29.6 | 39.9 | 47.8 | 54.7 | 25.8 |
| 90 days before LMP through 30 days after end of pregnancy | 65.4 | 34.7 | 46.5 | 53.7 | 60.5 | 29.8 |
| LMP through 30 days after end of pregnancy | 74.4 | 40.1 | 53.9 | 60.8 | 67.5 | 33.8 |
| Continuous gestational age at index (weeks), median(IQR) | 9.0(9.0-9.0) | 9.0(8.0-11.0) | 9.0(9.0-10.0) | 9.0(9.0-10.0) | 9.0(9.0-12.0) | 8.0(6.0-11.0) |
| Categorized gestational age at index (weeks), % | | | | | | |
| 4-8 weeks | 1.1 | 31.4 | 14.9 | 7.4 | 11.0 | 55.1 |
| 9 weeks | 81.7 | 31.2 | 58.2 | 66.9 | 56.1 | 9.7 |
| 10-12 weeks | 9.3 | 21.4 | 14.9 | 6.3 | 21.5 | 16.8 |
| 13-20 weeks | 1.5 | 11.0 | 7.3 | 10.1 | 3.7 | 11.6 |
| 21+ weeks | 6.4 | 4.9 | 4.7 | 9.3 | 7.7 | 6.7 |
| Continuous gestational age at LTFU (weeks), median(IQR) | 9.0(9.0-9.0) | 21.0(12.0-28.0) | 12.0(9.0-21.0) | 12.0(9.0-28.0) | 10.0(9.0-13.0) | 21.0(15.0-29.0) |
| Gestational age at LTFU <20 weeks, % | 93.1 | 42.0 | 63.3 | 59.7 | 79.1 | 36.1 |

| | | | | | | |
|---|---|---|---|---|---|---|
| At least 1 gap in enrollment between the indexing pregnancy claim and loss to follow-up, % | 0.0 | 0.4 | 0.3 | 0.4 | 0.1 | 0.5 |
| Median (IQR) time to first gap (days) from indexing pregnancy claim | - | 41.0(19.0-71.0) | 41.0(19.0-71.0) | 49.5(13.5-77.5) | 31.5(15.0-61.0) | 43.0(20.0-75.0) |
| Cumulative incidence of disenrollment after LTFU, proportion (95% CI) | | | | | | |
| 30 days | 0.16 (0.16, 0.16) | 0.53 (0.53, 0.53) | 0.38 (0.38, 0.38) | 0.28 (0.26, 0.30) | 0.24 (0.24, 0.24) | 0.60 (0.60, 0.61) |
| 60 days | 0.22 (0.22, 0.22) | 0.70 (0.70, 0.70) | 0.51 (0.51, 0.51) | 0.38 (0.36, 0.40) | 0.32 (0.32, 0.33) | 0.78 (0.78, 0.78) |
| 90 days | 0.27 (0.27, 0.27) | 0.77 (0.77, 0.77) | 0.57 (0.57, 0.57) | 0.43 (0.41, 0.45) | 0.37 (0.36, 0.37) | 0.84 (0.84, 0.84) |
| 180 days | 0.35 (0.35, 0.35) | 0.82 (0.81, 0.82) | 0.63 (0.63, 0.63) | 0.51 (0.48, 0.53) | 0.44 (0.44, 0.44) | 0.88 (0.88, 0.88) |
| 286 days | 0.43 (0.43, 0.43) | 0.84 (0.84, 0.84) | 0.68 (0.68, 0.68) | 0.57 (0.55, 0.59) | 0.50 (0.50, 0.50) | 0.90 (0.90, 0.90) |
| Follow-up time (days) at which 50% of pregnancies have disenrolled after loss to follow-up | - | 27 | 57 | 169 | 281 | 22 |
| Indicator for how gestational age was assigned, % | | | | | | |
| Specific Gestational Age | 2.4 | 14.3 | 0.0 | 96.3 | 0.0 | 78.8 |
| Preterm or post-term codes | 0.1 | 0.2 | 0.2 | 0.2 | 0.1 | 0.0 |
| Trimester-specific codes | 13.1 | 55.1 | 38.5 | 3.4 | 45.1 | 21.2 |
| Prenatal care procedures | 3.0 | 7.9 | 8.2 | 0.0 | 1.5 | 0.0 |
| 9 Weeks at PNC | 81.4 | 22.5 | 53.1 | 0.0 | 53.3 | 0.0 |
| Specific GA Code Stratum, % | | | | | | |
| No specific GA Codes | 97.6 | 81.4 | 100.0 | 0.1 | 100.0 | 0.0 |
| One specific GA Code | 2.3 | 6.4 | 0.0 | 79.0 | 0.0 | 38.9 |
| Two Plus specific GA Codes | 0.1 | 12.2 | 0.0 | 20.9 | 0.0 | 61.1 |

PNC, pregnancy claim; GA, gestational age; LTFU, lost to follow-up. A total of 2,982,061 LTFU pregnancies were included in the pregnancy claims stratification analysis. 2,867,211 LTFU pregnancies were included in specific gestational codes stratification analysis, after excluding pregnancies that overlapped both ICD 9 and 10 eras.

* Age, region, and insurance holder were assessed at the LMP or the earliest month of enrollment when the age, region, and insurance holder information were available.

† Number of pregnancy claims were assessed between the LMP and date of pregnancy end or loss to follow-up. Longer pregnancies have more opportunity to accumulate prenatal encounters.

‡ Use of teratogenic drugs, comorbidities, and outpatient/inpatient/emergency encounters were assessed in 180 days before the LMP through 9 weeks after the LMP. Distinct number of claims was the number of unique dates for each type of claim. In the absence of continuous enrollment during this period, we assigned their exposure status as “unexposed” or 0 distinct drugs.

**Table S13.** Results from manual line-level claims review. Two reviewers were provided up to 6 months of claims from before and after an identified pregnancy. Reviewers were asked to determine whether they believed the person probably was or probably was not pregnant during an assigned window. Reviewers were then asked to indicate their level of confidence in the determination (confident or not confident). Results in this table show pregnancies were categorized according to whether the two assigned reviewers (1) agreed that this probably was a pregnancy, (2) agreed that this probably was not a pregnancy, or (3) disagreed as to whether the window was probably a pregnancy. We report counts and weighted percentages. Results are further stratified according to whether both reviewers were confident in their selection or at least one indicated not being confident.

| | | | | Agree probably pregnant | | | Agree probably not pregnant | | | Disagree | | |
|---|---|---|---|---|---|---|---|---|---|---|---|---|
| **Codes** | **ICD Era[†]** | **Total N** | **N selected** | **Total** | **Both Confident** | **≥1 Not confident** | **Total** | **Both Confident** | **≥1 Not confident** | **Total** | **Both Confident** | **≥1 Not confident** |
| Overall[*] | | 1,145,769 | 60 | 28 (41%) | 18 (43%) | 10 (57%) | 22 (46%) | 12 (62%) | 10 (38%) | 10 (13%) | 1 (6%) | 9 (94%) |
| 1 PNC, 0 GA codes | ICD-9 | 736,811 | 10 | 4 | 1 | 3 | 5 | 3[‡] | 2[‡] | 1 | 0 | 1 |
| | ICD-10 | 200,160 | 10 | 3 | 2 | 1 | 6 | 5[‡] | 1 | 1 | 0 | 1 |
| 1 PNC, ≥1 GA code, other than week-specific codes | ICD-9 | 103,669 | 10 | 6 | 5 | 1 | 3 | 0 | 3 | 1 | 0 | 1 |
| | ICD-10 | 81,284 | 10 | 4 | 2 | 2 | 1 | 1 | 0 | 5 | 1 | 4 |
| 1 PNC and ≥1 week-specific GA code | ICD-9 | 978 | 10 | 3 | 0 | 3 | 6 | 3 | 3 | 1 | 0 | 1 |
| | ICD-10 | 22,867 | 10 | 8 | 8[‡] | 0 | 1 | 0 | 1 | 1 | 0 | 1 |

PNC = pregnancy claim; GA = gestational age; ICD-9 = International Classification of Diseases, 9th Edition; ICD-10 = International Classification of Diseases, 10th Edition

* We report crude counts and weighted percentages across all pregnancies. Weights were constructed according to each pregnancies inverse probability of being sampled.

† The ICD-9 era included pregnancies with LMPs before January 1, 2015, while ICD-10 era included pregnancies with LMPs on or after January 1, 2016.

‡ At least one pregnancy in this subgroup had a missing value for confidence, which we assumed was “confident”. One reviewer did not assign a level of confidence for 4 pregnancies; upon post-discussion reflection, she indicated that these likely represented instances where she was very confident and accidentally skipped the question. For these cases, we have thus assumed that the level of confidence was “confident” but clearly indicated the affected cells.

**Table S14.** Consensus or majority results among pregnancies where reviewers disagreed. All reviewers examined and discussed the line-level claims for those pregnancies where the two original reviewers disagreed as to whether the person probably was or probably was not pregnant (n = 10). Below, we report final categorizations after discussion, according to whether consensus or majority agreed with the final classification and the group’s level of confidence in that assignment.

| | | **Consensus agree probably pregnant (n = 5)** | | **Consensus agree probably not pregnant (n = 4)** | | **Majority agree probably pregnant (n = 0)** | | **Majority agree probably not pregnant (n = 1)** | |
|---|---|---|---|---|---|---|---|---|---|
| **Pregnancy Information** | **ICD Era[†]** | **Confident** | **Not confident** | **Confident** | **Not confident** | **Confident** | **Not confident** | **Confident** | **Not confident** |
| Overall[*] (n = 10) | | 1 | 4 | 0 | 4 | 0 | 0 | 1 | 0 |
| 1 PNC, 0 GA codes | ICD-9 | 0 | 1 | 0 | 0 | 0 | 0 | 0 | 0 |
| | ICD-10 | 0 | 0 | 0 | 1 | 0 | 0 | 0 | 0 |
| 1 PNC, ≥1 GA code, other than week-specific codes | ICD-9 | 0 | 0 | 0 | 1 | 0 | 0 | 0 | 0 |
| | ICD-10 | 1 | 1 | 0 | 2 | 0 | 0 | 1 | 0 |
| 1 PNC and ≥1 week-specific GA code | ICD-9 | 0 | 1 | 0 | 0 | 0 | 0 | 0 | 0 |
| | ICD-10 | 0 | 0 | 0 | 0 | 0 | 0 | 0 | 0 |

PNC = pregnancy claim; GA = gestational age; ICD-9 = International Classification of Diseases, $9^{th}$ Edition; ICD-10 = International Classification of Diseases, $10^{th}$ Edition

[*] Counts do not include weighting according to selection probabilities.

† The ICD-9 era included pregnancies with LMPs before January 1, 2015, while ICD-10 era included pregnancies with LMPs on or after January 1, 2016.

**Table S15.** Evidence cited by at least one reviewer for their assigned pregnancy classification for the 60 manually reviewed pregnancies. A reviewer could select more than one piece of evidence to support their classification. For pregnancies where reviewers did not agree, we report the evidence cited by either consensus or by the majority decision.

| **Pregnancies Based on Agreement**<br>**Evidence Cited** | **N (%)** |
| --- | --- |
| Reviewers agreed probably pregnant | 28 |
| Disenrolled before the end of pregnancy | 16 (57%) |
| Apparent loss or termination | 7 (25%) |
| Erroneously split one pregnancy into two | 2 (7%) |
| Pregnancy outcome code observed | 1 (4%) |
| Provider associated with is claim likely to provide pregnancy care | 12 (28%) |
| Other | 11 (39%) |
| Reviewers agreed probably not pregnant | 22 |
| Postpartum claims flagged as a new pregnancy | 2 (9%) |
| Recent evidence that pregnancy unlikely | 8 (36%) |
| Preconception counseling flagged as a new pregnancy | 3 (14%) |
| Apparent miscode among complex care encounter | 15 (68%) |
| Other | 13 (59%) |
| Consensus probably pregnant | 5 |
| Disenrolled before the end of pregnancy | 1 (20%) |
| Apparent loss or termination | 2 (40%) |
| Erroneously split one pregnancy into two | 0 (0%) |
| Pregnancy outcome code observed | 0 (0%) |
| Provider associated with is claim likely to provide pregnancy care | 0 (0%) |
| Other | 2 (40%) |
| Consensus probably not pregnant | 5 |
| Postpartum claims flagged as a new pregnancy | 1 (20%) |
| Recent evidence that pregnancy unlikely | 0 (0%) |
| Preconception counseling flagged as a new pregnancy | 1 (0%) |
| Apparent miscode among complex care encounter | 2 (40%) |
| Other | 1 (20%) |

**Table S16.** Characteristics of pregnancy cohort identified by four algorithms among pregnancies with continuous insurance enrollment for at least 180 days prior to the last menstrual period (LMP)

| | Retrospective Algorithm | Prospective algorithms | | | |
|---|---|---|---|---|---|
| | | 1 | 2 | 3 | 4 |
| Total number of pregnancies identified, n | 5,070,789 | 7,173,662 | 7,179,927 | 7,182,495 | 7,182,527 |
| Age, % * | | | | | |
| <18 | 1.6 | 2.0 | 2.0 | 2.0 | 2.0 |
| 18-25 | 19.4 | 20.9 | 20.9 | 20.9 | 20.9 |
| 26-30 | 30.2 | 28.1 | 28.1 | 28.1 | 28.1 |
| 31-35 | 31.1 | 29.0 | 29.0 | 29.0 | 29.0 |
| 36+ | 17.7 | 19.9 | 20.0 | 20.0 | 20.0 |
| Region, % * | | | | | |
| Northeast | 16.2 | 16.2 | 16.2 | 16.2 | 16.2 |
| North Central | 22.8 | 22.2 | 22.2 | 22.2 | 22.2 |
| South | 41.0 | 41.6 | 41.6 | 41.6 | 41.6 |
| West | 19.2 | 19.0 | 19.0 | 19.0 | 19.0 |
| Unknown | 0.8 | 0.9 | 0.9 | 0.9 | 0.9 |
| Use of teratogenic drug in early pregnancy, % † | 0.6 | 0.7 | 0.7 | 0.7 | 0.7 |
| Number of distinct generic teratogenic drugs used, % | | | | | |
| 0 | 99.4 | 99.3 | 99.3 | 99.3 | 99.3 |
| 1 | 0.6 | 0.7 | 0.7 | 0.7 | 0.7 |
| 2 | 0.0 | 0.0 | 0.0 | 0.0 | 0.0 |
| 3 | 0.0 | 0.0 | 0.0 | 0.0 | 0.0 |
| 4 | 0.0 | 0.0 | 0.0 | 0.0 | 0.0 |
| Comorbidity, % | | | | | |
| Chronic hypertension | 3.1 | 3.8 | 3.8 | 3.8 | 3.8 |
| Pregestational diabetes | 1.2 | 1.7 | 1.7 | 1.7 | 1.7 |
| Depression | 3.7 | 4.0 | 4.0 | 4.0 | 4.0 |
| The pregnant person’s source of insurance, % * | | | | | |
| Main insurance holder | 51.7 | 50.9 | 50.9 | 50.9 | 50.9 |
| Spouse | 37.0 | 35.5 | 35.5 | 35.5 | 35.5 |
| Child/other | 11.3 | 13.6 | 13.6 | 13.6 | 13.6 |
| Number of distinct outpatient claims, % | | | | | |
| 0 | 5.0 | 5.4 | 5.4 | 5.4 | 5.4 |
| 1 | 8.2 | 9.2 | 9.2 | 9.2 | 9.2 |
| 2 | 10.4 | 10.9 | 10.8 | 10.8 | 10.8 |
| 3 | 10.7 | 10.7 | 10.7 | 10.7 | 10.7 |
| 4+ | 65.7 | 63.8 | 63.9 | 63.9 | 64.0 |
| Number of distinct inpatient claims, % | | | | | |
| 0 | 96.3 | 95.4 | 95.4 | 95.4 | 95.4 |
| 1 | 3.4 | 4.1 | 4.2 | 4.1 | 4.2 |
| 2 | 0.2 | 0.3 | 0.3 | 0.3 | 0.3 |
| 3 | 0.0 | 0.1 | 0.1 | 0.1 | 0.1 |
| 4+ | 0.0 | 0.0 | 0.0 | 0.0 | 0.0 |

| | | | | | |
|---|---|---|---|---|---|
| Number of distinct emergency claims, % | | | | | |
| 0 | 80.0 | 81.3 | 81.3 | 81.3 | 81.3 |
| 1 | 13.8 | 12.7 | 12.8 | 12.8 | 12.8 |
| 2 | 3.9 | 3.6 | 3.6 | 3.6 | 3.6 |
| 3 | 1.3 | 1.2 | 1.2 | 1.2 | 1.2 |
| 4+ | 1.1 | 1.1 | 1.1 | 1.1 | 1.1 |
| Number of distinct pregnancy claims during pregnancy, %[‡] | | | | | |
| 0 | 3.5 | 4.8 | 4.8 | 4.8 | 4.8 |
| 1 | 8.4 | 17.3 | 17.3 | 17.3 | 17.3 |
| 2 | 6.6 | 8.3 | 8.3 | 8.3 | 8.3 |
| 3 | 4.6 | 5.9 | 5.9 | 6.0 | 6.0 |
| 4+ | 77.0 | 63.7 | 63.7 | 63.7 | 63.7 |
| Continuous insurance enrollment, % | | | | | |
| 180 days before LMP through 9 weeks after LMP | 99.6 | 99.7 | 99.7 | 99.7 | 99.7 |
| 180 days before LMP through 30 days after end of pregnancy or LTFU | 95.2 | 87.5 | 87.5 | 87.5 | 87.5 |
| 90 days before LMP through 30 days after end of pregnancy or LTFU | 95.2 | 87.5 | 87.5 | 87.5 | 87.5 |
| LMP through 30 days after end of pregnancy or LTFU | 95.2 | 87.5 | 87.5 | 87.5 | 87.5 |

LTFU, lost to follow-up.

* Age, region, and insurance holder were assessed at the LMP or the earliest month of enrollment when the age, region, and insurance holder information were available.

† Use of teratogenic drugs, comorbidities, and outpatient/inpatient/emergency claims were assessed in 180 days before the LMP through 9 weeks after the LMP. Distinct number of claims was the number of unique dates for each type of claim. In the absence of continuous enrollment during this period, we assigned their exposure status as “unexposed” or 0 distinct drugs.

‡ Number of pregnancy claims were assessed between the LMP and date of pregnancy end or loss to follow-up. Longer pregnancies have more opportunity to accumulate prenatal encounters.

**Table S17.** Distribution of pregnancy outcomes and gestational age at the pregnancy outcome or loss to follow-up across the retrospective and prospective pregnancy identification algorithms among pregnancies with continuous insurance enrollment for at least 180 days prior to the last menstrual period (LMP)

| | Retrospective Algorithm | Prospective algorithms – all outcomes | | | | Prospective algorithms – excluding LTFU pregnancies | | | |
|---|---|---|---|---|---|---|---|---|---|
| | | 1 | 2 | 3 | 4 | 1 | 2 | 3 | 4 |
| Total number of pregnancies, n | 5,070,789 | 7,173,662 | 7,179,927 | 7,182,495 | 7,182,527 | 5,276,318 | 5,282,021 | 5,284,410 | 5,284,404 |
| Pregnancy outcome, % | | | | | | | | | |
| Live birth | 74.7 | 47.9 | 47.3 | 47.3 | 47.3 | 73.4 | 73.2 | 73.1 | 73.1 |
| Mixed live and stillbirth | 0.07 | 0.02 | 0.02 | 0.02 | 0.02 | 0.03 | 0.03 | 0.02 | 0.02 |
| Stillbirth | 0.3 | 0.5 | 0.4 | 0.3 | 0.3 | 0.7 | 0.5 | 0.4 | 0.4 |
| Unspecified abortion | 0.4 | 1.0 | 1.6 | 1.6 | 1.0 | 1.4 | 2.1 | 2.2 | 1.4 |
| Spontaneous abortion | 16.4 | 13.3 | 12.9 | 13.0 | 13.6 | 18.1 | 17.6 | 17.7 | 18.4 |
| Induced abortion | 5.5 | 3.4 | 3.4 | 3.4 | 3.4 | 4.6 | 4.7 | 4.7 | 4.6 |
| Ectopic or molar pregnancy | 2.6 | 1.3 | 1.4 | 1.4 | 1.5 | 1.7 | 1.9 | 1.9 | 2.0 |
| Uncategorized delivery | 0.0 | 6.1 | 6.5 | 6.4 | 6.4 | 0.0 | 0.0 | 0.0 | 0.0 |
| Lost to follow-up | 0.0 | 26.4 | 26.4 | 26.4 | 26.4 | 0.0 | 0.0 | 0.0 | 0.0 |
| Gestational age (weeks), % [†] | | | | | | | | | |
| ≤8 | 4.2 | 1.7 | 1.9 | 1.9 | 1.9 | 2.0 | 2.2 | 2.2 | 2.2 |
| 9-12 | 20.2 | 31.8 | 31.9 | 32.0 | 32.0 | 22.9 | 23.1 | 23.2 | 23.2 |
| 13-20 | 0.5 | 4.2 | 4.3 | 4.3 | 4.3 | 0.9 | 1.0 | 1.1 | 1.1 |
| 21-27 | 0.4 | 4.4 | 4.4 | 4.4 | 4.4 | 0.6 | 0.6 | 0.6 | 0.6 |
| 28-31 | 0.6 | 2.5 | 2.3 | 2.3 | 2.3 | 1.0 | 0.8 | 0.8 | 0.8 |
| 32-37 | 8.0 | 7.4 | 7.4 | 7.4 | 7.4 | 7.8 | 7.7 | 7.7 | 7.7 |
| 38-41 | 66.0 | 46.3 | 46.2 | 46.1 | 46.1 | 62.7 | 62.6 | 62.5 | 62.5 |
| ≥ 42 | 0.3 | 1.6 | 1.6 | 1.6 | 1.6 | 2.0 | 2.0 | 2.0 | 2.0 |

LTFU, lost to follow-up. The analysis grouped uncategorized deliveries among live births and excluded pregnancies ending in LTFU to facilitate comparison between the retrospective and prospective algorithms.

† Gestational age at pregnancy outcome or the date of lost to follow-up for unknown outcomes.

**Table S18.** Distribution of gestational age at the pregnancy outcome or lost to follow-up date, stratified by pregnancy outcome, across algorithms among pregnancies with continuous insurance enrollment for at least 180 days prior to the last menstrual period (LMP)

| | Retrospective Algorithm | Prospective algorithm | | | |
|---|---|---|---|---|---|
| | | 1 | 2 | 3 | 4 |
| Gestational age (weeks) by pregnancy outcome, % | | | | | |
| Live birth | | | | | |
| ≤8 | 0.0 | 0.0 | 0.0 | 0.0 | 0.0 |
| 9-12 | 0.0 | 0.0 | 0.0 | 0.0 | 0.0 |
| 13-20 | 0.0 | 0.0 | 0.0 | 0.0 | 0.0 |
| 21-27 | 0.4 | 0.6 | 0.5 | 0.5 | 0.5 |
| 28-31 | 0.5 | 0.7 | 0.7 | 0.7 | 0.7 |
| 32-37 | 10.6 | 10.6 | 10.2 | 10.2 | 10.2 |
| 38-41 | 88.2 | 85.5 | 86.0 | 86.0 | 86.0 |
| ≥ 42 | 0.3 | 2.6 | 2.6 | 2.6 | 2.6 |
| Mixed live and stillbirth | | | | | |
| ≤8 | 0.0 | 0.0 | 0.0 | 0.0 | 0.0 |
| 9-12 | 0.0 | 0.0 | 0.0 | 0.0 | 0.0 |
| 13-20 | 0.3 | 0.7 | 0.5 | 0.5 | 0.5 |
| 21-27 | 3.7 | 4.9 | 2.6 | 2.6 | 2.6 |
| 28-31 | 1.9 | 2.4 | 0.9 | 0.9 | 0.9 |
| 32-37 | 85.0 | 21.7 | 14.1 | 14.3 | 14.3 |
| 38-41 | 8.9 | 70.1 | 81.6 | 81.5 | 81.5 |
| ≥ 42 | 0.2 | 0.2 | 0.2 | 0.2 | 0.2 |
| Stillbirth | | | | | |
| ≤8 | 0.0 | 0.0 | 0.0 | 0.0 | 0.0 |
| 9-12 | 0.0 | 0.0 | 0.0 | 0.0 | 0.0 |
| 13-20 | 3.4 | 2.5 | 3.1 | 3.4 | 3.4 |
| 21-27 | 12.6 | 9.4 | 12.4 | 13.8 | 13.8 |
| 28-31 | 61.8 | 69.7 | 59.0 | 54.1 | 54.1 |
| 32-37 | 18.8 | 9.3 | 13.1 | 14.8 | 14.8 |
| 38-41 | 3.3 | 1.7 | 2.3 | 2.6 | 2.6 |
| ≥ 42 | 0.1 | 7.5 | 10.0 | 11.3 | 11.3 |
| Unspecified abortion | | | | | |
| ≤8 | 4.2 | 0.2 | 0.6 | 0.6 | 0.2 |
| 9-12 | 92.7 | 99.6 | 94.9 | 94.9 | 99.6 |
| 13-20 | 2.7 | 0.1 | 4.2 | 4.2 | 0.1 |
| 21-27 | 0.4 | 0.0 | 0.3 | 0.3 | 0.0 |
| 28-31 | 0.0 | 0.0 | 0.0 | 0.0 | 0.0 |
| 32-37 | 0.0 | 0.0 | 0.0 | 0.0 | 0.0 |
| 38-41 | 0.0 | 0.0 | 0.0 | 0.0 | 0.0 |
| ≥ 42 | 0.0 | 0.0 | 0.0 | 0.0 | 0.0 |
| Spontaneous abortion | | | | | |
| ≤8 | 8.1 | 1.6 | 1.6 | 1.6 | 1.6 |
| 9-12 | 89.9 | 93.8 | 93.5 | 93.5 | 93.2 |
| 13-20 | 2.0 | 4.6 | 4.9 | 4.9 | 5.1 |
| 21-27 | 0.0 | 0.0 | 0.0 | 0.0 | 0.0 |
| 28-31 | 0.0 | 0.0 | 0.0 | 0.0 | 0.0 |
| 32-37 | 0.0 | 0.0 | 0.0 | 0.0 | 0.0 |

| | | | | | |
| --- | --- | --- | --- | --- | --- |
| 38-41 | 0.0 | 0.0 | 0.0 | 0.0 | 0.0 |
| ≥ 42 | 0.0 | 0.0 | 0.0 | 0.0 | 0.0 |
| Induced abortion | | | | | |
| ≤8 | 3.7 | 0.5 | 0.5 | 0.5 | 0.5 |
| 9-12 | 94.0 | 97.7 | 97.7 | 97.7 | 97.7 |
| 13-20 | 1.8 | 1.4 | 1.4 | 1.4 | 1.4 |
| 21-27 | 0.5 | 0.3 | 0.4 | 0.4 | 0.4 |
| 28-31 | 0.0 | 0.0 | 0.0 | 0.0 | 0.0 |
| 32-37 | 0.0 | 0.0 | 0.0 | 0.0 | 0.0 |
| 38-41 | 0.0 | 0.0 | 0.0 | 0.0 | 0.0 |
| ≥ 42 | 0.0 | 0.0 | 0.0 | 0.0 | 0.0 |
| Uncategorized delivery | | | | | |
| ≤8 | 100.0 | 96.3 | 95.7 | 95.7 | 95.1 |
| 9-12 | 0.0 | 3.1 | 3.8 | 3.8 | 4.3 |
| 13-20 | 0.0 | 0.4 | 0.4 | 0.4 | 0.5 |
| 21-27 | 0.0 | 0.1 | 0.1 | 0.1 | 0.1 |
| 28-31 | 0.0 | 0.0 | 0.0 | 0.0 | 0.0 |
| 32-37 | 0.0 | 0.0 | 0.0 | 0.0 | 0.0 |
| 38-41 | 0.0 | 0.0 | 0.0 | 0.0 | 0.0 |
| ≥ 42 | 0.0 | 0.0 | 0.0 | 0.0 | 0.0 |
| Ectopic or molar pregnancy | | | | | |
| ≤8 | - | 0.0 | 0.0 | 0.0 | 0.0 |
| 9-12 | - | 0.0 | 0.0 | 0.0 | 0.0 |
| 13-20 | - | 0.1 | 0.1 | 0.1 | 0.1 |
| 21-27 | - | 1.2 | 1.5 | 1.5 | 1.5 |
| 28-31 | - | 1.0 | 1.1 | 1.1 | 1.1 |
| 32-37 | - | 10.5 | 12.8 | 12.8 | 12.8 |
| 38-41 | - | 84.5 | 81.8 | 81.8 | 81.8 |
| ≥ 42 | - | 2.8 | 2.7 | 2.7 | 2.7 |
| Lost to follow-up | | | | | |
| ≤8 | - | 1.0 | 1.0 | 1.0 | 1.0 |
| 9-12 | - | 56.6 | 56.6 | 56.6 | 56.6 |
| 13-20 | - | 13.3 | 13.3 | 13.3 | 13.3 |
| 21-27 | - | 15.0 | 15.0 | 15.0 | 15.0 |
| 28-31 | - | 6.5 | 6.5 | 6.5 | 6.5 |
| 32-37 | - | 6.3 | 6.3 | 6.3 | 6.3 |
| 38-41 | - | 0.6 | 0.6 | 0.6 | 0.6 |
| ≥ 42 | - | 0.7 | 0.7 | 0.7 | 0.7 |

Gestational age at pregnancy outcome or the date of loss to follow-up.

**Table S19.** Agreement of pregnancy outcomes identified by overlapping pregnancies across algorithms among pregnancies with continuous insurance enrollment for at least 180 days prior to the last menstrual period (LMP)

| | | | Retrospective Algorithm | | | | | | |
|---|---|---|---|---|---|---|---|---|---|
| | | | LB | SB | MLS | SAB | IAB | UAB | EM |
| Prospective Algorithms | Algorithm 1 | Live birth (LB) | 90.0 | 20.7 | 66.0 | 0.3 | 0.2 | 0.9 | 0.2 |
| | | Stillbirth (SB) | 0.0 | 78.8 | 3.3 | 1.9 | 0.6 | 4.4 | 0.3 |
| | | Mixed live and stillbirth (MLS) | 0.0 | 0.1 | 17.8 | 0.0 | 0.0 | 0.0 | 0.0 |
| | | Spontaneous abortion (SAB) | 0.0 | 0.0 | 0.0 | 95.8 | 12.2 | 80.1 | 35.0 |
| | | Induced abortion (IAB) | 0.0 | 0.0 | 0.0 | 0.1 | 81.8 | 0.1 | 1.5 |
| | | Unspecified abortion (UAB) | 0.0 | 0.0 | 0.0 | 0.0 | 4.0 | 2.3 | 0.7 |
| | | Ectopic or molar pregnancy (EM) | 0.0 | 0.0 | 0.0 | 0.0 | 0.0 | 8.8 | 60.9 |
| | | Uncategorized delivery (UDL) | 9.4 | 0.1 | 12.4 | 1.5 | 1.1 | 2.4 | 0.9 |
| | | Lost to follow-up (LTFU) | 0.6 | 0.4 | 0.4 | 0.3 | 0.1 | 0.9 | 0.4 |
| | Algorithm 2 | Live birth (LB) | 89.3 | 0.0 | 40.7 | 0.2 | 0.1 | 0.5 | 0.1 |
| | | Stillbirth (SB) | 0.0 | 78.6 | 3.3 | 0.8 | 0.2 | 2.9 | 0.2 |
| | | Mixed live and stillbirth (MLS) | 0.0 | 0.0 | 9.6 | 0.0 | 0.0 | 0.0 | 0.0 |
| | | Spontaneous abortion (SAB) | 0.0 | 0.1 | 0.1 | 95.8 | 4.5 | 59.5 | 27.8 |
| | | Induced abortion (IAB) | 0.0 | 0.1 | 0.0 | 0.1 | 82.4 | 0.2 | 1.5 |
| | | Unspecified abortion (UAB) | 0.0 | 0.0 | 0.0 | 1.6 | 12.2 | 23.1 | 1.6 |
| | | Ectopic or molar pregnancy (EM) | 0.0 | 0.0 | 0.0 | 0.1 | 0.0 | 10.9 | 67.7 |
| | | Uncategorized delivery (UDL) | 10.1 | 20.7 | 46.0 | 1.1 | 0.5 | 2.2 | 0.7 |
| | | Lost to follow-up (LTFU) | 0.6 | 0.4 | 0.4 | 0.3 | 0.1 | 0.9 | 0.4 |
| | Algorithm 3 | Live birth (LB) | 89.3 | 0.0 | 40.7 | 0.1 | 0.1 | 0.4 | 0.1 |
| | | Stillbirth (SB) | 0.0 | 78.5 | 3.3 | 0.6 | 0.2 | 2.6 | 0.1 |
| | | Mixed live and stillbirth (MLS) | 0.0 | 0.0 | 9.6 | 0.0 | 0.0 | 0.0 | 0.0 |
| | | Spontaneous abortion (SAB) | 0.0 | 0.2 | 0.1 | 96.5 | 4.6 | 60.3 | 28.0 |
| | | Induced abortion (IAB) | 0.0 | 0.1 | 0.0 | 0.1 | 82.4 | 0.2 | 1.5 |
| | | Unspecified abortion (UAB) | 0.0 | 0.0 | 0.0 | 1.6 | 12.2 | 23.1 | 1.6 |
| | | Ectopic or molar pregnancy (EM) | 0.0 | 0.0 | 0.0 | 0.1 | 0.0 | 10.8 | 67.7 |
| | | Uncategorized delivery (UDL) | 10.1 | 20.7 | 45.9 | 0.8 | 0.4 | 1.7 | 0.6 |
| | | Lost to follow-up (LTFU) | 0.6 | 0.4 | 0.4 | 0.3 | 0.1 | 0.8 | 0.4 |
| | Algorithm 4 | Live birth (LB) | 89.3 | 0.0 | 40.7 | 0.1 | 0.1 | 0.4 | 0.1 |
| | | Stillbirth (SB) | 0.0 | 78.5 | 3.3 | 0.6 | 0.2 | 2.6 | 0.1 |
| | | Mixed live and stillbirth (MLS) | 0.0 | 0.0 | 9.6 | 0.0 | 0.0 | 0.0 | 0.0 |
| | | Spontaneous abortion (SAB) | 0.0 | 0.3 | 0.1 | 98.0 | 12.8 | 82.7 | 26.3 |
| | | Induced abortion (IAB) | 0.0 | 0.1 | 0.0 | 0.1 | 82.3 | 0.1 | 1.4 |
| | | Unspecified abortion (UAB) | 0.0 | 0.0 | 0.0 | 0.0 | 4.0 | 0.1 | 0.4 |
| | | Ectopic or molar pregnancy (EM) | 0.0 | 0.0 | 0.0 | 0.1 | 0.0 | 11.5 | 70.7 |
| | | Uncategorized delivery (UDL) | 10.1 | 20.7 | 45.9 | 0.8 | 0.4 | 1.7 | 0.6 |
| | | Lost to follow-up (LTFU) | 0.6 | 0.4 | 0.4 | 0.3 | 0.1 | 0.8 | 0.4 |

Pregnancies from retrospective and one of the prospective algorithms that overlapped by at least one day and matched one-to-one were included in the table. The retrospective algorithm was treated as the reference. For each outcome category in the reference algorithm, agreement was calculated as the number of pregnancies with the same outcome from the prospective algorithm divided by the total number in the reference category. Agreement was reported as a percentage. Unknown deliveries were grouped with live births in the retrospective algorithm.

**Table S20.** Characteristics of pregnancy cohort identified by four algorithms among pregnancies with continuous insurance enrollment for at least 180 days prior to the last menstrual period (LMP) through 307 days after the LMP

| | Retrospective Algorithm | Prospective algorithms | | | |
|---|---|---|---|---|---|
| | | 1 | 2 | 3 | 4 |
| Total number of pregnancies identified, n | 4,548,509 | 5,517,534 | 5,520,124 | 5,520,852 | 5,520,770 |
| Age, % * | | | | | |
| <18 | 1.6 | 2.1 | 2.1 | 2.1 | 2.1 |
| 18-25 | 18.8 | 19.3 | 19.3 | 19.3 | 19.3 |
| 26-30 | 30.4 | 28.0 | 28.0 | 28.0 | 28.0 |
| 31-35 | 31.5 | 29.8 | 29.8 | 29.8 | 29.8 |
| 36+ | 17.6 | 20.8 | 20.9 | 20.9 | 20.9 |
| Region, % * | | | | | |
| Northeast | 15.9 | 16.0 | 16.0 | 16.0 | 16.0 |
| North Central | 22.9 | 22.4 | 22.4 | 22.4 | 22.4 |
| South | 41.1 | 41.6 | 41.6 | 41.6 | 41.6 |
| West | 19.3 | 19.2 | 19.2 | 19.2 | 19.2 |
| Unknown | 0.8 | 0.8 | 0.8 | 0.8 | 0.8 |
| Use of teratogenic drug in early pregnancy, % † | 0.6 | 0.7 | 0.7 | 0.7 | 0.7 |
| Number of distinct generic teratogenic drugs used, % | | | | | |
| 0 | 99.4 | 99.3 | 99.3 | 99.3 | 99.3 |
| 1 | 0.6 | 0.7 | 0.7 | 0.7 | 0.7 |
| 2 | 0.0 | 0.0 | 0.0 | 0.0 | 0.0 |
| 3 | 0.0 | 0.0 | 0.0 | 0.0 | 0.0 |
| 4 | 0.0 | 0.0 | 0.0 | 0.0 | 0.0 |
| Comorbidity, % | | | | | |
| Chronic hypertension | 3.0 | 3.9 | 3.9 | 3.9 | 3.9 |
| Pregestational diabetes | 1.2 | 1.8 | 1.8 | 1.8 | 1.8 |
| Depression | 3.7 | 4.0 | 4.0 | 4.0 | 4.0 |
| The pregnant person’s source of insurance, % * | | | | | |
| Main insurance holder | 51.3 | 50.8 | 50.8 | 50.8 | 50.8 |
| Spouse | 37.7 | 36.7 | 36.7 | 36.7 | 36.7 |
| Child/other | 11.0 | 12.6 | 12.6 | 12.6 | 12.6 |
| Number of distinct outpatient claims, % | | | | | |
| 0 | 5.1 | 5.4 | 5.3 | 5.3 | 5.3 |
| 1 | 8.3 | 8.9 | 8.9 | 8.8 | 8.8 |
| 2 | 10.5 | 10.7 | 10.7 | 10.7 | 10.7 |
| 3 | 10.7 | 10.6 | 10.6 | 10.6 | 10.6 |
| 4+ | 65.3 | 64.4 | 64.5 | 64.5 | 64.5 |
| Number of distinct inpatient claims, % | | | | | |
| 0 | 96.5 | 95.5 | 95.5 | 95.5 | 95.5 |
| 1 | 3.3 | 4.1 | 4.1 | 4.1 | 4.1 |
| 2 | 0.2 | 0.3 | 0.3 | 0.3 | 0.3 |
| 3 | 0.0 | 0.1 | 0.1 | 0.1 | 0.1 |
| 4+ | 0.0 | 0.0 | 0.0 | 0.0 | 0.0 |

| | | | | | |
| --- | --- | --- | --- | --- | --- |
| Number of distinct emergency claims, % | | | | | |
| 0 | 81.0 | 82.0 | 81.9 | 81.9 | 81.9 |
| 1 | 13.2 | 12.4 | 12.5 | 12.5 | 12.5 |
| 2 | 3.7 | 3.4 | 3.5 | 3.5 | 3.5 |
| 3 | 1.2 | 1.2 | 1.2 | 1.2 | 1.2 |
| 4+ | 1.0 | 1.0 | 1.0 | 1.0 | 1.0 |
| Number of distinct pregnancy claims during pregnancy, %[‡] | | | | | |
| 0 | 2.9 | 4.9 | 4.9 | 4.9 | 4.9 |
| 1 | 7.1 | 15.3 | 15.3 | 15.3 | 15.3 |
| 2 | 5.6 | 6.5 | 6.5 | 6.5 | 6.5 |
| 3 | 4.0 | 4.3 | 4.3 | 4.3 | 4.3 |
| 4+ | 80.4 | 69.0 | 69.0 | 69.0 | 69.0 |
| Continuous insurance enrollment, % | | | | | |
| 180 days before LMP through 9 weeks after LMP | 100.0 | 100.0 | 100.0 | 100.0 | 100.0 |
| 180 days before LMP through 30 days after end of pregnancy or LTFU | 99.9 | 99.8 | 99.8 | 99.8 | 99.8 |
| 90 days before LMP through 30 days after end of pregnancy or LTFU | 99.9 | 99.8 | 99.8 | 99.8 | 99.8 |
| LMP through 30 days after end of pregnancy or LTFU | 99.9 | 99.8 | 99.8 | 99.8 | 99.8 |

LTFU, lost to follow-up.

* Age, region, and insurance holder were assessed at the LMP or the earliest month of enrollment when the age, region, and insurance holder information were available.

† Use of teratogenic drugs, comorbidities, and outpatient/inpatient/emergency claims were assessed in 180 days before the LMP through 9 weeks after the LMP. Distinct number of claims was the number of unique dates for each type of claim.

‡ Number of pregnancy claims were assessed between the LMP and date of pregnancy end or loss to follow-up. Longer pregnancies have more opportunity to accumulate prenatal encounters.

**Table S21.** Distribution of pregnancy outcomes and gestational age at the pregnancy outcome or loss to follow-up across the retrospective and prospective pregnancy identification algorithms among pregnancies with continuous insurance enrollment for at least 180 days prior to the last menstrual period (LMP) through 307 days after the LMP

| | Retrospective Algorithm | Prospective algorithms – all outcomes | | | | Prospective algorithms – excluding LTFU pregnancies | | | |
|---|---|---|---|---|---|---|---|---|---|
| | | 1 | 2 | 3 | 4 | 1 | 2 | 3 | 4 |
| Total number of pregnancies, n | 4,548,509 | 5,517,534 | 5,520,124 | 5,520,852 | 5,520,770 | 4,743,997 | 4,746,093 | 4,746,673 | 4,746,563 |
| Pregnancy outcome, % | | | | | | | | | |
| Live birth | 78.7 | 59.2 | 58.6 | 58.6 | 58.6 | 77.5 | 77.3 | 77.2 | 77.2 |
| Mixed live and stillbirth | 0.08 | 0.03 | 0.02 | 0.02 | 0.02 | 0.03 | 0.03 | 0.03 | 0.03 |
| Stillbirth | 0.3 | 0.6 | 0.4 | 0.4 | 0.4 | 0.7 | 0.5 | 0.4 | 0.4 |
| Unspecified abortion | 0.3 | 1.0 | 1.6 | 1.6 | 1.0 | 1.2 | 1.9 | 1.9 | 1.2 |
| Spontaneous abortion | 13.9 | 13.2 | 12.8 | 12.9 | 13.5 | 15.4 | 14.9 | 15.0 | 15.7 |
| Induced abortion | 4.6 | 3.3 | 3.3 | 3.3 | 3.3 | 3.9 | 3.9 | 3.9 | 3.9 |
| Ectopic or molar pregnancy | 2.1 | 1.2 | 1.3 | 1.3 | 1.4 | 1.4 | 1.5 | 1.5 | 1.6 |
| Uncategorized delivery | 0.0 | 7.5 | 7.9 | 7.8 | 7.8 | 0.0 | 0.0 | 0.0 | 0.0 |
| Lost to follow-up | 0.0 | 14.0 | 14.0 | 14.0 | 14.0 | 0.0 | 0.0 | 0.0 | 0.0 |
| Gestational age (weeks), % [†] | | | | | | | | | |
| ≤8 | 3.5 | 1.5 | 1.6 | 1.6 | 1.7 | 1.6 | 1.7 | 1.7 | 1.8 |
| 9-12 | 17.0 | 27.4 | 27.6 | 27.7 | 27.6 | 19.4 | 19.5 | 19.6 | 19.6 |
| 13-20 | 0.4 | 1.5 | 1.6 | 1.6 | 1.6 | 0.8 | 0.9 | 0.9 | 0.9 |
| 21-27 | 0.3 | 1.3 | 1.3 | 1.3 | 1.3 | 0.5 | 0.5 | 0.5 | 0.5 |
| 28-31 | 0.5 | 1.3 | 1.1 | 1.0 | 1.0 | 1.0 | 0.8 | 0.8 | 0.8 |
| 32-37 | 8.3 | 7.7 | 7.6 | 7.6 | 7.6 | 8.1 | 8.0 | 8.0 | 8.0 |
| 38-41 | 69.7 | 57.2 | 57.2 | 57.1 | 57.1 | 66.4 | 66.4 | 66.3 | 66.3 |
| ≥ 42 | 0.3 | 2.1 | 2.0 | 2.0 | 2.0 | 2.2 | 2.1 | 2.1 | 2.1 |

LTFU, lost to follow-up. The analysis grouped uncategorized deliveries among live births and excluded pregnancies ending in LTFU to facilitate comparison between the retrospective and prospective algorithms.

† Gestational age at pregnancy outcome or the date of lost to follow-up for unknown outcomes.

**Table S22.** Distribution of gestational age at the pregnancy outcome or lost to follow-up date, stratified by pregnancy outcome, across algorithms among pregnancies with continuous insurance enrollment for at least 180 days prior to the last menstrual period (LMP) through 307 days after the LMP.

| | Retrospective Algorithm | Prospective algorithm | | | |
|---|---|---|---|---|---|
| | | 1 | 2 | 3 | 4 |
| Gestational age (weeks) by pregnancy outcome, % | | | | | |
| Live birth | | | | | |
| ≤8 | 0.0 | 0.0 | 0.0 | 0.0 | 0.0 |
| 9-12 | 0.0 | 0.0 | 0.0 | 0.0 | 0.0 |
| 13-20 | 0.0 | 0.0 | 0.0 | 0.0 | 0.0 |
| 21-27 | 0.3 | 0.5 | 0.5 | 0.5 | 0.5 |
| 28-31 | 0.4 | 0.7 | 0.6 | 0.6 | 0.6 |
| 32-37 | 10.3 | 10.4 | 10.0 | 10.0 | 10.0 |
| 38-41 | 88.5 | 85.7 | 86.2 | 86.3 | 86.3 |
| ≥ 42 | 0.3 | 2.7 | 2.7 | 2.7 | 2.7 |
| Mixed live and stillbirth | | | | | |
| ≤8 | 0.0 | 0.0 | 0.0 | 0.0 | 0.0 |
| 9-12 | 0.0 | 0.0 | 0.0 | 0.0 | 0.0 |
| 13-20 | 0.3 | 0.7 | 0.5 | 0.6 | 0.6 |
| 21-27 | 3.6 | 4.4 | 2.2 | 2.2 | 2.2 |
| 28-31 | 1.9 | 2.3 | 0.9 | 0.9 | 0.9 |
| 32-37 | 84.9 | 21.4 | 13.9 | 14.0 | 14.0 |
| 38-41 | 9.2 | 71.0 | 82.2 | 82.1 | 82.1 |
| ≥ 42 | 0.2 | 0.3 | 0.2 | 0.2 | 0.2 |
| Stillbirth | | | | | |
| ≤8 | 0.0 | 0.0 | 0.0 | 0.0 | 0.0 |
| 9-12 | 0.0 | 0.0 | 0.0 | 0.0 | 0.0 |
| 13-20 | 3.3 | 2.4 | 3.0 | 3.3 | 3.3 |
| 21-27 | 12.2 | 9.1 | 11.9 | 13.2 | 13.2 |
| 28-31 | 61.2 | 68.9 | 57.9 | 53.0 | 53.0 |
| 32-37 | 19.6 | 9.7 | 13.6 | 15.3 | 15.3 |
| 38-41 | 3.6 | 1.8 | 2.5 | 2.9 | 2.9 |
| ≥ 42 | 0.1 | 8.2 | 11.0 | 12.3 | 12.3 |
| Unspecified abortion | | | | | |
| ≤8 | 4.0 | 0.2 | 0.6 | 0.6 | 0.2 |
| 9-12 | 92.6 | 99.6 | 94.6 | 94.6 | 99.6 |
| 13-20 | 2.9 | 0.1 | 4.4 | 4.4 | 0.1 |
| 21-27 | 0.4 | 0.0 | 0.4 | 0.4 | 0.0 |
| 28-31 | 0.0 | 0.0 | 0.0 | 0.0 | 0.0 |
| 32-37 | 0.0 | 0.1 | 0.0 | 0.0 | 0.1 |
| 38-41 | 0.0 | 0.0 | 0.0 | 0.0 | 0.0 |
| ≥ 42 | 0.0 | 0.0 | 0.0 | 0.0 | 0.0 |
| Spontaneous abortion | | | | | |
| ≤8 | 8.2 | 1.6 | 1.7 | 1.7 | 1.6 |
| 9-12 | 89.7 | 93.6 | 93.2 | 93.2 | 92.9 |
| 13-20 | 2.1 | 4.8 | 5.1 | 5.1 | 5.4 |
| 21-27 | 0.0 | 0.0 | 0.0 | 0.0 | 0.0 |
| 28-31 | 0.0 | 0.0 | 0.0 | 0.0 | 0.0 |

| | | | | | |
|---|---|---|---|---|---|
| 32-37 | 0.0 | 0.0 | 0.0 | 0.0 | 0.0 |
| 38-41 | 0.0 | 0.0 | 0.0 | 0.0 | 0.0 |
| ≥ 42 | 0.0 | 0.0 | 0.0 | 0.0 | 0.0 |
| Induced abortion | | | | | |
| ≤8 | 3.7 | 0.6 | 0.6 | 0.6 | 0.6 |
| 9-12 | 93.7 | 97.5 | 97.4 | 97.4 | 97.4 |
| 13-20 | 2.1 | 1.5 | 1.5 | 1.5 | 1.5 |
| 21-27 | 0.5 | 0.4 | 0.4 | 0.4 | 0.4 |
| 28-31 | 0.0 | 0.0 | 0.0 | 0.0 | 0.0 |
| 32-37 | 0.0 | 0.0 | 0.0 | 0.0 | 0.0 |
| 38-41 | 0.0 | 0.0 | 0.0 | 0.0 | 0.0 |
| ≥ 42 | 0.0 | 0.0 | 0.0 | 0.0 | 0.0 |
| Uncategorized delivery | | | | | |
| ≤8 | 100.0 | 96.9 | 96.1 | 96.1 | 95.4 |
| 9-12 | 0.0 | 2.8 | 3.5 | 3.5 | 4.2 |
| 13-20 | 0.0 | 0.3 | 0.3 | 0.3 | 0.3 |
| 21-27 | 0.0 | 0.1 | 0.1 | 0.1 | 0.1 |
| 28-31 | 0.0 | 0.0 | 0.0 | 0.0 | 0.0 |
| 32-37 | 0.0 | 0.0 | 0.0 | 0.0 | 0.0 |
| 38-41 | 0.0 | 0.0 | 0.0 | 0.0 | 0.0 |
| ≥ 42 | 0.0 | 0.0 | 0.0 | 0.0 | 0.0 |
| Ectopic or molar pregnancy | | | | | |
| ≤8 | - | 0.0 | 0.0 | 0.0 | 0.0 |
| 9-12 | - | 0.0 | 0.0 | 0.0 | 0.0 |
| 13-20 | - | 0.0 | 0.1 | 0.1 | 0.1 |
| 21-27 | - | 1.0 | 1.3 | 1.2 | 1.2 |
| 28-31 | - | 0.9 | 1.0 | 1.0 | 1.0 |
| 32-37 | - | 10.3 | 12.5 | 12.6 | 12.6 |
| 38-41 | - | 85.1 | 82.4 | 82.3 | 82.3 |
| ≥ 42 | - | 2.8 | 2.7 | 2.7 | 2.7 |
| Lost to follow-up | | | | | |
| ≤8 | - | 1.0 | 1.0 | 1.0 | 1.0 |
| 9-12 | - | 77.0 | 77.0 | 77.0 | 77.0 |
| 13-20 | - | 5.8 | 5.8 | 5.8 | 5.8 |
| 21-27 | - | 6.0 | 6.0 | 6.0 | 6.0 |
| 28-31 | - | 2.7 | 2.7 | 2.7 | 2.7 |
| 32-37 | - | 5.2 | 5.2 | 5.2 | 5.2 |
| 38-41 | - | 0.8 | 0.8 | 0.8 | 0.8 |
| ≥ 42 | - | 1.5 | 1.5 | 1.5 | 1.5 |

Gestational age at pregnancy outcome or the date of loss to follow-up.

**Table S23.** Agreement of pregnancy outcomes identified by overlapping pregnancies across algorithms among pregnancies with continuous insurance enrollment for at least 180 days prior to the last menstrual period (LMP) through 307 days after the LMP.

| | | | Retrospective Algorithm | | | | | | |
|---|---|---|---|---|---|---|---|---|---|
| | | | LB | SB | MLS | SAB | IAB | UAB | EM |
| Prospective Algorithms | Algorithm 1 | Live birth (LB) | 90.5 | 20.9 | 66.2 | 0.3 | 0.2 | 1.1 | 0.2 |
| | | Stillbirth (SB) | 0.0 | 78.9 | 3.3 | 2.0 | 0.6 | 4.8 | 0.4 |
| | | Mixed live and stillbirth (MLS) | 0.0 | 0.1 | 18.0 | 0.0 | 0.0 | 0.0 | 0.0 |
| | | Spontaneous abortion (SAB) | 0.0 | 0.0 | 0.0 | 95.9 | 12.4 | 80.9 | 36.1 |
| | | Induced abortion (IAB) | 0.0 | 0.0 | 0.0 | 0.1 | 81.7 | 0.1 | 1.6 |
| | | Unspecified abortion (UAB) | 0.0 | 0.0 | 0.0 | 0.0 | 3.9 | 2.4 | 0.7 |
| | | Ectopic or molar pregnancy (EM) | 0.0 | 0.0 | 0.0 | 0.0 | 0.0 | 8.0 | 59.9 |
| | | Uncategorized delivery (UDL) | 9.4 | 0.0 | 12.6 | 1.6 | 1.2 | 2.5 | 0.9 |
| | | Lost to follow-up (LTFU) | 0.0 | 0.0 | 0.0 | 0.0 | 0.1 | 0.2 | 0.1 |
| | Algorithm 2 | Live birth (LB) | 89.8 | 0.0 | 40.7 | 0.2 | 0.1 | 0.5 | 0.1 |
| | | Stillbirth (SB) | 0.0 | 78.8 | 3.3 | 0.9 | 0.2 | 3.1 | 0.2 |
| | | Mixed live and stillbirth (MLS) | 0.0 | 0.0 | 9.7 | 0.0 | 0.0 | 0.0 | 0.0 |
| | | Spontaneous abortion (SAB) | 0.0 | 0.1 | 0.0 | 96.0 | 4.6 | 59.3 | 28.7 |
| | | Induced abortion (IAB) | 0.0 | 0.1 | 0.0 | 0.1 | 82.2 | 0.2 | 1.5 |
| | | Unspecified abortion (UAB) | 0.0 | 0.0 | 0.0 | 1.7 | 12.3 | 24.2 | 1.7 |
| | | Ectopic or molar pregnancy (EM) | 0.0 | 0.0 | 0.0 | 0.1 | 0.0 | 10.1 | 67.0 |
| | | Uncategorized delivery (UDL) | 10.1 | 21.0 | 46.4 | 1.2 | 0.5 | 2.3 | 0.7 |
| | | Lost to follow-up (LTFU) | 0.0 | 0.0 | 0.0 | 0.0 | 0.0 | 0.2 | 0.1 |
| | Algorithm 3 | Live birth (LB) | 89.8 | 0.0 | 40.7 | 0.1 | 0.1 | 0.4 | 0.1 |
| | | Stillbirth (SB) | 0.0 | 78.7 | 3.2 | 0.6 | 0.2 | 2.9 | 0.1 |
| | | Mixed live and stillbirth (MLS) | 0.0 | 0.0 | 9.7 | 0.0 | 0.0 | 0.0 | 0.0 |
| | | Spontaneous abortion (SAB) | 0.0 | 0.2 | 0.0 | 96.6 | 4.6 | 60.1 | 28.9 |
| | | Induced abortion (IAB) | 0.0 | 0.1 | 0.0 | 0.1 | 82.2 | 0.2 | 1.5 |
| | | Unspecified abortion (UAB) | 0.0 | 0.0 | 0.0 | 1.7 | 12.4 | 24.3 | 1.7 |
| | | Ectopic or molar pregnancy (EM) | 0.0 | 0.0 | 0.0 | 0.1 | 0.0 | 10.1 | 66.9 |
| | | Uncategorized delivery (UDL) | 10.1 | 20.9 | 46.4 | 0.8 | 0.4 | 1.8 | 0.6 |
| | | Lost to follow-up (LTFU) | 0.0 | 0.0 | 0.0 | 0.0 | 0.0 | 0.1 | 0.1 |
| | Algorithm 4 | Live birth (LB) | 89.8 | 0.0 | 40.7 | 0.1 | 0.1 | 0.4 | 0.1 |
| | | Stillbirth (SB) | 0.0 | 78.7 | 3.2 | 0.6 | 0.2 | 2.9 | 0.1 |
| | | Mixed live and stillbirth (MLS) | 0.0 | 0.0 | 9.7 | 0.0 | 0.0 | 0.0 | 0.0 |
| | | Spontaneous abortion (SAB) | 0.0 | 0.2 | 0.0 | 98.2 | 13.1 | 83.6 | 27.1 |
| | | Induced abortion (IAB) | 0.0 | 0.1 | 0.0 | 0.1 | 82.1 | 0.1 | 1.4 |
| | | Unspecified abortion (UAB) | 0.0 | 0.0 | 0.0 | 0.0 | 3.9 | 0.1 | 0.4 |
| | | Ectopic or molar pregnancy (EM) | 0.0 | 0.0 | 0.0 | 0.1 | 0.0 | 10.8 | 70.1 |
| | | Uncategorized delivery (UDL) | 10.1 | 20.9 | 46.4 | 0.8 | 0.4 | 1.8 | 0.6 |
| | | Lost to follow-up (LTFU) | 0.0 | 0.0 | 0.0 | 0.0 | 0.0 | 0.1 | 0.1 |

Pregnancies from retrospective and one of the prospective algorithms that overlapped by at least one day and matched one-to-one were included in the table. The retrospective algorithm was treated as the reference. For each outcome category in the reference algorithm, agreement was calculated as the number of pregnancies with the same outcome from the prospective algorithm divided by the total number in the reference category. Agreement was reported as a percentage. Unknown deliveries were grouped with live births in the retrospective algorithm.

**Table S24.** Characteristics of pregnancy cohort identified by four algorithms among pregnancies identified in the ICD-9 era (i.e., pregnancies with last menstrual periods before January 1, 2015).

| | Retrospective Algorithm | Prospective algorithms | | | |
| --- | --- | --- | --- | --- | --- |
| | | 1 | 2 | 3 | 4 |
| Total number of pregnancies identified, n | 5,965,278 | 8,170,730 | 8,172,510 | 8,172,942 | 8,172,816 |
| Age, % * | | | | | |
| <18 | 1.9 | 2.3 | 2.3 | 2.3 | 2.3 |
| 18-25 | 22.6 | 23.9 | 23.9 | 23.9 | 23.9 |
| 26-30 | 31.8 | 30.0 | 30.0 | 30.0 | 30.0 |
| 31-35 | 28.3 | 26.7 | 26.7 | 26.7 | 26.7 |
| 36+ | 15.4 | 17.2 | 17.2 | 17.2 | 17.2 |
| Region, % * | | | | | |
| Northeast | 15.6 | 15.7 | 15.7 | 15.7 | 15.7 |
| North Central | 23.6 | 23.1 | 23.1 | 23.1 | 23.1 |
| South | 39.7 | 40.2 | 40.2 | 40.2 | 40.2 |
| West | 19.9 | 19.8 | 19.8 | 19.8 | 19.8 |
| Unknown | 1.1 | 1.2 | 1.2 | 1.2 | 1.2 |
| Use of teratogenic drug in early pregnancy, % [†] | 0.4 | 0.5 | 0.5 | 0.5 | 0.5 |
| Number of distinct generic teratogenic drugs used, % | | | | | |
| 0 | 99.6 | 99.5 | 99.5 | 99.5 | 99.5 |
| 1 | 0.4 | 0.5 | 0.5 | 0.5 | 0.5 |
| 2 | 0.0 | 0.0 | 0.0 | 0.0 | 0.0 |
| 3 | 0.0 | 0.0 | 0.0 | 0.0 | 0.0 |
| 4 | 0.0 | 0.0 | 0.0 | 0.0 | 0.0 |
| Comorbidity, % | | | | | |
| Chronic hypertension | 1.9 | 2.5 | 2.5 | 2.5 | 2.5 |
| Pregestational diabetes | 0.8 | 1.1 | 1.1 | 1.1 | 1.1 |
| Depression | 2.2 | 2.4 | 2.4 | 2.4 | 2.4 |
| The pregnant person’s source of insurance, % * | | | | | |
| Main insurance holder | 49.0 | 49.1 | 49.1 | 49.1 | 49.1 |
| Spouse | 42.4 | 40.4 | 40.4 | 40.4 | 40.4 |
| Child/other | 8.6 | 10.5 | 10.5 | 10.5 | 10.5 |
| Number of distinct outpatient claims, % | | | | | |
| 0 | 26.3 | 23.5 | 23.4 | 23.4 | 23.4 |
| 1 | 9.5 | 11.7 | 11.7 | 11.7 | 11.7 |
| 2 | 10.1 | 10.9 | 10.9 | 10.9 | 10.9 |
| 3 | 9.2 | 9.5 | 9.5 | 9.5 | 9.5 |
| 4+ | 44.8 | 44.4 | 44.6 | 44.6 | 44.6 |
| Number of distinct inpatient claims, % | | | | | |
| 0 | 97.3 | 96.8 | 96.8 | 96.8 | 96.8 |
| 1 | 2.5 | 2.9 | 2.9 | 2.9 | 2.9 |
| 2 | 0.2 | 0.2 | 0.2 | 0.2 | 0.2 |
| 3 | 0.0 | 0.0 | 0.0 | 0.0 | 0.0 |
| 4+ | 0.0 | 0.0 | 0.0 | 0.0 | 0.0 |

| | | | | | |
|---|---|---|---|---|---|
| Number of distinct emergency claims, % | | | | | |
| 0 | 85.7 | 86.4 | 86.3 | 86.3 | 86.3 |
| 1 | 10.3 | 9.7 | 9.7 | 9.8 | 9.8 |
| 2 | 2.6 | 2.5 | 2.5 | 2.5 | 2.5 |
| 3 | 0.8 | 0.8 | 0.8 | 0.8 | 0.8 |
| 4+ | 0.6 | 0.6 | 0.6 | 0.6 | 0.6 |
| Number of distinct pregnancy claims during pregnancy, %[‡] | | | | | |
| 0 | 5.0 | 5.5 | 5.4 | 5.4 | 5.4 |
| 1 | 9.2 | 16.8 | 16.8 | 16.8 | 16.8 |
| 2 | 7.4 | 8.9 | 8.9 | 8.9 | 8.9 |
| 3 | 5.9 | 6.9 | 7.0 | 7.0 | 7.0 |
| 4+ | 72.5 | 61.9 | 61.9 | 61.9 | 61.9 |
| Continuous insurance enrollment, % | | | | | |
| 180 days before LMP through 9 weeks after LMP | 54.4 | 56.4 | 56.4 | 56.4 | 56.4 |
| 180 days before LMP through 30 days after end of pregnancy or LTFU | 51.9 | 49.2 | 49.3 | 49.3 | 49.3 |
| 90 days before LMP through 30 days after end of pregnancy or LTFU | 59.4 | 56.6 | 56.7 | 56.7 | 56.7 |
| LMP through 30 days after end of pregnancy or LTFU | 68.5 | 65.3 | 65.4 | 65.4 | 65.4 |

LTFU, lost to follow-up.

* Age, region, and insurance holder were assessed at the LMP or the earliest month of enrollment when the age, region, and insurance holder information were available.

† Use of teratogenic drugs, comorbidities, and outpatient/inpatient/emergency claims were assessed in 180 days before the LMP through 9 weeks after the LMP. Distinct number of claims was the number of unique dates for each type of claim. In the absence of continuous enrollment during this period, we assigned their exposure status as “unexposed” or 0 distinct drugs.

‡ Number of pregnancy claims were assessed between the LMP and date of pregnancy end or loss to follow-up. Longer pregnancies have more opportunity to accumulate prenatal encounters.

**Table S25.** Characteristics of pregnancy cohort identified by four algorithms among pregnancies identified in the ICD-10 era (i.e., pregnancies with last menstrual periods on or after January 1, 2016).

| | Retrospective Algorithm | Prospective algorithms | | | |
|---|---|---|---|---|---|
| | | 1 | 2 | 3 | 4 |
| Total number of pregnancies identified, n | 2,438,880 | 3,405,478 | 3,406,513 | 3,406,884 | 3,406,842 |
| Age, % * | | | | | |
| <18 | 0.6 | 0.8 | 0.8 | 0.8 | 0.8 |
| 18-25 | 19.0 | 20.6 | 20.6 | 20.6 | 20.6 |
| 26-30 | 29.5 | 28.0 | 28.0 | 28.0 | 28.0 |
| 31-35 | 32.8 | 30.8 | 30.8 | 30.8 | 30.8 |
| 36+ | 18.2 | 19.8 | 19.9 | 19.9 | 19.9 |
| Region, % * | | | | | |
| Northeast | 17.3 | 17.2 | 17.2 | 17.2 | 17.2 |
| North Central | 20.1 | 19.5 | 19.5 | 19.5 | 19.5 |
| South | 44.4 | 45.5 | 45.5 | 45.5 | 45.5 |
| West | 18.1 | 17.6 | 17.6 | 17.6 | 17.6 |
| Unknown | 0.2 | 0.2 | 0.2 | 0.2 | 0.2 |
| Use of teratogenic drug in early pregnancy, % [†] | 0.5 | 0.6 | 0.6 | 0.6 | 0.6 |
| Number of distinct generic teratogenic drugs used, % | | | | | |
| 0 | 99.5 | 99.4 | 99.4 | 99.4 | 99.4 |
| 1 | 0.5 | 0.5 | 0.5 | 0.5 | 0.5 |
| 2 | 0.0 | 0.0 | 0.0 | 0.0 | 0.0 |
| 3 | 0.0 | 0.0 | 0.0 | 0.0 | 0.0 |
| 4 | 0.0 | 0.0 | 0.0 | 0.0 | 0.0 |
| Comorbidity, % | | | | | |
| Chronic hypertension | 2.8 | 3.5 | 3.5 | 3.5 | 3.5 |
| Pregestational diabetes | 1.2 | 1.7 | 1.7 | 1.7 | 1.7 |
| Depression | 3.5 | 3.8 | 3.8 | 3.8 | 3.8 |
| The pregnant person’s source of insurance, % * | | | | | |
| Main insurance holder | 53.1 | 53.2 | 53.2 | 53.2 | 53.2 |
| Spouse | 36.5 | 34.6 | 34.6 | 34.6 | 34.6 |
| Child/other | 10.4 | 12.2 | 12.2 | 12.2 | 12.2 |
| Number of distinct outpatient claims, % | | | | | |
| 0 | 20.6 | 19.6 | 19.6 | 19.5 | 19.5 |
| 1 | 9.1 | 10.1 | 10.0 | 10.0 | 10.0 |
| 2 | 9.6 | 10.0 | 9.9 | 9.9 | 9.9 |
| 3 | 9.0 | 8.9 | 8.9 | 8.9 | 8.9 |
| 4+ | 51.8 | 51.5 | 51.5 | 51.5 | 51.6 |
| Number of distinct inpatient claims, % | | | | | |
| 0 | 97.8 | 96.7 | 96.7 | 96.7 | 96.7 |
| 1 | 2.0 | 3.0 | 3.0 | 3.0 | 3.0 |
| 2 | 0.1 | 0.2 | 0.2 | 0.2 | 0.2 |
| 3 | 0.0 | 0.0 | 0.0 | 0.0 | 0.0 |
| 4+ | 0.0 | 0.0 | 0.0 | 0.0 | 0.0 |
| Number of distinct emergency claims, % | | | | | |
| 0 | 82.8 | 83.7 | 83.6 | 83.6 | 83.6 |
| 1 | 11.5 | 10.8 | 10.8 | 10.8 | 10.8 |

| | | | | | |
| --- | --- | --- | --- | --- | --- |
| 2 | 3.5 | 3.3 | 3.3 | 3.3 | 3.3 |
| 3 | 1.2 | 1.2 | 1.2 | 1.2 | 1.2 |
| 4+ | 1.0 | 1.0 | 1.0 | 1.0 | 1.0 |
| Number of distinct pregnancy claims during pregnancy, %[‡] | | | | | |
| 0 | 2.6 | 4.2 | 4.2 | 4.2 | 4.2 |
| 1 | 7.9 | 15.7 | 15.7 | 15.7 | 15.7 |
| 2 | 6.4 | 8.2 | 8.2 | 8.2 | 8.2 |
| 3 | 4.7 | 6.1 | 6.1 | 6.1 | 6.1 |
| 4+ | 78.4 | 65.8 | 65.8 | 65.8 | 65.8 |
| Continuous insurance enrollment, % | | | | | |
| 180 days before LMP through 9 weeks after LMP | 64.1 | 65.0 | 65.0 | 65.0 | 65.0 |
| 180 days before LMP through 30 days after end of pregnancy or LTFU | 61.6 | 57.4 | 57.4 | 57.4 | 57.4 |
| 90 days before LMP through 30 days after end of pregnancy or LTFU | 68.0 | 63.5 | 63.5 | 63.5 | 63.5 |
| LMP through 30 days after end of pregnancy or LTFU | 75.4 | 70.5 | 70.5 | 70.6 | 70.6 |

LTFU, lost to follow-up.

* Age, region, and insurance holder were assessed at the LMP or the earliest month of enrollment when the age, region, and insurance holder information were available.

† Use of teratogenic drugs, comorbidities, and outpatient/inpatient/emergency claims were assessed in 180 days before the LMP through 9 weeks after the LMP. Distinct number of claims was the number of unique dates for each type of claim. In the absence of continuous enrollment during this period, we assigned their exposure status as “unexposed” or 0 distinct drugs.

‡ Number of pregnancy claims were assessed between the LMP and date of pregnancy end or loss to follow-up. Longer pregnancies have more opportunity to accumulate prenatal encounters.

**Table S26.** Characteristics of pregnancy cohort identified by four algorithms and by outcome status among pregnancies identified in the ICD-9 era (i.e., pregnancies with last menstrual periods before January 1, 2015).

| | Retrospective Algorithm | Prospective algorithms – Observed outcomes | | | | Prospective algorithms – LTFU | | | |
| --- | --- | --- | --- | --- | --- | --- | --- | --- | --- |
| | | 1 | 2 | 3 | 4 | 1 | 2 | 3 | 4 |
| Total number of pregnancies identified, n | 5,965,278 | 6,161,604 | 6,162,814 | 6,163,039 | 6,162,895 | 2,009,126 | 2,009,696 | 2,009,903 | 2,009,921 |
| Age, % * | | | | | | | | | |
| <18 | 1.9 | 2.0 | 2.0 | 2.0 | 2.0 | 3.2 | 3.2 | 3.2 | 3.2 |
| 18-25 | 22.6 | 22.4 | 22.4 | 22.4 | 22.4 | 28.4 | 28.4 | 28.4 | 28.4 |
| 26-30 | 31.8 | 31.3 | 31.3 | 31.3 | 31.3 | 25.9 | 25.9 | 25.9 | 25.9 |
| 31-35 | 28.3 | 28.0 | 28.0 | 28.0 | 28.0 | 22.6 | 22.6 | 22.6 | 22.6 |
| 36+ | 15.4 | 16.2 | 16.2 | 16.3 | 16.3 | 20.0 | 20.0 | 20.0 | 20.0 |
| Region, % * | | | | | | | | | |
| Northeast | 15.6 | 15.6 | 15.6 | 15.6 | 15.6 | 15.7 | 15.7 | 15.7 | 15.7 |
| North Central | 23.6 | 23.4 | 23.4 | 23.4 | 23.4 | 22.1 | 22.1 | 22.1 | 22.1 |
| South | 39.7 | 39.7 | 39.7 | 39.7 | 39.7 | 41.8 | 41.8 | 41.8 | 41.8 |
| West | 19.9 | 20.2 | 20.2 | 20.2 | 20.2 | 18.9 | 18.9 | 18.9 | 18.9 |
| Unknown | 1.1 | 1.1 | 1.1 | 1.1 | 1.1 | 1.5 | 1.5 | 1.5 | 1.5 |
| Use of teratogenic drug in early pregnancy, % † | 0.4 | 0.4 | 0.4 | 0.4 | 0.4 | 0.7 | 0.7 | 0.7 | 0.7 |
| Number of distinct generic teratogenic drugs used, % | | | | | | | | | |
| 0 | 99.6 | 99.6 | 99.6 | 99.6 | 99.6 | 99.3 | 99.3 | 99.3 | 99.3 |
| 1 | 0.4 | 0.4 | 0.4 | 0.4 | 0.4 | 0.7 | 0.7 | 0.7 | 0.7 |
| 2 | 0.0 | 0.0 | 0.0 | 0.0 | 0.0 | 0.0 | 0.0 | 0.0 | 0.0 |
| 3 | 0.0 | 0.0 | 0.0 | 0.0 | 0.0 | 0.0 | 0.0 | 0.0 | 0.0 |
| 4 | 0.0 | 0.0 | 0.0 | 0.0 | 0.0 | 0.0 | 0.0 | 0.0 | 0.0 |
| Comorbidity, % | | | | | | | | | |
| Chronic hypertension | 1.9 | 2.0 | 2.0 | 2.0 | 2.0 | 3.8 | 3.8 | 3.8 | 3.8 |
| Pregestational diabetes | 0.8 | 0.8 | 0.8 | 0.8 | 0.8 | 1.9 | 1.9 | 1.9 | 1.9 |
| Depression | 2.2 | 2.2 | 2.2 | 2.2 | 2.2 | 3.1 | 3.1 | 3.1 | 3.1 |
| The pregnant person’s source of insurance, % * | | | | | | | | | |
| Main insurance holder | 49.0 | 49.0 | 49.0 | 49.0 | 49.0 | 49.3 | 49.3 | 49.3 | 49.3 |
| Spouse | 42.4 | 42.1 | 42.1 | 42.1 | 42.1 | 35.1 | 35.1 | 35.1 | 35.1 |
| Child/other | 8.6 | 8.8 | 8.8 | 8.8 | 8.8 | 15.6 | 15.6 | 15.6 | 15.6 |

| | | | | | | | | | |
|---|---|---|---|---|---|---|---|---|---|
| Number of distinct outpatient claims, % | | | | | | | | | |
| 0 | 26.3 | 27.3 | 27.1 | 27.1 | 27.1 | 11.9 | 11.9 | 11.9 | 11.9 |
| 1 | 9.5 | 10.0 | 10.0 | 10.0 | 10.0 | 16.7 | 16.7 | 16.7 | 16.7 |
| 2 | 10.1 | 10.3 | 10.3 | 10.3 | 10.3 | 12.7 | 12.7 | 12.7 | 12.7 |
| 3 | 9.2 | 9.2 | 9.2 | 9.2 | 9.2 | 10.3 | 10.3 | 10.3 | 10.3 |
| 4+ | 44.8 | 43.2 | 43.3 | 43.4 | 43.4 | 48.3 | 48.4 | 48.4 | 48.4 |
| Number of distinct inpatient claims, % | | | | | | | | | |
| 0 | 97.3 | 97.4 | 97.4 | 97.4 | 97.4 | 95.2 | 95.2 | 95.2 | 95.2 |
| 1 | 2.5 | 2.4 | 2.4 | 2.4 | 2.4 | 4.3 | 4.3 | 4.3 | 4.3 |
| 2 | 0.2 | 0.2 | 0.2 | 0.2 | 0.2 | 0.4 | 0.4 | 0.4 | 0.4 |
| 3 | 0.0 | 0.0 | 0.0 | 0.0 | 0.0 | 0.1 | 0.1 | 0.1 | 0.1 |
| 4+ | 0.0 | 0.0 | 0.0 | 0.0 | 0.0 | 0.0 | 0.0 | 0.0 | 0.0 |
| Number of distinct emergency claims, % | | | | | | | | | |
| 0 | 85.7 | 87.5 | 87.5 | 87.5 | 87.4 | 82.9 | 82.8 | 82.8 | 82.8 |
| 1 | 10.3 | 9.0 | 9.0 | 9.0 | 9.0 | 12.0 | 12.0 | 12.0 | 12.0 |
| 2 | 2.6 | 2.3 | 2.3 | 2.3 | 2.3 | 3.1 | 3.1 | 3.1 | 3.1 |
| 3 | 0.8 | 0.7 | 0.7 | 0.7 | 0.7 | 1.1 | 1.1 | 1.1 | 1.1 |
| 4+ | 0.6 | 0.5 | 0.5 | 0.5 | 0.5 | 0.9 | 0.9 | 0.9 | 0.9 |
| Number of distinct pregnancy claims during pregnancy, %[‡] | | | | | | | | | |
| 0 | 5.0 | 7.2 | 7.2 | 7.2 | 7.2 | 0.0 | 0.0 | 0.0 | 0.0 |
| 1 | 9.2 | 8.7 | 8.7 | 8.7 | 8.7 | 41.9 | 41.9 | 41.9 | 41.9 |
| 2 | 7.4 | 7.1 | 7.1 | 7.1 | 7.1 | 14.4 | 14.4 | 14.4 | 14.4 |
| 3 | 5.9 | 5.9 | 5.9 | 5.9 | 5.9 | 10.2 | 10.2 | 10.2 | 10.2 |
| 4+ | 72.5 | 71.1 | 71.1 | 71.1 | 71.1 | 33.6 | 33.5 | 33.5 | 33.5 |
| Continuous insurance enrollment, % | | | | | | | | | |
| 180 days before LMP through 9 weeks after LMP | 54.4 | 54.7 | 54.7 | 54.8 | 54.8 | 61.6 | 61.6 | 61.6 | 61.6 |
| 180 days before LMP through 30 days after end of pregnancy or LTFU | 51.9 | 52.3 | 52.3 | 52.4 | 52.4 | 39.9 | 39.9 | 39.9 | 39.9 |

| | | | | | | | | | |
|---|---|---|---|---|---|---|---|---|---|
| 90 days before LMP through 30 days after end of pregnancy or LTFU | 59.4 | 59.9 | 60.0 | 60.0 | 60.0 | 46.5 | 46.5 | 46.5 | 46.5 |
| LMP through 30 days after end of pregnancy or LTFU | 68.5 | 69.0 | 69.1 | 69.1 | 69.1 | 53.9 | 53.9 | 53.9 | 53.9 |

LTFU, lost to follow-up.

* Age, region, and insurance holder were assessed at the LMP or the earliest month of enrollment when the age, region, and insurance holder information were available.

† Use of teratogenic drugs, comorbidities, and outpatient/inpatient/emergency claims were assessed in 180 days before the LMP through 9 weeks after the LMP. Distinct number of claims was the number of unique dates for each type of claim. In the absence of continuous enrollment during this period, we assigned their exposure status as “unexposed” or 0 distinct drugs.

‡ Number of pregnancy claims were assessed between the LMP and date of pregnancy end or loss to follow-up. Longer pregnancies have more opportunity to accumulate prenatal encounters.

**Table S27.** Characteristics of pregnancy cohort identified by four algorithms, stratified by observed outcome versus lost to follow-up (LTFU) status, among pregnancies identified in the ICD-10 era (i.e., pregnancies with last menstrual periods on or after January 1, 2016).

| | Retrospective Algorithm | Prospective algorithms – Observed outcomes | | | | Prospective algorithms – LTFU | | | |
| --- | --- | --- | --- | --- | --- | --- | --- | --- | --- |
| | | 1 | 2 | 3 | 4 | 1 | 2 | 3 | 4 |
| Total number of pregnancies identified, n | 2,438,880 | 2,548,483 | 2,549,324 | 2,549,625 | 2,549,552 | 856,995 | 857,189 | 857,259 | 857,290 |
| Age, % * | | | | | | | | | |
| <18 | 0.6 | 0.7 | 0.7 | 0.7 | 0.7 | 1.1 | 1.1 | 1.1 | 1.1 |
| 18-25 | 19.0 | 19.0 | 19.0 | 19.0 | 19.0 | 25.2 | 25.2 | 25.2 | 25.2 |
| 26-30 | 29.5 | 29.0 | 28.9 | 28.9 | 28.9 | 25.2 | 25.2 | 25.2 | 25.2 |
| 31-35 | 32.8 | 32.2 | 32.2 | 32.2 | 32.2 | 26.4 | 26.4 | 26.4 | 26.4 |
| 36+ | 18.2 | 19.1 | 19.1 | 19.1 | 19.1 | 22.1 | 22.1 | 22.1 | 22.1 |
| Region, % * | | | | | | | | | |
| Northeast | 17.3 | 17.3 | 17.3 | 17.3 | 17.3 | 17.0 | 17.0 | 17.0 | 17.0 |
| North Central | 20.1 | 20.0 | 20.0 | 20.0 | 20.0 | 18.0 | 18.0 | 18.0 | 18.0 |
| South | 44.4 | 44.5 | 44.5 | 44.5 | 44.5 | 48.3 | 48.3 | 48.3 | 48.3 |
| West | 18.1 | 18.0 | 18.0 | 18.0 | 18.0 | 16.5 | 16.5 | 16.5 | 16.5 |
| Unknown | 0.2 | 0.2 | 0.2 | 0.2 | 0.2 | 0.3 | 0.3 | 0.3 | 0.3 |
| Use of teratogenic drug in early pregnancy, % [†] | 0.5 | 0.5 | 0.5 | 0.5 | 0.5 | 0.7 | 0.7 | 0.7 | 0.7 |
| Number of distinct generic teratogenic drugs used, % | | | | | | | | | |
| 0 | 99.5 | 99.5 | 99.5 | 99.5 | 99.5 | 99.3 | 99.3 | 99.3 | 99.3 |
| 1 | 0.5 | 0.5 | 0.5 | 0.5 | 0.5 | 0.7 | 0.7 | 0.7 | 0.7 |
| 2 | 0.0 | 0.0 | 0.0 | 0.0 | 0.0 | 0.0 | 0.0 | 0.0 | 0.0 |
| 3 | 0.0 | 0.0 | 0.0 | 0.0 | 0.0 | 0.0 | 0.0 | 0.0 | 0.0 |
| 4 | 0.0 | 0.0 | 0.0 | 0.0 | 0.0 | 0.0 | 0.0 | 0.0 | 0.0 |
| Comorbidity, % | | | | | | | | | |
| Chronic hypertension | 2.8 | 3.0 | 3.0 | 3.0 | 3.0 | 4.8 | 4.8 | 4.8 | 4.8 |
| Pregestational diabetes | 1.2 | 1.3 | 1.3 | 1.3 | 1.3 | 3.0 | 3.0 | 3.0 | 3.0 |
| Depression | 3.5 | 3.6 | 3.6 | 3.6 | 3.6 | 4.4 | 4.4 | 4.4 | 4.4 |
| The pregnant person’s source of insurance, % * | | | | | | | | | |
| Main insurance holder | 53.1 | 53.1 | 53.1 | 53.1 | 53.1 | 53.2 | 53.2 | 53.2 | 53.2 |
| Spouse | 36.5 | 36.1 | 36.1 | 36.1 | 36.1 | 30.2 | 30.2 | 30.2 | 30.2 |
| Child/other | 10.4 | 10.7 | 10.7 | 10.7 | 10.7 | 16.5 | 16.5 | 16.5 | 16.5 |
| Number of distinct outpatient claims, % | | | | | | | | | |

| | | | | | | | | | |
|---|---|---|---|---|---|---|---|---|---|
| 0 | 20.6 | 21.5 | 21.4 | 21.4 | 21.4 | 14.0 | 14.0 | 14.0 | 14.0 |
| 1 | 9.1 | 9.4 | 9.4 | 9.4 | 9.4 | 11.9 | 11.9 | 11.9 | 11.9 |
| 2 | 9.6 | 9.6 | 9.6 | 9.6 | 9.6 | 10.9 | 10.9 | 10.9 | 10.9 |
| 3 | 9.0 | 8.8 | 8.8 | 8.8 | 8.8 | 9.4 | 9.4 | 9.4 | 9.4 |
| 4+ | 51.8 | 50.6 | 50.7 | 50.8 | 50.8 | 53.9 | 53.9 | 53.9 | 53.9 |
| Number of distinct inpatient claims, % | | | | | | | | | |
| 0 | 97.8 | 97.4 | 97.3 | 97.3 | 97.3 | 94.8 | 94.8 | 94.8 | 94.8 |
| 1 | 2.0 | 2.4 | 2.4 | 2.4 | 2.4 | 4.7 | 4.7 | 4.7 | 4.7 |
| 2 | 0.1 | 0.2 | 0.2 | 0.2 | 0.2 | 0.4 | 0.4 | 0.4 | 0.4 |
| 3 | 0.0 | 0.0 | 0.0 | 0.0 | 0.0 | 0.1 | 0.1 | 0.1 | 0.1 |
| 4+ | 0.0 | 0.0 | 0.0 | 0.0 | 0.0 | 0.0 | 0.0 | 0.0 | 0.0 |
| Number of distinct emergency claims, % | | | | | | | | | |
| 0 | 82.8 | 84.5 | 84.4 | 84.4 | 84.4 | 81.3 | 81.3 | 81.3 | 81.3 |
| 1 | 11.5 | 10.4 | 10.4 | 10.4 | 10.4 | 11.9 | 11.9 | 11.9 | 11.9 |
| 2 | 3.5 | 3.1 | 3.2 | 3.2 | 3.2 | 3.9 | 3.9 | 3.9 | 3.9 |
| 3 | 1.2 | 1.1 | 1.1 | 1.1 | 1.1 | 1.5 | 1.5 | 1.5 | 1.5 |
| 4+ | 1.0 | 0.9 | 0.9 | 0.9 | 0.9 | 1.4 | 1.4 | 1.4 | 1.4 |
| Number of distinct pregnancy claims during pregnancy, %[‡] | | | | | | | | | |
| 0 | 2.6 | 5.6 | 5.6 | 5.6 | 5.6 | 0.0 | 0.0 | 0.0 | 0.0 |
| 1 | 7.9 | 7.3 | 7.3 | 7.3 | 7.3 | 40.7 | 40.7 | 40.7 | 40.7 |
| 2 | 6.4 | 6.1 | 6.0 | 6.1 | 6.1 | 14.6 | 14.6 | 14.6 | 14.6 |
| 3 | 4.7 | 4.8 | 4.8 | 4.8 | 4.8 | 9.9 | 9.9 | 9.9 | 9.9 |
| 4+ | 78.4 | 76.2 | 76.2 | 76.2 | 76.2 | 34.8 | 34.8 | 34.8 | 34.8 |
| Continuous insurance enrollment, % | | | | | | | | | |
| 180 days before LMP through 9 weeks after LMP | 64.1 | 64.4 | 64.4 | 64.4 | 64.4 | 66.9 | 66.9 | 66.9 | 66.9 |
| 180 days before LMP through 30 days after end of pregnancy or LTFU | 61.6 | 62.0 | 62.0 | 62.0 | 62.0 | 43.7 | 43.7 | 43.7 | 43.7 |
| 90 days before LMP through 30 days after end of pregnancy or LTFU | 68.0 | 68.4 | 68.4 | 68.4 | 68.4 | 48.8 | 48.8 | 48.8 | 48.8 |

| | | | | | | | | | |
|---|---|---|---|---|---|---|---|---|---|
| LMP through 30 days after end of pregnancy or LTFU | 75.4 | 75.8 | 75.9 | 75.9 | 75.9 | 54.7 | 54.7 | 54.7 | 54.7 |

LTFU, lost to follow-up.

* Age, region, and insurance holder were assessed at the LMP or the earliest month of enrollment when the age, region, and insurance holder information were available.

† Use of teratogenic drugs, comorbidities, and outpatient/inpatient/emergency claims were assessed in 180 days before the LMP through 9 weeks after the LMP. Distinct number of claims was the number of unique dates for each type of claim. In the absence of continuous enrollment during this period, we assigned their exposure status as “unexposed” or 0 distinct drugs.

‡ Number of pregnancy claims were assessed between the LMP and date of pregnancy end or loss to follow-up. Longer pregnancies have more opportunity to accumulate prenatal encounters.

**Table S28.** Distribution of pregnancy outcomes and gestational age at the pregnancy outcome or loss to follow-up across the retrospective and prospective pregnancy identification algorithms among pregnancies identified in the ICD-9 era (i.e., pregnancies with last menstrual periods before January 1, 2015).

| | Retrospective Algorithm | Prospective algorithms – all outcomes | | | | Prospective algorithms – excluding LTFU pregnancies | | | |
|---|---|---|---|---|---|---|---|---|---|
| | | 1 | 2 | 3 | 4 | 1 | 2 | 3 | 4 |
| Total number of pregnancies, n | 5,965,278 | 8,170,730 | 8,172,510 | 8,172,942 | 8,172,816 | 6,161,604 | 6,162,814 | 6,163,039 | 6,162,895 |
| Pregnancy outcome, % | | | | | | | | | |
| Live birth | 79.2 | 50.8 | 50.3 | 50.3 | 50.3 | 78.1 | 78.0 | 77.8 | 77.9 |
| Mixed live and stillbirth | 0.09 | 0.03 | 0.03 | 0.03 | 0.03 | 0.04 | 0.04 | 0.04 | 0.04 |
| Stillbirth | 0.3 | 0.5 | 0.4 | 0.3 | 0.3 | 0.7 | 0.5 | 0.4 | 0.4 |
| Unspecified abortion | 0.3 | 0.8 | 1.2 | 1.2 | 0.8 | 1.0 | 1.6 | 1.6 | 1.0 |
| Spontaneous abortion | 12.9 | 11.1 | 10.7 | 10.9 | 11.3 | 14.7 | 14.3 | 14.4 | 15.0 |
| Induced abortion | 5.0 | 3.1 | 3.2 | 3.2 | 3.2 | 4.2 | 4.2 | 4.2 | 4.2 |
| Ectopic or molar pregnancy | 2.1 | 1.0 | 1.1 | 1.1 | 1.1 | 1.3 | 1.4 | 1.4 | 1.5 |
| Uncategorized delivery | 0.0 | 8.2 | 8.5 | 8.4 | 8.4 | 0.0 | 0.0 | 0.0 | 0.0 |
| Lost to follow-up | 0.0 | 24.6 | 24.6 | 24.6 | 24.6 | 0.0 | 0.0 | 0.0 | 0.0 |
| Gestational age (weeks), % [†] | | | | | | | | | |
| ≤8 | 2.1 | 1.0 | 1.1 | 1.1 | 1.1 | 1.3 | 1.4 | 1.4 | 1.5 |
| 9-12 | 18.1 | 27.6 | 27.8 | 27.9 | 27.8 | 19.2 | 19.4 | 19.6 | 19.5 |
| 13-20 | 0.2 | 3.8 | 3.9 | 3.9 | 3.9 | 0.6 | 0.7 | 0.7 | 0.7 |
| 21-27 | 0.1 | 4.2 | 4.2 | 4.1 | 4.1 | 0.2 | 0.2 | 0.2 | 0.2 |
| 28-31 | 0.4 | 2.6 | 2.4 | 2.4 | 2.4 | 0.8 | 0.6 | 0.5 | 0.5 |
| 32-37 | 5.4 | 6.1 | 6.0 | 6.0 | 6.0 | 5.9 | 5.7 | 5.7 | 5.7 |
| 38-41 | 73.3 | 52.8 | 52.7 | 52.7 | 52.7 | 69.7 | 69.6 | 69.6 | 69.6 |
| ≥ 42 | 0.3 | 2.1 | 2.0 | 2.0 | 2.0 | 2.3 | 2.3 | 2.3 | 2.3 |

LTFU, lost to follow-up. The analysis grouped uncategorized deliveries among live births and excluded pregnancies ending in LTFU to facilitate comparison between the retrospective and prospective algorithms.

† Gestational age at pregnancy outcome or the date of lost to follow-up for unknown outcomes.

**Table S29.** Distribution of pregnancy outcomes and gestational age at the pregnancy outcome or loss to follow-up across the retrospective and prospective pregnancy identification algorithms among pregnancies identified in the ICD-10 era (i.e., pregnancies with last menstrual periods on or after January 1, 2016).

| | Retrospective Algorithm | Prospective algorithms – all outcomes | | | | Prospective algorithms – excluding LTFU pregnancies | | | |
|---|---|---|---|---|---|---|---|---|---|
| | | 1 | 2 | 3 | 4 | 1 | 2 | 3 | 4 |
| Total number of pregnancies, n | 2,438,880 | 3,405,478 | 3,406,513 | 3,406,884 | 3,406,842 | 2,548,483 | 2,549,324 | 2,549,625 | 2,549,552 |
| Pregnancy outcome, % | | | | | | | | | |
| Live birth | 78.4 | 54.4 | 53.8 | 53.8 | 53.8 | 76.5 | 76.4 | 76.3 | 76.3 |
| Mixed live and stillbirth | 0.03 | 0.01 | 0.01 | 0.01 | 0.01 | 0.02 | 0.01 | 0.01 | 0.01 |
| Stillbirth | 0.3 | 0.6 | 0.4 | 0.4 | 0.4 | 0.7 | 0.6 | 0.5 | 0.5 |
| Unspecified abortion | 0.3 | 0.9 | 1.4 | 1.4 | 0.9 | 1.2 | 1.9 | 1.9 | 1.2 |
| Spontaneous abortion | 14.8 | 12.1 | 11.7 | 11.8 | 12.3 | 16.2 | 15.7 | 15.8 | 16.5 |
| Induced abortion | 3.9 | 2.6 | 2.6 | 2.6 | 2.6 | 3.5 | 3.5 | 3.5 | 3.5 |
| Ectopic or molar pregnancy | 2.2 | 1.4 | 1.5 | 1.5 | 1.5 | 1.8 | 2.0 | 2.0 | 2.0 |
| Uncategorized delivery | 0.0 | 2.9 | 3.4 | 3.3 | 3.3 | 0.0 | 0.0 | 0.0 | 0.0 |
| Lost to follow-up | 0.0 | 25.2 | 25.2 | 25.2 | 25.2 | 0.0 | 0.0 | 0.0 | 0.0 |
| Gestational age (weeks), % [†] | | | | | | | | | |
| ≤8 | 6.3 | 2.6 | 2.8 | 2.8 | 2.8 | 2.5 | 2.7 | 2.7 | 2.7 |
| 9-12 | 14.0 | 26.9 | 26.9 | 26.9 | 26.9 | 19.2 | 19.2 | 19.3 | 19.3 |
| 13-20 | 0.9 | 4.0 | 4.1 | 4.1 | 4.1 | 1.0 | 1.1 | 1.2 | 1.2 |
| 21-27 | 0.7 | 4.9 | 4.9 | 4.9 | 4.9 | 1.1 | 1.1 | 1.0 | 1.0 |
| 28-31 | 0.7 | 2.5 | 2.3 | 2.3 | 2.3 | 1.3 | 1.1 | 1.0 | 1.0 |
| 32-37 | 13.7 | 12.0 | 12.0 | 12.0 | 12.0 | 12.3 | 12.3 | 12.3 | 12.3 |
| 38-41 | 63.5 | 46.7 | 46.6 | 46.6 | 46.6 | 62.1 | 62.0 | 61.9 | 61.9 |
| ≥ 42 | 0.2 | 0.4 | 0.4 | 0.4 | 0.4 | 0.5 | 0.5 | 0.5 | 0.5 |

LTFU, lost to follow-up. The analysis grouped uncategorized deliveries among live births and excluded pregnancies ending in LTFU to facilitate comparison between the retrospective and prospective algorithms.

† Gestational age at pregnancy outcome or the date of lost to follow-up for unknown outcomes.

**Table S30.** Distribution of gestational age at the pregnancy outcome or lost to follow-up date, stratified by pregnancy outcome, across algorithms among pregnancies identified in the ICD-9 era (i.e., pregnancies with last menstrual periods before January 1, 2015).

| | Retrospective Algorithm | Prospective algorithm | | | |
|---|---|---|---|---|---|
| | | 1 | 2 | 3 | 4 |
| Gestational age (weeks) by pregnancy outcome, % | | | | | |
| Live birth | | | | | |
| ≤8 | 0.0 | 0.0 | 0.0 | 0.0 | 0.0 |
| 9-12 | 0.0 | 0.0 | 0.0 | 0.0 | 0.0 |
| 13-20 | 0.0 | 0.0 | 0.0 | 0.0 | 0.0 |
| 21-27 | 0.2 | 0.2 | 0.2 | 0.2 | 0.2 |
| 28-31 | 0.2 | 0.3 | 0.3 | 0.3 | 0.3 |
| 32-37 | 6.6 | 7.1 | 6.7 | 6.7 | 6.7 |
| 38-41 | 92.6 | 89.4 | 89.9 | 89.9 | 89.9 |
| ≥ 42 | 0.4 | 3.0 | 2.9 | 2.9 | 2.9 |
| Mixed live and stillbirth | | | | | |
| ≤8 | 0.0 | 0.0 | 0.0 | 0.0 | 0.0 |
| 9-12 | 0.0 | 0.0 | 0.0 | 0.0 | 0.0 |
| 13-20 | 0.0 | 0.0 | 0.0 | 0.0 | 0.0 |
| 21-27 | 1.2 | 0.6 | 0.5 | 0.5 | 0.5 |
| 28-31 | 0.8 | 0.1 | 0.1 | 0.1 | 0.1 |
| 32-37 | 92.2 | 18.5 | 12.2 | 12.3 | 12.3 |
| 38-41 | 5.6 | 80.6 | 87.0 | 86.9 | 86.9 |
| ≥ 42 | 0.2 | 0.3 | 0.2 | 0.2 | 0.2 |
| Stillbirth | | | | | |
| ≤8 | 0.0 | 0.0 | 0.0 | 0.0 | 0.0 |
| 9-12 | 0.0 | 0.0 | 0.0 | 0.0 | 0.0 |
| 13-20 | 0.0 | 0.0 | 0.0 | 0.0 | 0.0 |
| 21-27 | 0.4 | 0.5 | 0.6 | 0.6 | 0.6 |
| 28-31 | 77.2 | 78.8 | 69.8 | 66.5 | 66.5 |
| 32-37 | 21.2 | 10.8 | 15.6 | 17.2 | 17.2 |
| 38-41 | 1.2 | 0.6 | 0.8 | 0.9 | 0.9 |
| ≥ 42 | 0.0 | 9.4 | 13.3 | 14.8 | 14.8 |
| Unspecified abortion | | | | | |
| ≤8 | 0.0 | 0.0 | 0.0 | 0.0 | 0.0 |
| 9-12 | 99.1 | 100.0 | 96.7 | 96.7 | 100.0 |
| 13-20 | 0.9 | 0.0 | 3.3 | 3.3 | 0.0 |
| 21-27 | 0.0 | 0.0 | 0.0 | 0.0 | 0.0 |
| 28-31 | 0.0 | 0.0 | 0.0 | 0.0 | 0.0 |
| 32-37 | 0.0 | 0.0 | 0.0 | 0.0 | 0.0 |
| 38-41 | 0.0 | 0.0 | 0.0 | 0.0 | 0.0 |
| ≥ 42 | 0.0 | 0.0 | 0.0 | 0.0 | 0.0 |
| Spontaneous abortion | | | | | |
| ≤8 | 0.0 | 0.0 | 0.0 | 0.0 | 0.0 |
| 9-12 | 99.0 | 95.7 | 95.3 | 95.4 | 95.2 |
| 13-20 | 1.0 | 4.3 | 4.7 | 4.6 | 4.8 |
| 21-27 | 0.0 | 0.0 | 0.0 | 0.0 | 0.0 |
| 28-31 | 0.0 | 0.0 | 0.0 | 0.0 | 0.0 |

| | | | | | |
|---|---|---|---|---|---|
| 32-37 | 0.0 | 0.0 | 0.0 | 0.0 | 0.0 |
| 38-41 | 0.0 | 0.0 | 0.0 | 0.0 | 0.0 |
| ≥ 42 | 0.0 | 0.0 | 0.0 | 0.0 | 0.0 |
| Induced abortion | | | | | |
| ≤8 | 0.0 | 0.0 | 0.0 | 0.0 | 0.0 |
| 9-12 | 99.5 | 99.6 | 99.6 | 99.6 | 99.6 |
| 13-20 | 0.5 | 0.3 | 0.3 | 0.3 | 0.3 |
| 21-27 | 0.0 | 0.0 | 0.0 | 0.0 | 0.0 |
| 28-31 | 0.0 | 0.0 | 0.0 | 0.0 | 0.0 |
| 32-37 | 0.0 | 0.0 | 0.0 | 0.0 | 0.0 |
| 38-41 | 0.0 | 0.0 | 0.0 | 0.0 | 0.0 |
| ≥ 42 | 0.0 | 0.0 | 0.0 | 0.0 | 0.0 |
| Uncategorized delivery | | | | | |
| ≤8 | 100.0 | 97.6 | 97.0 | 97.0 | 96.4 |
| 9-12 | 0.0 | 2.4 | 3.0 | 3.0 | 3.6 |
| 13-20 | 0.0 | 0.0 | 0.0 | 0.0 | 0.0 |
| 21-27 | 0.0 | 0.0 | 0.0 | 0.0 | 0.0 |
| 28-31 | 0.0 | 0.0 | 0.0 | 0.0 | 0.0 |
| 32-37 | 0.0 | 0.0 | 0.0 | 0.0 | 0.0 |
| 38-41 | 0.0 | 0.0 | 0.0 | 0.0 | 0.0 |
| ≥ 42 | 0.0 | 0.0 | 0.0 | 0.0 | 0.0 |
| Ectopic or molar pregnancy | | | | | |
| ≤8 | - | 0.0 | 0.0 | 0.0 | 0.0 |
| 9-12 | - | 0.0 | 0.0 | 0.0 | 0.0 |
| 13-20 | - | 0.0 | 0.0 | 0.0 | 0.0 |
| 21-27 | - | 0.5 | 0.5 | 0.5 | 0.5 |
| 28-31 | - | 0.4 | 0.5 | 0.5 | 0.5 |
| 32-37 | - | 9.3 | 10.8 | 10.8 | 10.8 |
| 38-41 | - | 87.4 | 85.9 | 85.9 | 85.9 |
| ≥ 42 | - | 2.4 | 2.4 | 2.4 | 2.4 |
| Lost to follow-up | | | | | |
| ≤8 | - | 0.0 | 0.0 | 0.0 | 0.0 |
| 9-12 | - | 53.4 | 53.4 | 53.4 | 53.4 |
| 13-20 | - | 13.5 | 13.5 | 13.4 | 13.4 |
| 21-27 | - | 16.3 | 16.3 | 16.3 | 16.3 |
| 28-31 | - | 7.9 | 7.9 | 7.9 | 7.9 |
| 32-37 | - | 6.8 | 6.8 | 6.8 | 6.8 |
| 38-41 | - | 0.9 | 0.9 | 0.9 | 0.9 |
| ≥ 42 | - | 1.2 | 1.2 | 1.2 | 1.2 |

Gestational age at pregnancy outcome or the date of loss to follow-up.

**Table S31.** Distribution of gestational age at the pregnancy outcome or lost to follow-up date, stratified by pregnancy outcome, across algorithms among pregnancies identified in the ICD-10 era (i.e., pregnancies with last menstrual periods on or after January 1, 2016).

| | Retrospective Algorithm | Prospective algorithm | | | |
|---|---|---|---|---|---|
| | | 1 | 2 | 3 | 4 |
| Gestational age (weeks) by pregnancy outcome, % | | | | | |
| Live birth | | | | | |
| ≤8 | 0.0 | 0.0 | 0.0 | 0.0 | 0.0 |
| 9-12 | 0.0 | 0.0 | 0.0 | 0.0 | 0.0 |
| 13-20 | 0.0 | 0.0 | 0.0 | 0.0 | 0.0 |
| 21-27 | 0.7 | 0.9 | 0.8 | 0.8 | 0.8 |
| 28-31 | 0.8 | 1.0 | 1.0 | 1.0 | 1.0 |
| 32-37 | 17.3 | 16.1 | 15.8 | 15.8 | 15.8 |
| 38-41 | 80.9 | 81.2 | 81.8 | 81.8 | 81.8 |
| ≥ 42 | 0.2 | 0.6 | 0.6 | 0.6 | 0.6 |
| Mixed live and stillbirth | | | | | |
| ≤8 | 0.0 | 0.0 | 0.0 | 0.0 | 0.0 |
| 9-12 | 0.0 | 0.0 | 0.0 | 0.0 | 0.0 |
| 13-20 | 2.3 | 4.2 | 5.2 | 5.3 | 5.3 |
| 21-27 | 17.2 | 22.6 | 19.3 | 19.6 | 19.6 |
| 28-31 | 8.1 | 13.2 | 8.3 | 8.5 | 8.5 |
| 32-37 | 43.7 | 29.8 | 17.7 | 18.0 | 18.0 |
| 38-41 | 28.5 | 30.0 | 49.5 | 48.7 | 48.7 |
| ≥ 42 | 0.3 | 0.2 | 0.0 | 0.0 | 0.0 |
| Stillbirth | | | | | |
| ≤8 | 0.0 | 0.0 | 0.0 | 0.0 | 0.0 |
| 9-12 | 0.0 | 0.0 | 0.0 | 0.0 | 0.0 |
| 13-20 | 10.3 | 6.5 | 7.6 | 8.6 | 8.6 |
| 21-27 | 38.1 | 24.1 | 29.6 | 33.7 | 33.7 |
| 28-31 | 25.6 | 56.2 | 45.8 | 38.2 | 38.2 |
| 32-37 | 17.5 | 8.1 | 10.7 | 12.3 | 12.3 |
| 38-41 | 8.3 | 3.7 | 4.9 | 5.7 | 5.7 |
| ≥ 42 | 0.2 | 1.4 | 1.4 | 1.5 | 1.5 |
| Unspecified abortion | | | | | |
| ≤8 | 15.2 | 0.5 | 1.5 | 1.5 | 0.4 |
| 9-12 | 76.3 | 98.9 | 91.0 | 91.0 | 98.9 |
| 13-20 | 7.3 | 0.2 | 6.2 | 6.2 | 0.2 |
| 21-27 | 1.0 | 0.1 | 1.0 | 1.0 | 0.1 |
| 28-31 | 0.1 | 0.0 | 0.0 | 0.0 | 0.0 |
| 32-37 | 0.0 | 0.2 | 0.1 | 0.1 | 0.2 |
| 38-41 | 0.0 | 0.1 | 0.1 | 0.1 | 0.2 |
| ≥ 42 | 0.0 | 0.0 | 0.0 | 0.0 | 0.0 |
| Spontaneous abortion | | | | | |
| ≤8 | 23.7 | 4.6 | 4.7 | 4.7 | 4.6 |
| 9-12 | 72.2 | 90.7 | 90.4 | 90.3 | 89.8 |
| 13-20 | 4.1 | 4.7 | 4.9 | 5.0 | 5.5 |
| 21-27 | 0.0 | 0.0 | 0.0 | 0.0 | 0.0 |
| 28-31 | 0.0 | 0.0 | 0.0 | 0.0 | 0.0 |

| | | | | | |
|---|---|---|---|---|---|
| 32-37 | 0.0 | 0.0 | 0.0 | 0.0 | 0.0 |
| 38-41 | 0.0 | 0.0 | 0.0 | 0.0 | 0.0 |
| ≥ 42 | 0.0 | 0.0 | 0.0 | 0.0 | 0.0 |
| Induced abortion | | | | | |
| ≤8 | 13.4 | 1.9 | 1.9 | 1.9 | 1.9 |
| 9-12 | 79.2 | 93.0 | 92.7 | 92.7 | 92.7 |
| 13-20 | 5.5 | 3.9 | 4.0 | 4.1 | 4.1 |
| 21-27 | 1.7 | 1.2 | 1.4 | 1.4 | 1.4 |
| 28-31 | 0.0 | 0.0 | 0.0 | 0.0 | 0.0 |
| 32-37 | 0.0 | 0.0 | 0.0 | 0.0 | 0.0 |
| 38-41 | 0.0 | 0.0 | 0.0 | 0.0 | 0.0 |
| ≥ 42 | 0.0 | 0.0 | 0.0 | 0.0 | 0.0 |
| Uncategorized delivery | | | | | |
| ≤8 | 100.0 | 93.9 | 93.1 | 93.1 | 92.5 |
| 9-12 | 0.0 | 4.5 | 5.2 | 5.2 | 5.7 |
| 13-20 | 0.0 | 1.1 | 1.2 | 1.2 | 1.3 |
| 21-27 | 0.0 | 0.3 | 0.3 | 0.3 | 0.3 |
| 28-31 | 0.0 | 0.1 | 0.1 | 0.1 | 0.1 |
| 32-37 | 0.0 | 0.1 | 0.1 | 0.1 | 0.1 |
| 38-41 | 0.0 | 0.0 | 0.0 | 0.0 | 0.0 |
| ≥ 42 | 0.0 | 0.0 | 0.0 | 0.0 | 0.0 |
| Ectopic or molar pregnancy | | | | | |
| ≤8 | - | 0.0 | 0.0 | 0.0 | 0.0 |
| 9-12 | - | 0.0 | 0.0 | 0.0 | 0.0 |
| 13-20 | - | 0.4 | 0.7 | 0.7 | 0.7 |
| 21-27 | - | 3.5 | 4.9 | 4.9 | 4.9 |
| 28-31 | - | 2.7 | 3.2 | 3.2 | 3.2 |
| 32-37 | - | 13.9 | 19.8 | 20.0 | 20.0 |
| 38-41 | - | 78.2 | 70.3 | 70.1 | 70.1 |
| ≥ 42 | - | 1.3 | 1.2 | 1.2 | 1.2 |
| Lost to follow-up | | | | | |
| ≤8 | - | 3.0 | 3.0 | 3.0 | 3.0 |
| 9-12 | - | 49.6 | 49.6 | 49.6 | 49.6 |
| 13-20 | - | 12.8 | 12.8 | 12.8 | 12.8 |
| 21-27 | - | 16.3 | 16.3 | 16.3 | 16.3 |
| 28-31 | - | 6.0 | 6.0 | 6.0 | 6.0 |
| 32-37 | - | 11.2 | 11.2 | 11.2 | 11.2 |
| 38-41 | - | 0.9 | 0.9 | 0.9 | 0.9 |
| ≥ 42 | - | 0.2 | 0.2 | 0.2 | 0.2 |

Gestational age at pregnancy outcome or the date of lost to follow-up.

**Table S32.** Agreement of pregnancy outcomes identified by overlapping pregnancies across algorithms among pregnancies identified in the ICD-9 era (i.e., pregnancies with last menstrual periods before January 1, 2015).

| | | | Retrospective Algorithm | | | | | | |
|---|---|---|---|---|---|---|---|---|---|
| | | | LB | SB | MLS | SAB | IAB | UAB | EM |
| Prospective Algorithms | Algorithm 1 | Live birth (LB) | 87.4 | 27.8 | 66.9 | 0.5 | 0.3 | 1.4 | 0.3 |
| | | Stillbirth (SB) | 0.0 | 71.6 | 3.7 | 2.3 | 0.6 | 4.8 | 0.3 |
| | | Mixed live and stillbirth (MLS) | 0.0 | 0.0 | 15.2 | 0.0 | 0.0 | 0.0 | 0.0 |
| | | Spontaneous abortion (SAB) | 0.0 | 0.0 | 0.0 | 94.8 | 12.5 | 89.9 | 34.3 |
| | | Induced abortion (IAB) | 0.0 | 0.0 | 0.0 | 0.1 | 79.8 | 0.1 | 1.7 |
| | | Unspecified abortion (UAB) | 0.0 | 0.0 | 0.0 | 0.0 | 5.0 | 0.2 | 1.0 |
| | | Ectopic or molar pregnancy (EM) | 0.0 | 0.0 | 0.0 | 0.0 | 0.0 | 0.0 | 61.0 |
| | | Uncategorized delivery (UDL) | 11.9 | 0.1 | 13.7 | 2.1 | 1.7 | 3.5 | 1.1 |
| | | Lost to follow-up (LTFU) | 0.7 | 0.5 | 0.5 | 0.2 | 0.1 | 0.2 | 0.2 |
| | Algorithm 2 | Live birth (LB) | 86.8 | 0.0 | 47.2 | 0.3 | 0.2 | 0.7 | 0.1 |
| | | Stillbirth (SB) | 0.0 | 71.4 | 3.7 | 0.8 | 0.2 | 2.6 | 0.1 |
| | | Mixed live and stillbirth (MLS) | 0.0 | 0.0 | 9.2 | 0.0 | 0.0 | 0.0 | 0.0 |
| | | Spontaneous abortion (SAB) | 0.0 | 0.1 | 0.0 | 95.3 | 6.0 | 72.6 | 27.7 |
| | | Induced abortion (IAB) | 0.0 | 0.1 | 0.0 | 0.1 | 80.7 | 0.1 | 1.6 |
| | | Unspecified abortion (UAB) | 0.0 | 0.0 | 0.0 | 1.6 | 12.2 | 20.6 | 1.7 |
| | | Ectopic or molar pregnancy (EM) | 0.0 | 0.0 | 0.0 | 0.1 | 0.0 | 0.0 | 67.7 |
| | | Uncategorized delivery (UDL) | 12.4 | 27.8 | 39.3 | 1.6 | 0.7 | 3.1 | 0.8 |
| | | Lost to follow-up (LTFU) | 0.7 | 0.5 | 0.5 | 0.2 | 0.1 | 0.2 | 0.2 |
| | Algorithm 3 | Live birth (LB) | 86.8 | 0.0 | 47.4 | 0.2 | 0.2 | 0.6 | 0.1 |
| | | Stillbirth (SB) | 0.0 | 71.3 | 3.7 | 0.5 | 0.2 | 2.2 | 0.1 |
| | | Mixed live and stillbirth (MLS) | 0.0 | 0.0 | 9.3 | 0.0 | 0.0 | 0.0 | 0.0 |
| | | Spontaneous abortion (SAB) | 0.0 | 0.3 | 0.1 | 96.2 | 6.0 | 73.8 | 27.9 |
| | | Induced abortion (IAB) | 0.0 | 0.1 | 0.0 | 0.1 | 80.7 | 0.1 | 1.6 |
| | | Unspecified abortion (UAB) | 0.0 | 0.0 | 0.0 | 1.6 | 12.2 | 20.7 | 1.7 |
| | | Ectopic or molar pregnancy (EM) | 0.0 | 0.0 | 0.0 | 0.1 | 0.0 | 0.0 | 67.6 |
| | | Uncategorized delivery (UDL) | 12.4 | 27.8 | 39.2 | 1.1 | 0.6 | 2.4 | 0.6 |
| | | Lost to follow-up (LTFU) | 0.7 | 0.5 | 0.5 | 0.2 | 0.1 | 0.2 | 0.2 |
| | Algorithm 4 | Live birth (LB) | 86.8 | 0.0 | 47.4 | 0.2 | 0.2 | 0.6 | 0.1 |
| | | Stillbirth (SB) | 0.0 | 71.3 | 3.7 | 0.5 | 0.2 | 2.2 | 0.1 |
| | | Mixed live and stillbirth (MLS) | 0.0 | 0.0 | 9.3 | 0.0 | 0.0 | 0.0 | 0.0 |
| | | Spontaneous abortion (SAB) | 0.0 | 0.3 | 0.1 | 97.7 | 13.3 | 94.3 | 25.8 |
| | | Induced abortion (IAB) | 0.0 | 0.1 | 0.0 | 0.1 | 80.6 | 0.1 | 1.5 |
| | | Unspecified abortion (UAB) | 0.0 | 0.0 | 0.0 | 0.0 | 5.0 | 0.1 | 0.6 |
| | | Ectopic or molar pregnancy (EM) | 0.0 | 0.0 | 0.0 | 0.1 | 0.0 | 0.1 | 71.0 |
| | | Uncategorized delivery (UDL) | 12.4 | 27.8 | 39.2 | 1.1 | 0.6 | 2.4 | 0.6 |
| | | Lost to follow-up (LTFU) | 0.7 | 0.5 | 0.5 | 0.2 | 0.1 | 0.2 | 0.2 |

Pregnancies from retrospective and one of the prospective algorithms that overlapped by at least one day and matched one-to-one were included in the table. The retrospective algorithm was treated as the reference. For each outcome category in the reference algorithm, agreement was calculated as the number of pregnancies with the same outcome from the prospective algorithm divided by the total number in the reference category. Agreement was reported as a percentage. Unknown deliveries were grouped with live births in the retrospective algorithm.

**Table S33.** Agreement of pregnancy outcomes identified by overlapping pregnancies across algorithms among pregnancies identified in the ICD-10 era (i.e., pregnancies with last menstrual periods on or after January 1, 2016).

| | | | Retrospective Algorithm | | | | | | |
|---|---|---|---|---|---|---|---|---|---|
| | | | LB | SB | MLS | SAB | IAB | UAB | EM |
| Prospective Algorithms | Algorithm 1 | Live birth (LB) | 96.6 | 7.4 | 62.8 | 0.1 | 0.1 | 0.5 | 0.2 |
| | | Stillbirth (SB) | 0.0 | 92.1 | 0.3 | 2.3 | 0.8 | 5.8 | 0.5 |
| | | Mixed live and stillbirth (MLS) | 0.0 | 0.2 | 36.2 | 0.0 | 0.0 | 0.0 | 0.0 |
| | | Spontaneous abortion (SAB) | 0.0 | 0.0 | 0.0 | 95.2 | 10.4 | 47.2 | 35.1 |
| | | Induced abortion (IAB) | 0.0 | 0.0 | 0.0 | 0.1 | 86.7 | 0.2 | 1.2 |
| | | Unspecified abortion (UAB) | 0.0 | 0.0 | 0.0 | 0.0 | 0.9 | 7.7 | 0.2 |
| | | Ectopic or molar pregnancy (EM) | 0.0 | 0.0 | 0.0 | 0.0 | 0.0 | 33.6 | 60.8 |
| | | Uncategorized delivery (UDL) | 2.8 | 0.1 | 0.4 | 1.7 | 0.8 | 2.0 | 1.1 |
| | | Lost to follow-up (LTFU) | 0.5 | 0.3 | 0.3 | 0.5 | 0.3 | 3.0 | 1.1 |
| | Algorithm 2 | Live birth (LB) | 95.7 | 0.0 | 0.1 | 0.1 | 0.0 | 0.3 | 0.1 |
| | | Stillbirth (SB) | 0.0 | 92.1 | 0.5 | 1.2 | 0.4 | 4.4 | 0.3 |
| | | Mixed live and stillbirth (MLS) | 0.0 | 0.0 | 13.9 | 0.0 | 0.0 | 0.0 | 0.0 |
| | | Spontaneous abortion (SAB) | 0.0 | 0.0 | 0.0 | 95.2 | 0.5 | 19.5 | 27.4 |
| | | Induced abortion (IAB) | 0.0 | 0.0 | 0.0 | 0.1 | 87.0 | 0.3 | 1.1 |
| | | Unspecified abortion (UAB) | 0.0 | 0.0 | 0.0 | 1.6 | 11.3 | 29.8 | 1.3 |
| | | Ectopic or molar pregnancy (EM) | 0.0 | 0.0 | 0.0 | 0.1 | 0.0 | 40.9 | 68.0 |
| | | Uncategorized delivery (UDL) | 3.8 | 7.7 | 85.2 | 1.3 | 0.6 | 1.8 | 0.8 |
| | | Lost to follow-up (LTFU) | 0.5 | 0.3 | 0.3 | 0.5 | 0.3 | 3.0 | 1.0 |
| | Algorithm 3 | Live birth (LB) | 95.7 | 0.0 | 0.1 | 0.1 | 0.0 | 0.3 | 0.1 |
| | | Stillbirth (SB) | 0.0 | 92.0 | 0.5 | 0.8 | 0.4 | 4.3 | 0.2 |
| | | Mixed live and stillbirth (MLS) | 0.0 | 0.0 | 13.9 | 0.0 | 0.0 | 0.0 | 0.0 |
| | | Spontaneous abortion (SAB) | 0.0 | 0.1 | 0.0 | 95.9 | 0.5 | 19.5 | 27.5 |
| | | Induced abortion (IAB) | 0.0 | 0.0 | 0.0 | 0.1 | 87.0 | 0.3 | 1.1 |
| | | Unspecified abortion (UAB) | 0.0 | 0.0 | 0.0 | 1.6 | 11.3 | 29.9 | 1.3 |
| | | Ectopic or molar pregnancy (EM) | 0.0 | 0.0 | 0.0 | 0.1 | 0.0 | 40.9 | 68.0 |
| | | Uncategorized delivery (UDL) | 3.8 | 7.6 | 85.2 | 0.9 | 0.5 | 1.8 | 0.8 |
| | | Lost to follow-up (LTFU) | 0.5 | 0.3 | 0.3 | 0.5 | 0.3 | 3.0 | 1.1 |
| | Algorithm 4 | Live birth (LB) | 95.7 | 0.0 | 0.1 | 0.1 | 0.0 | 0.3 | 0.1 |
| | | Stillbirth (SB) | 0.0 | 92.0 | 0.5 | 0.8 | 0.4 | 4.3 | 0.2 |
| | | Mixed live and stillbirth (MLS) | 0.0 | 0.0 | 13.9 | 0.0 | 0.0 | 0.0 | 0.0 |
| | | Spontaneous abortion (SAB) | 0.0 | 0.1 | 0.0 | 97.4 | 10.9 | 47.1 | 26.6 |
| | | Induced abortion (IAB) | 0.0 | 0.0 | 0.0 | 0.1 | 87.0 | 0.1 | 0.9 |
| | | Unspecified abortion (UAB) | 0.0 | 0.0 | 0.0 | 0.0 | 0.9 | 0.3 | 0.0 |
| | | Ectopic or molar pregnancy (EM) | 0.0 | 0.0 | 0.0 | 0.1 | 0.0 | 43.2 | 70.3 |
| | | Uncategorized delivery (UDL) | 3.8 | 7.6 | 85.2 | 0.9 | 0.5 | 1.8 | 0.8 |
| | | Lost to follow-up (LTFU) | 0.5 | 0.3 | 0.3 | 0.5 | 0.3 | 3.0 | 1.1 |

Pregnancies from retrospective and one of the prospective algorithms that overlapped by at least one day and matched one-to-one were included in the table. The retrospective algorithm was treated as the reference. For each outcome category in the reference algorithm, agreement was calculated as the number of pregnancies with the same outcome from the prospective algorithm divided by the total number in the reference category. Agreement was reported as a percentage. Unknown deliveries were grouped with live births in the retrospective algorithm.

**Table S34.** Characteristics of pregnancy cohort identified by the retrospective and prospective algorithms using the 7-day window to group pregnancy outcome codes

| | Retrospective Algorithm | Prospective algorithms | | | |
| --- | --- | --- | --- | --- | --- |
| | | 1 | 2 | 3 | 4 |
| Total number of pregnancies identified, n | 8,762,855 | 12,065,594 | 12,067,720 | 12,068,318 | 12,068,206 |
| Age, % * | | | | | |
| <18 | 1.5 | 1.8 | 1.8 | 1.8 | 1.8 |
| 18-25 | 21.5 | 22.9 | 22.9 | 22.9 | 22.9 |
| 26-30 | 31.2 | 29.4 | 29.4 | 29.4 | 29.4 |
| 31-35 | 29.7 | 27.9 | 27.9 | 27.9 | 27.9 |
| 36+ | 16.2 | 17.9 | 18.0 | 18.0 | 18.0 |
| Region, % * | | | | | |
| Northeast | 16.2 | 16.2 | 16.2 | 16.2 | 16.2 |
| North Central | 22.4 | 21.9 | 21.9 | 21.9 | 21.9 |
| South | 41.2 | 41.9 | 41.9 | 41.9 | 41.9 |
| West | 19.4 | 19.1 | 19.1 | 19.1 | 19.1 |
| Unknown | 0.9 | 0.9 | 0.9 | 0.9 | 0.9 |
| Use of teratogenic drug in early pregnancy, % † | 0.4 | 0.5 | 0.5 | 0.5 | 0.5 |
| Number of distinct generic teratogenic drugs used, % | | | | | |
| 0 | 99.6 | 99.5 | 99.5 | 99.5 | 99.5 |
| 1 | 0.4 | 0.5 | 0.5 | 0.5 | 0.5 |
| 2 | 0.0 | 0.0 | 0.0 | 0.0 | 0.0 |
| 3 | 0.0 | 0.0 | 0.0 | 0.0 | 0.0 |
| 4 | 0.0 | 0.0 | 0.0 | 0.0 | 0.0 |
| Comorbidity, % | | | | | |
| Chronic hypertension | 2.2 | 2.8 | 2.8 | 2.8 | 2.8 |
| Pregestational diabetes | 0.9 | 1.3 | 1.3 | 1.3 | 1.3 |
| Depression | 2.6 | 2.8 | 2.8 | 2.8 | 2.8 |
| The pregnant person’s source of insurance, % * | | | | | |
| Main insurance holder | 50.2 | 50.3 | 50.3 | 50.3 | 50.3 |
| Spouse | 40.6 | 38.6 | 38.6 | 38.6 | 38.6 |
| Child/other | 9.2 | 11.1 | 11.1 | 11.1 | 11.1 |
| Number of distinct outpatient claims, % | | | | | |
| 0 | 24.5 | 22.1 | 22.1 | 22.1 | 22.0 |
| 1 | 9.4 | 11.2 | 11.2 | 11.2 | 11.2 |
| 2 | 10.0 | 10.6 | 10.6 | 10.6 | 10.6 |
| 3 | 9.2 | 9.3 | 9.3 | 9.3 | 9.3 |
| 4+ | 47.0 | 46.7 | 46.8 | 46.8 | 46.8 |
| Number of distinct inpatient claims, % | | | | | |
| 0 | 97.4 | 96.8 | 96.8 | 96.8 | 96.8 |
| 1 | 2.4 | 2.9 | 2.9 | 2.9 | 2.9 |
| 2 | 0.2 | 0.2 | 0.2 | 0.2 | 0.2 |
| 3 | 0.0 | 0.0 | 0.0 | 0.0 | 0.0 |
| 4+ | 0.0 | 0.0 | 0.0 | 0.0 | 0.0 |

| | | | | | |
|---|---|---|---|---|---|
| Number of distinct emergency claims, % | | | | | |
| 0 | 84.8 | 85.5 | 85.4 | 85.4 | 85.4 |
| 1 | 10.7 | 10.1 | 10.1 | 10.1 | 10.1 |
| 2 | 2.9 | 2.8 | 2.8 | 2.8 | 2.8 |
| 3 | 0.9 | 0.9 | 0.9 | 0.9 | 0.9 |
| 4+ | 0.7 | 0.8 | 0.8 | 0.8 | 0.8 |
| Number of distinct pregnancy claims during pregnancy, %[‡] | | | | | |
| 0 | 4.2 | 5.0 | 5.0 | 5.0 | 5.0 |
| 1 | 8.8 | 16.5 | 16.5 | 16.5 | 16.5 |
| 2 | 7.1 | 8.7 | 8.7 | 8.7 | 8.7 |
| 3 | 5.6 | 6.7 | 6.7 | 6.7 | 6.7 |
| 4+ | 74.3 | 63.1 | 63.2 | 63.1 | 63.1 |
| Continuous insurance enrollment, % | | | | | |
| 180 days before LMP through 9 weeks after LMP | 57.6 | 59.3 | 59.3 | 59.3 | 59.3 |
| 180 days before LMP through 30 days after end of pregnancy or LTFU | 55.1 | 52.1 | 52.1 | 52.1 | 52.1 |
| 90 days before LMP through 30 days after end of pregnancy or LTFU | 62.3 | 59.0 | 59.0 | 59.0 | 59.0 |
| LMP through 30 days after end of pregnancy or LTFU | 70.8 | 67.1 | 67.2 | 67.2 | 67.2 |

LTFU, lost to follow-up.

* Age, region, and insurance holder were assessed at the LMP or the earliest month of enrollment when the age, region, and insurance holder information were available.

† Use of teratogenic drugs, comorbidities, and outpatient/inpatient/emergency claims were assessed in 180 days before the LMP through 9 weeks after the LMP. Distinct number of claims was the number of unique dates for each type of claim. In the absence of continuous enrollment during this period, we assigned their exposure status as “unexposed” or 0 distinct drugs.

‡ Number of pregnancy claims were assessed between the LMP and date of pregnancy end or loss to follow-up. Longer pregnancies have more opportunity to accumulate prenatal encounters.

**Table S35.** Characteristics of pregnancy cohort identified by the retrospective and prospective algorithms, stratified by observed outcome versus lost to follow-up (LTFU) status using the 7-day window to group pregnancy outcome codes

| | Retrospective Algorithm | Prospective algorithms – Observed outcomes | | | | Prospective algorithms – LTFU | | | |
|---|---|---|---|---|---|---|---|---|---|
| | | 1 | 2 | 3 | 4 | 1 | 2 | 3 | 4 |
| Total number of pregnancies identified, n | 8,762,855 | 9,084,499 | 9,085,984 | 9,086,402 | 9,086,234 | 2,981,095 | 2,981,736 | 2,981,916 | 2,981,972 |
| Age, % * | | | | | | | | | |
| <18 | 1.5 | 1.6 | 1.6 | 1.6 | 1.6 | 2.5 | 2.5 | 2.5 | 2.5 |
| 18-25 | 21.5 | 21.4 | 21.4 | 21.4 | 21.4 | 27.5 | 27.5 | 27.5 | 27.5 |
| 26-30 | 31.2 | 30.6 | 30.6 | 30.6 | 30.6 | 25.6 | 25.6 | 25.6 | 25.6 |
| 31-35 | 29.7 | 29.3 | 29.3 | 29.3 | 29.3 | 23.7 | 23.7 | 23.7 | 23.7 |
| 36+ | 16.2 | 17.1 | 17.1 | 17.1 | 17.1 | 20.6 | 20.6 | 20.6 | 20.6 |
| Region, % | | | | | | | | | |
| Northeast | 16.2 | 16.2 | 16.2 | 16.2 | 16.2 | 16.2 | 16.2 | 16.2 | 16.2 |
| North Central | 22.4 | 22.3 | 22.3 | 22.3 | 22.3 | 20.7 | 20.7 | 20.7 | 20.7 |
| South | 41.2 | 41.2 | 41.2 | 41.2 | 41.2 | 43.9 | 43.9 | 43.9 | 43.9 |
| West | 19.4 | 19.5 | 19.5 | 19.5 | 19.5 | 18.1 | 18.1 | 18.1 | 18.1 |
| Unknown | 0.9 | 0.8 | 0.8 | 0.8 | 0.8 | 1.1 | 1.1 | 1.1 | 1.1 |
| Use of teratogenic drug in early pregnancy, % † | 0.4 | 0.4 | 0.4 | 0.4 | 0.4 | 0.7 | 0.7 | 0.7 | 0.7 |
| Number of distinct generic teratogenic drugs used, % | | | | | | | | | |
| 0 | 99.6 | 99.6 | 99.6 | 99.6 | 99.6 | 99.3 | 99.3 | 99.3 | 99.3 |
| 1 | 0.4 | 0.4 | 0.4 | 0.4 | 0.4 | 0.7 | 0.7 | 0.7 | 0.7 |
| 2 | 0.0 | 0.0 | 0.0 | 0.0 | 0.0 | 0.0 | 0.0 | 0.0 | 0.0 |
| 3 | 0.0 | 0.0 | 0.0 | 0.0 | 0.0 | 0.0 | 0.0 | 0.0 | 0.0 |
| 4 | 0.0 | 0.0 | 0.0 | 0.0 | 0.0 | 0.0 | 0.0 | 0.0 | 0.0 |
| Comorbidity, % | | | | | | | | | |
| Chronic hypertension | 2.2 | 2.3 | 2.3 | 2.3 | 2.3 | 4.2 | 4.2 | 4.2 | 4.2 |
| Pregestational diabetes | 0.9 | 1.0 | 1.0 | 1.0 | 1.0 | 2.2 | 2.2 | 2.2 | 2.2 |
| Depression | 2.6 | 2.6 | 2.6 | 2.6 | 2.6 | 3.5 | 3.5 | 3.5 | 3.5 |
| The pregnant person’s source of insurance, % | | | | | | | | | |
| Main insurance holder | 50.2 | 50.2 | 50.2 | 50.2 | 50.2 | 50.4 | 50.4 | 50.4 | 50.4 |
| Spouse | 40.6 | 40.3 | 40.3 | 40.3 | 40.3 | 33.5 | 33.5 | 33.5 | 33.5 |
| Child/other | 9.2 | 9.5 | 9.5 | 9.5 | 9.5 | 16.1 | 16.1 | 16.1 | 16.1 |
| Number of distinct outpatient claims, % | | | | | | | | | |

| | | | | | | | | | |
|---|---|---|---|---|---|---|---|---|---|
| 0 | 24.5 | 25.3 | 25.2 | 25.2 | 25.2 | 12.5 | 12.5 | 12.5 | 12.5 |
| 1 | 9.4 | 9.8 | 9.8 | 9.8 | 9.8 | 15.2 | 15.2 | 15.2 | 15.2 |
| 2 | 10.0 | 10.1 | 10.1 | 10.1 | 10.1 | 12.1 | 12.1 | 12.1 | 12.1 |
| 3 | 9.2 | 9.1 | 9.1 | 9.1 | 9.1 | 10.1 | 10.1 | 10.1 | 10.1 |
| 4+ | 47.0 | 45.6 | 45.7 | 45.7 | 45.7 | 50.1 | 50.1 | 50.1 | 50.1 |
| Number of distinct inpatient claims, % | | | | | | | | | |
| 0 | 97.4 | 97.4 | 97.3 | 97.4 | 97.3 | 95.1 | 95.1 | 95.1 | 95.1 |
| 1 | 2.4 | 2.4 | 2.4 | 2.4 | 2.4 | 4.4 | 4.4 | 4.4 | 4.4 |
| 2 | 0.2 | 0.2 | 0.2 | 0.2 | 0.2 | 0.4 | 0.4 | 0.4 | 0.4 |
| 3 | 0.0 | 0.0 | 0.0 | 0.0 | 0.0 | 0.1 | 0.1 | 0.1 | 0.1 |
| 4+ | 0.0 | 0.0 | 0.0 | 0.0 | 0.0 | 0.0 | 0.0 | 0.0 | 0.0 |
| Number of distinct emergency claims, % | | | | | | | | | |
| 0 | 84.8 | 86.5 | 86.4 | 86.4 | 86.4 | 82.3 | 82.3 | 82.3 | 82.3 |
| 1 | 10.7 | 9.5 | 9.5 | 9.5 | 9.5 | 12.0 | 12.0 | 12.0 | 12.0 |
| 2 | 2.9 | 2.6 | 2.6 | 2.6 | 2.6 | 3.4 | 3.4 | 3.4 | 3.4 |
| 3 | 0.9 | 0.8 | 0.8 | 0.8 | 0.8 | 1.2 | 1.2 | 1.2 | 1.2 |
| 4+ | 0.7 | 0.7 | 0.7 | 0.7 | 0.7 | 1.1 | 1.1 | 1.1 | 1.1 |
| Number of distinct pregnancy claims during pregnancy, %[‡] | | | | | | | | | |
| 0 | 4.2 | 6.6 | 6.6 | 6.6 | 6.6 | 0.0 | 0.0 | 0.0 | 0.0 |
| 1 | 8.8 | 8.3 | 8.3 | 8.3 | 8.3 | 41.6 | 41.6 | 41.6 | 41.6 |
| 2 | 7.1 | 6.8 | 6.8 | 6.8 | 6.8 | 14.5 | 14.5 | 14.5 | 14.5 |
| 3 | 5.6 | 5.6 | 5.6 | 5.6 | 5.6 | 10.1 | 10.1 | 10.1 | 10.1 |
| 4+ | 74.3 | 72.7 | 72.8 | 72.8 | 72.8 | 33.8 | 33.8 | 33.8 | 33.8 |
| Continuous insurance enrollment, % | | | | | | | | | |
| 180 days before LMP through 9 weeks after LMP | 57.6 | 57.9 | 58.0 | 58.0 | 58.0 | 63.5 | 63.5 | 63.5 | 63.5 |
| 180 days before LMP through 30 days after end of pregnancy or LTFU | 55.1 | 55.6 | 55.6 | 55.6 | 55.6 | 41.3 | 41.3 | 41.3 | 41.4 |
| 90 days before LMP through 30 days after end of pregnancy or LTFU | 62.3 | 62.8 | 62.8 | 62.8 | 62.8 | 47.5 | 47.5 | 47.5 | 47.5 |

| | | | | | | | | | |
|---|---|---|---|---|---|---|---|---|---|
| LMP through 30 days after end of pregnancy or LTFU | 70.8 | 71.3 | 71.4 | 71.4 | 71.4 | 54.3 | 54.4 | 54.4 | 54.4 |

LTFU, lost to follow-up.

* Age was assessed at the LMP or the earliest month of enrollment when the age information was available.

† Use of teratogenic drugs, comorbidities, and outpatient/inpatient/emergency claims were assessed in 180 days before the LMP through 9 weeks after the LMP. Distinct number of claims was the number of unique dates for each type of claim.

‡ Number of pregnancy claims were assessed between the LMP and date of pregnancy end or loss to follow-up. Longer pregnancies have more opportunity to accumulate prenatal encounters.

**Table S36.** Distribution of pregnancy outcomes and gestational age at the pregnancy outcome or loss to follow-up across the retrospective and prospective pregnancy identification algorithms using the 7-day window to group pregnancy outcome codes

| | Retrospective Algorithm | Prospective algorithms – all outcomes | | | | Prospective algorithms – excluding LTFU pregnancies | | | |
|---|---|---|---|---|---|---|---|---|---|
| | | 1 | 2 | 3 | 4 | 1 | 2 | 3 | 4 |
| Total number of pregnancies, n | 8,762,855 | 12,065,594 | 12,067,720 | 12,068,318 | 12,068,206 | 9,084,499 | 9,085,984 | 9,086,402 | 9,086,234 |
| Pregnancy outcome, % | | | | | | | | | |
| Live birth | 79.0 | 51.9 | 51.4 | 51.4 | 51.4 | 77.5 | 77.4 | 77.4 | 77.4 |
| Mixed live and stillbirth | 0.07 | 0.03 | 0.02 | 0.02 | 0.02 | 0.03 | 0.03 | 0.03 | 0.03 |
| Stillbirth | 0.3 | 0.5 | 0.4 | 0.3 | 0.3 | 0.6 | 0.5 | 0.4 | 0.4 |
| Unspecified abortion | 0.3 | 0.9 | 1.3 | 1.3 | 0.9 | 1.2 | 1.7 | 1.7 | 1.1 |
| Spontaneous abortion | 13.5 | 11.4 | 11.1 | 11.2 | 11.5 | 15.1 | 14.7 | 14.8 | 15.3 |
| Induced abortion | 4.7 | 3.0 | 3.0 | 3.0 | 3.0 | 4.0 | 4.0 | 4.0 | 4.0 |
| Ectopic or molar pregnancy | 2.2 | 1.1 | 1.2 | 1.2 | 1.3 | 1.5 | 1.6 | 1.6 | 1.7 |
| Uncategorized delivery | 0.0 | 6.5 | 6.9 | 6.8 | 6.8 | 0.0 | 0.0 | 0.0 | 0.0 |
| Lost to follow-up | 0.0 | 24.7 | 24.7 | 24.7 | 24.7 | 0.0 | 0.0 | 0.0 | 0.0 |
| Gestational age (weeks), % [†] | | | | | | | | | |
| ≤8 | 3.4 | 1.5 | 1.6 | 1.6 | 1.6 | 1.7 | 1.8 | 1.8 | 1.8 |
| 9-12 | 16.9 | 27.5 | 27.6 | 27.6 | 27.6 | 19.3 | 19.4 | 19.5 | 19.4 |
| 13-20 | 0.4 | 3.8 | 3.9 | 3.9 | 3.9 | 0.8 | 0.9 | 0.9 | 0.9 |
| 21-27 | 0.3 | 4.4 | 4.4 | 4.4 | 4.4 | 0.5 | 0.5 | 0.5 | 0.5 |
| 28-31 | 0.5 | 2.5 | 2.3 | 2.3 | 2.3 | 0.9 | 0.7 | 0.7 | 0.7 |
| 32-37 | 8.0 | 7.9 | 7.9 | 7.9 | 7.9 | 7.9 | 7.8 | 7.8 | 7.8 |
| 38-41 | 70.3 | 50.8 | 50.9 | 50.8 | 50.8 | 67.2 | 67.2 | 67.2 | 67.2 |
| ≥ 42 | 0.3 | 1.5 | 1.5 | 1.5 | 1.5 | 1.8 | 1.7 | 1.7 | 1.7 |

LTFU, lost to follow-up. The analysis grouped uncategorized deliveries among live births and excluded pregnancies ending in LTFU to facilitate comparison between the retrospective and prospective algorithms.

† Gestational age at pregnancy outcome or the date of lost to follow-up for unknown outcomes.

**Table S37.** Distribution of gestational age at the pregnancy outcome or lost to follow-up date, stratified by pregnancy outcome, across algorithms using the 7-day window to group pregnancy outcome codes

| | Retrospective Algorithm | Prospective algorithm | | | |
|---|---|---|---|---|---|
| | | 1 | 2 | 3 | 4 |
| Gestational age (weeks) by pregnancy outcome, % | | | | | |
| Live birth | | | | | |
| ≤8 | 0.0 | 0.0 | 0.0 | 0.0 | 0.0 |
| 9-12 | 0.0 | 0.0 | 0.0 | 0.0 | 0.0 |
| 13-20 | 0.0 | 0.0 | 0.0 | 0.0 | 0.0 |
| 21-27 | 0.3 | 0.5 | 0.4 | 0.4 | 0.4 |
| 28-31 | 0.4 | 0.6 | 0.5 | 0.5 | 0.5 |
| 32-37 | 9.9 | 10.0 | 9.6 | 9.6 | 9.6 |
| 38-41 | 89.0 | 86.7 | 87.2 | 87.2 | 87.2 |
| ≥ 42 | 0.4 | 2.2 | 2.2 | 2.2 | 2.2 |
| Mixed live and stillbirth | | | | | |
| ≤8 | 0.0 | 0.0 | 0.0 | 0.0 | 0.0 |
| 9-12 | 0.0 | 0.0 | 0.0 | 0.0 | 0.0 |
| 13-20 | 0.3 | 0.6 | 0.4 | 0.4 | 0.4 |
| 21-27 | 3.3 | 3.7 | 2.1 | 2.1 | 2.1 |
| 28-31 | 1.8 | 1.9 | 0.7 | 0.7 | 0.7 |
| 32-37 | 85.6 | 20.5 | 13.6 | 13.6 | 13.6 |
| 38-41 | 8.8 | 73.0 | 83.0 | 82.9 | 82.9 |
| ≥ 42 | 0.2 | 0.3 | 0.2 | 0.2 | 0.2 |
| Stillbirth | | | | | |
| ≤8 | 0.0 | 0.0 | 0.0 | 0.0 | 0.0 |
| 9-12 | 0.0 | 0.0 | 0.0 | 0.0 | 0.0 |
| 13-20 | 2.9 | 2.3 | 2.7 | 2.9 | 2.9 |
| 21-27 | 11.0 | 9.0 | 11.3 | 12.0 | 12.0 |
| 28-31 | 62.5 | 68.6 | 59.4 | 56.8 | 56.9 |
| 32-37 | 20.2 | 11.0 | 14.7 | 15.6 | 15.6 |
| 38-41 | 3.3 | 1.8 | 2.4 | 2.6 | 2.6 |
| ≥ 42 | 0.1 | 7.3 | 9.5 | 10.1 | 10.1 |
| Unspecified abortion | | | | | |
| ≤8 | 4.0 | 0.2 | 0.5 | 0.5 | 0.2 |
| 9-12 | 93.0 | 99.5 | 94.9 | 94.9 | 99.5 |
| 13-20 | 2.6 | 0.1 | 4.2 | 4.2 | 0.1 |
| 21-27 | 0.3 | 0.0 | 0.3 | 0.3 | 0.0 |
| 28-31 | 0.0 | 0.0 | 0.0 | 0.0 | 0.0 |
| 32-37 | 0.0 | 0.1 | 0.0 | 0.0 | 0.1 |
| 38-41 | 0.0 | 0.0 | 0.0 | 0.0 | 0.1 |
| ≥ 42 | 0.0 | 0.0 | 0.0 | 0.0 | 0.0 |
| Spontaneous abortion | | | | | |
| ≤8 | 7.6 | 1.5 | 1.5 | 1.5 | 1.5 |
| 9-12 | 90.3 | 94.0 | 93.7 | 93.7 | 93.5 |
| 13-20 | 2.0 | 4.5 | 4.8 | 4.8 | 5.1 |
| 21-27 | 0.0 | 0.0 | 0.0 | 0.0 | 0.0 |
| 28-31 | 0.0 | 0.0 | 0.0 | 0.0 | 0.0 |
| 32-37 | 0.0 | 0.0 | 0.0 | 0.0 | 0.0 |

| | | | | | |
|---|---|---|---|---|---|
| 38-41 | 0.0 | 0.0 | 0.0 | 0.0 | 0.0 |
| ≥ 42 | 0.0 | 0.0 | 0.0 | 0.0 | 0.0 |
| Induced abortion | | | | | |
| ≤8 | 3.3 | 0.5 | 0.5 | 0.5 | 0.5 |
| 9-12 | 94.4 | 97.8 | 97.8 | 97.8 | 97.8 |
| 13-20 | 1.8 | 1.3 | 1.3 | 1.3 | 1.3 |
| 21-27 | 0.5 | 0.3 | 0.4 | 0.4 | 0.4 |
| 28-31 | 0.0 | 0.0 | 0.0 | 0.0 | 0.0 |
| 32-37 | 0.0 | 0.0 | 0.0 | 0.0 | 0.0 |
| 38-41 | 0.0 | 0.0 | 0.0 | 0.0 | 0.0 |
| ≥ 42 | 0.0 | 0.0 | 0.0 | 0.0 | 0.0 |
| Uncategorized delivery | | | | | |
| ≤8 | 100.0 | 95.8 | 95.5 | 95.5 | 95.1 |
| 9-12 | 0.0 | 3.6 | 3.9 | 3.8 | 4.3 |
| 13-20 | 0.0 | 0.4 | 0.4 | 0.5 | 0.5 |
| 21-27 | 0.0 | 0.1 | 0.1 | 0.1 | 0.1 |
| 28-31 | 0.0 | 0.0 | 0.0 | 0.0 | 0.0 |
| 32-37 | 0.0 | 0.0 | 0.0 | 0.0 | 0.0 |
| 38-41 | 0.0 | 0.0 | 0.0 | 0.0 | 0.0 |
| ≥ 42 | 0.0 | 0.0 | 0.0 | 0.0 | 0.0 |
| Ectopic or molar pregnancy | | | | | |
| ≤8 | - | 0.0 | 0.0 | 0.0 | 0.0 |
| 9-12 | - | 0.0 | 0.0 | 0.0 | 0.0 |
| 13-20 | - | 0.1 | 0.1 | 0.1 | 0.1 |
| 21-27 | - | 0.9 | 1.2 | 1.2 | 1.2 |
| 28-31 | - | 0.8 | 0.9 | 0.9 | 0.9 |
| 32-37 | - | 10.1 | 12.2 | 12.2 | 12.2 |
| 38-41 | - | 85.9 | 83.4 | 83.4 | 83.4 |
| ≥ 42 | - | 2.3 | 2.2 | 2.2 | 2.2 |
| Lost to follow-up | | | | | |
| ≤8 | - | 0.9 | 0.9 | 0.9 | 0.9 |
| 9-12 | - | 52.4 | 52.4 | 52.4 | 52.4 |
| 13-20 | - | 13.2 | 13.2 | 13.2 | 13.2 |
| 21-27 | - | 16.3 | 16.3 | 16.3 | 16.3 |
| 28-31 | - | 7.3 | 7.3 | 7.3 | 7.3 |
| 32-37 | - | 8.1 | 8.1 | 8.1 | 8.1 |
| 38-41 | - | 0.9 | 0.9 | 0.9 | 0.9 |
| ≥ 42 | - | 0.9 | 0.9 | 0.9 | 0.9 |

Gestational age at pregnancy outcome or the date of loss to follow-up.

**Table S38.** Agreement of pregnancy outcomes identified by overlapping pregnancies across algorithms using the 7-day window to group pregnancy outcome codes

| | | | Retrospective Algorithm | | | | | | |
|---|---|---|---|---|---|---|---|---|---|
| | | | LB | SB | MLS | SAB | IAB | UAB | EM |
| Prospective Algorithms | Algorithm 1 | Live birth (LB) | 90.2 | 21.9 | 66.2 | 0.3 | 0.2 | 1.1 | 0.2 |
| | | Stillbirth (SB) | 0.0 | 77.3 | 3.2 | 1.8 | 0.6 | 4.9 | 0.3 |
| | | Mixed live and stillbirth (MLS) | 0.0 | 0.1 | 18.0 | 0.0 | 0.0 | 0.0 | 0.0 |
| | | Spontaneous abortion (SAB) | 0.0 | 0.1 | 0.0 | 95.5 | 11.2 | 77.2 | 33.3 |
| | | Induced abortion (IAB) | 0.0 | 0.0 | 0.0 | 0.1 | 82.4 | 1.2 | 1.6 |
| | | Unspecified abortion (UAB) | 0.0 | 0.0 | 0.0 | 0.4 | 4.3 | 3.3 | 0.8 |
| | | Ectopic or molar pregnancy (EM) | 0.0 | 0.0 | 0.0 | 0.0 | 0.0 | 8.6 | 62.6 |
| | | Uncategorized delivery (UDL) | 9.1 | 0.3 | 12.0 | 1.6 | 1.2 | 2.8 | 0.9 |
| | | Lost to follow-up (LTFU) | 0.7 | 0.4 | 0.5 | 0.3 | 0.2 | 0.9 | 0.5 |
| | Algorithm 2 | Live birth (LB) | 89.5 | 0.2 | 42.1 | 0.2 | 0.1 | 0.6 | 0.1 |
| | | Stillbirth (SB) | 0.0 | 77.1 | 3.4 | 0.8 | 0.2 | 3.0 | 0.2 |
| | | Mixed live and stillbirth (MLS) | 0.0 | 0.0 | 10.2 | 0.0 | 0.0 | 0.0 | 0.0 |
| | | Spontaneous abortion (SAB) | 0.0 | 0.1 | 0.0 | 95.5 | 5.0 | 61.6 | 27.7 |
| | | Induced abortion (IAB) | 0.0 | 0.1 | 0.0 | 0.1 | 83.3 | 1.3 | 1.5 |
| | | Unspecified abortion (UAB) | 0.0 | 0.0 | 0.0 | 1.7 | 10.5 | 19.9 | 1.5 |
| | | Ectopic or molar pregnancy (EM) | 0.0 | 0.0 | 0.0 | 0.1 | 0.0 | 10.2 | 67.9 |
| | | Uncategorized delivery (UDL) | 9.8 | 22.1 | 43.7 | 1.3 | 0.6 | 2.5 | 0.7 |
| | | Lost to follow-up (LTFU) | 0.7 | 0.4 | 0.5 | 0.3 | 0.2 | 0.9 | 0.5 |
| | Algorithm 3 | Live birth (LB) | 89.5 | 0.1 | 42.2 | 0.2 | 0.1 | 0.5 | 0.1 |
| | | Stillbirth (SB) | 0.0 | 77.1 | 3.4 | 0.6 | 0.2 | 2.8 | 0.2 |
| | | Mixed live and stillbirth (MLS) | 0.0 | 0.0 | 10.3 | 0.0 | 0.0 | 0.0 | 0.0 |
| | | Spontaneous abortion (SAB) | 0.0 | 0.2 | 0.0 | 95.9 | 5.1 | 62.3 | 27.8 |
| | | Induced abortion (IAB) | 0.0 | 0.1 | 0.0 | 0.1 | 83.3 | 1.3 | 1.5 |
| | | Unspecified abortion (UAB) | 0.0 | 0.0 | 0.0 | 1.7 | 10.5 | 19.8 | 1.5 |
| | | Ectopic or molar pregnancy (EM) | 0.0 | 0.0 | 0.0 | 0.1 | 0.0 | 10.2 | 67.8 |
| | | Uncategorized delivery (UDL) | 9.8 | 22.0 | 43.6 | 1.1 | 0.6 | 2.2 | 0.6 |
| | | Lost to follow-up (LTFU) | 0.7 | 0.4 | 0.5 | 0.3 | 0.2 | 0.9 | 0.5 |
| | Algorithm 4 | Live birth (LB) | 89.5 | 0.1 | 42.2 | 0.2 | 0.1 | 0.5 | 0.1 |
| | | Stillbirth (SB) | 0.0 | 77.1 | 3.4 | 0.6 | 0.2 | 2.8 | 0.2 |
| | | Mixed live and stillbirth (MLS) | 0.0 | 0.0 | 10.3 | 0.0 | 0.0 | 0.0 | 0.0 |
| | | Spontaneous abortion (SAB) | 0.0 | 0.2 | 0.0 | 97.3 | 11.7 | 80.1 | 26.1 |
| | | Induced abortion (IAB) | 0.0 | 0.1 | 0.0 | 0.1 | 83.0 | 1.2 | 1.4 |
| | | Unspecified abortion (UAB) | 0.0 | 0.0 | 0.0 | 0.3 | 4.2 | 1.5 | 0.5 |
| | | Ectopic or molar pregnancy (EM) | 0.0 | 0.0 | 0.0 | 0.1 | 0.0 | 10.8 | 70.6 |
| | | Uncategorized delivery (UDL) | 9.8 | 22.0 | 43.6 | 1.1 | 0.6 | 2.2 | 0.6 |
| | | Lost to follow-up (LTFU) | 0.7 | 0.4 | 0.5 | 0.3 | 0.2 | 0.9 | 0.5 |

Pregnancies from retrospective and one of the prospective algorithms that overlapped by at least one day and matched one-to-one were included in the table. The retrospective algorithm was treated as the reference. For each outcome category in the reference algorithm, agreement was calculated as the number of pregnancies with the same outcome from the prospective algorithm divided by the total number in the reference category. Agreement was reported as a percentage. Unknown deliveries were grouped with live births in the retrospective algorithm.
